# Machine learning does not outperform logistic regression in predicting relapse of depression in individual participant data: a comparative prognostic modelling study

**DOI:** 10.64898/2026.12.22.26371239

**Authors:** Kamal Jarrar, Lewis W Paton, Lucinda Archer, Richard D Riley, Kym IE Snell, Emma Mumford, Dean McMillan, Carolyn A Chew-Graham, Simon Gilbody, Joshua EJ Buckman, Shehzad Ali, Jaime Delgadillo, David A Richards, Chris Salisbury, Andrew S Moriarty

## Abstract

**Background:** Relapse of depression is common. We lack the ability to reliably estimate an individual’s relapse risk, which would enable targeted and potentially more effective relapse prevention. Previous efforts to develop regression-based relapse prediction models have been limited by methodological weaknesses and/or suboptimal predictive performance. Machine learning potentially offers an alternative modelling framework, although its added value over regression-based approaches is uncertain.

**Objective:** To test whether machine learning models improve the prediction of depression relapse compared to a previous model developed using penalised multivariable logistic regression in the same data.

**Methods:** Individual participant data from seven primary care studies were combined (n=1244 people with remitted depression, of whom 261 (21%) relapsed). Candidate predictors were depression severity, residual depressive symptoms, comorbid anxiety, previous depression episodes. Age and employment were added in secondary analyses. XGBoost, CatBoost, Support Vector Machines and Multilayer Perceptron models were trained to predict relapse; internal (k-fold) cross-validation was used to train and evaluate the different models, with performance assessed using discrimination (AUROC), calibration, and classification metrics (sensitivity, specificity, PPV, and NPV).

**Results:** The previous model we developed, using logistic regression, had C--statistic 0.60 (0.55–0.65) and calibration slope 0.81 (0.31–1.31). In the current study, model performance across all algorithms was low, with mean AUROCs ranging from 0.501 to 0.609 across analyses; random-effects pooling of the primary internal (k-fold) cross-validation results similarly showed modest discrimination (pooled AUROC 0.492–0.568). Calibration varied substantially across models and held-out studies, with CatBoost demonstrating comparatively better average calibration in the primary analysis (calibration intercept −0.548, 95% CI −1.026 to −0.026; calibration slope 0.74, 95% CI 0.291–1.250). The most important predictors were baseline depression severity, residual depressive symptoms, and comorbid anxiety.

**Conclusions:** Machine learning models did not outperform a previous prognostic model built on the same data, which used multilevel logistic regression to predict relapse. Relapse prediction using these data and predictors is unlikely to reach the performance levels needed to be clinically useful.

**Clinical implications:** Relapse prediction remains challenging; self-symptom monitoring or relapse prevention targeted at people with key risk factors (e.g., previous recurrences, residual symptoms) may offer greater clinical value.

## Introduction

Depression is the leading cause of disability worldwide, affecting around 280 million people globally (World Health Organization, 2019). Although many people who have experienced depression reach remission after treatment, relapse (the return of depressive symptoms to a clinically significant level after a period of improvement) is common (Bockting et al., 2015). Some studies suggest that relapse rates after treatment can be substantial, with follow-up studies reporting rates ranging from 6.9% to 83% (Beshai et al., 2011), while meta-analytic findings report an average relapse rate of around 29% within the first year (Vittengl et al., 2007).

Relapse has serious personal and economic consequences (Gauthier et al., 2019). It increases symptom burden, lowers quality of life, adds to disability and increases healthcare use (Dionisie et al., 2023). In the United States, patients experiencing relapse or recurrence incurred approximately $7,000 additional healthcare costs per person per year, primarily driven by increased inpatient care and higher emergency service utilization (Gauthier et al., 2019). Most people with depression are treated in primary care, making this an important setting for the provision of relapse prevention and early intervention (Cuijpers et al., 2019). Targeted relapse prevention may allow more effective use of healthcare resources; however, current clinical tools and symptom monitoring methods do not accurately identify which patients are at high risk of relapse (Moriarty et al., 2024).

Relapse prediction likely remains challenging because it is influenced by complex biological, psychological, and social factors (Duffy et al., 2024). For example, dysregulation of the hypothalamic-pituitary-adrenal (HPA) axis, previous episodes of depression, residual depressive symptoms, childhood maltreatment and sleep disturbances have been shown to increase relapse risk (Buckman et al., 2018; Yasin et al., 2023). In addition, there is some evidence that social vulnerabilities, such as a lack of supportive relationships, may further compound relapse risk (Moriarty et al., 2024).

Most relapse prediction models have used regression-based approaches such as logistic regression or Cox proportional hazards models. These models were largely developed in studies constrained by methodological limitations (e.g., inadequate sample size) and demonstrated poor predictive performance and limited generalizability (Moriarty et al., 2022). Many models had limited external validation, and several studies used inadequate or poorly reported methods for handling missing data (Moriarty et al., 2022).

In a previous study, we aimed to address the methodological limitations identified in previous model development studies (Moriarty et al., 2024). We developed a prognostic model for relapse of depression in primary care at 6-8 months after remission using multivariable logistic regression, following a methodology which was aligned with best practice guidance and theory-driven predictor selection, on combined individual participant data (IPD) drawn from primary care studies - the PREDICTR dataset. This study achieved suboptimal discrimination (area under the receiver operator curve (AUROC) of 0.60, with a 95% CI 0.55-0.65) and calibration (calibration slope of 0.81, 95% CI 0.31–1.31) (Moriarty et al., 2024).

The emergence of machine learning in health research has introduced new possibilities for relapse prediction, due to its potential ability to better capture complex, non-linear interactions between multiple risk factors (Shatte et al., 2019). For example, a study used Inductive Logic Programming to identify relapse patterns in bipolar disorder with over 90% sensitivity in a small dataset, suggesting promise in symbolic machine learning approaches (Salvini et al., 2015). In another study, Lorimer et al. (2021) developed relapse prediction algorithms using XGBoost and information collected at several stages in depressed patients’ treatment pathway (from initial assessment to treatment termination) in a sample of n = 317 patients who completed psychological treatment, achieving adequate performance (AUC range = 0.72–0.84) using internal (k-fold) cross-validation (Lorimer et al., 2021). Another study found that while logistic regression and machine learning approaches (including Random Forests and Reinforcement Learning Trees) were used to explore predictors of perinatal recurrence in bipolar disorder, the primary finding was that previous perinatal history was the strongest predictor, and adding other variables only modestly improved prediction, rather than demonstrating clear superiority of one modelling approach over another (Di Florio et al., 2018). This raises questions about when machine learning models add value in clinical prediction, where systematic reviews have shown that they often fail to outperform conventional regression models when evaluated appropriately (Christodoulou et al., 2019; Dhiman et al., 2022).

Recent studies have applied deep learning models and advanced imputation techniques, both of which are becoming increasingly important when working with complex and incomplete healthcare datasets (Kour & Gupta, 2022; Liu et al., 2023; Miotto et al., 2018). Deep learning approaches based on Long Short-Term Memory (LSTM) networks are well suited to modelling temporal patterns in longitudinal data without extensive manual feature engineering (Hochreiter & Schmidhuber, 1997). Vairavan et al. (2023) developed a personalized N-of-1 LSTM encoder–decoder anomaly detection framework using multivariate actigraphy features combined with targeted self-reported symptom assessments (VQIDS-SR5 and GAD-7). The combined passive–active framework achieved balanced accuracy of approximately 71–74% and identified relapse risk about 2–3 weeks before clinical onset, highlighting the potential of personalized deep learning models for early relapse detection (Vairavan et al., 2023).

Simultaneously, machine learning–based imputation approaches such as Generative Adversarial Imputation Networks (GAIN) have emerged to address limitations of conventional missing-data techniques (Yoon et al., 2018). GAIN leverages an adversarial deep learning framework to learn the underlying data distribution and generate realistic imputations and has been shown to outperform several traditional imputation methods on benchmark datasets in terms of error metrics such as Root Mean Squared Error (Dong et al., 2021; Yoon et al., 2018). However, most evaluations have been conducted under simulated missingness settings or on large datasets, and broader literature highlights the need for further validation of machine learning approaches in real-world clinical contexts (Yasin et al., 2023).

Despite growing interest in the role of machine learning in clinical prediction, even where high predictive performance is achieved, translation into practice is often limited by the lack of transparency and reproducibility of the methods. The TRIPOD+AI guidance highlights recurring shortcomings in how machine learning ML-based prediction models are reported, including incomplete descriptions of datasets and participant flow, feature engineering and preprocessing, missing-data strategies, hyperparameter tuning and model selection, internal/external validation, and presentation of predictive performance beyond AUROC (particularly calibration) (Collins et al., 2015, 2024). Such omissions hinder independent replication, appraisal of bias, and responsible clinical implementation (Collins et al., 2015).

This study is a reanalysis of the PREDICTR dataset using a machine learning framework. We compared a variety of analytical configurations, to evaluate whether it is possible to generate accurate and clinically useful predictions of depression relapse in primary care.

## Methods

An *a priori* protocol, detailing study objectives and analytic workflow, is available on the Open Science Framework (OSF) at [https://osf.io/qhxu6/]. All data management and analyses were performed using Python 3.13 in Google Colab (Python Software Foundation, 2024). We follow the TRIPOD+AI reporting guidelines (Collins et al., 2024).

### Data

Data were available from the PREDICTR dataset (Moriarty et al., 2024). These data, the data collection procedures, and the data harmonising procedures, have been described in detail in our previous work (Moriarty et al., 2024). Briefly, the PREDICTR dataset contains data from seven UK-based studies: six randomised controlled trials and one observational cohort. All studies were carried out in a primary care setting.

Depressive symptoms were measured at three time-points using the Patient Health Questionnaire (PHQ-9). Only those individuals with case-level depression at baseline (PHQ-9 score of 10 or more (Moriarty et al., 2024)) and in remission at 4 months follow-up were included in this study. Remission is defined as (i) a post-treatment PHQ-9 score below the established cut-off of 10 (consistent with clinical recovery (Kroenke et al., 2001)) and (ii) an improvement of ≥5 points on the PHQ-9 since baseline (which aligns with an established reliable change index to identify those with ‘reliable improvement’) (Kroenke et al., 2001; Moriarty et al., 2022, 2024). Data were thus available for n=1,244 individuals.

### Outcome

Our outcome variable was relapse of depression at 6–8 months, defined as a PHQ-9 score ≥10 and an increase of five or more points from the remission score (Moriarty et al., 2022, 2024).

### Predictors

We used the same set of candidate predictors as described in Moriarty et al. (2024). Our primary analysis therefore consisted of five variables selected a priori, available at baseline:

- *Residual depressive symptoms* – PHQ-9 score at remission, continuous variable
- *Previous episodes of depression* – no previous episodes vs. at least one, binary variable
- *Comorbid anxiety* – harmonised anxiety severity (z-score), continuous variable
- *Baseline depression symptoms* – PHQ-9 score at baseline, continuous variable
- *RCT intervention* – no intervention/usual care vs. active intervention, binary variable

Additionally, we explored two further exploratory variables in secondary analyses: employment status (unemployed vs. employed or not seeking work) and age. This latter variable was recorded as either a continuous variable or grouped into bands depending on the study. Midpoint imputation - replacing the grouped data with the midpoint of each range - was applied to convert categorical age data into a continuous value for secondary analysis. Employment status was not collected in one of the seven studies in the PREDICTR dataset (Study 2: CASPER Plus), resulting in 100% missingness for this predictor. This represents systematic, study-level missingness due to differences in data collection protocols rather than participant non-response. Employment was included in the secondary analyses as a socioeconomic predictor, and missing values were handled using imputation methods within the modelling pipelines. Because CASPER Plus recruited adults aged 65 years and older and contained no employment data, a sensitivity analysis excluding Study 2 was conducted to assess whether findings were robust and not driven by imputed values, and to evaluate the stability of model performance across studies.

PHQ-9 scores were standardised to zero mean and unit variance, to ensure predictor comparability and mitigate bias toward variables with larger numeric scales. Outliers in continuous variables were identified using the interquartile range (IQR) method and capped at the 1st and 99th percentiles to limit their effect while preserving sample size (Dash et al., 2023; Vinutha et al., 2018).

### Sample Size

As this study was a secondary analysis of an existing individual participant data (IPD) dataset, the available sample size was fixed. To assess whether the available data were sufficient for prediction model development, the minimum recommended sample size was estimated *a priori* using the pmsampsize package in R for binary outcome prediction models (Riley et al., 2019, 2020). The calculation focused on the primary analysis, which was the main focus of this study and included five predictors. It assumed an outcome prevalence of 50% (Kessler et al., 1994), a conservative adjusted R² of 0.10, and a shrinkage factor of 0.9.

The *a priori* calculations indicated that a minimum of 425 participants and 212 relapse events were required for the primary analysis. As shown in Table 1, all seven training folds exceeded the minimum participant requirement, while the relapse-event requirement was met in all but one fold (Fold 7), which contained 154 relapse events.

**Table 1.** Comparison of required and actual sample sizes for prediction model development across seven folds.

| Analysis type | Fold held out | Predictors | Required N | Required Events | Actual Training N | Actual Training Events |
|---|---|---|---|---|---|---|
| Primary Analysis | 1 – CADET | 5 | 425 | 212 | 1,086 | 229 |
| Primary Analysis | 2 – CASPER Plus | 5 | 425 | 212 | 1,143 | 233 |
| Primary Analysis | 3 – COBRA | 5 | 425 | 212 | 1,075 | 242 |
| Primary Analysis | 4 – Healthlines Depression | 5 | 425 | 212 | 1,134 | 237 |
| Primary Analysis | 5 – REEACT | 5 | 425 | 212 | 1,023 | 227 |
| Primary Analysis | 6 – REEACT-2 | 5 | 425 | 212 | 1,085 | 244 |
| Primary Analysis | 7 – WYLOW | 5 | 425 | 212 | 918 | 154 |

**Notes:** Required sample sizes were calculated using the pmsampsize framework for binary outcome prediction models. Actual training sample sizes and relapse-event counts are presented separately for each of the seven study-held-out folds, before any synthetic oversampling. The smallest training sample comprised 918 participants and 154 relapse events (Fold 7)..

### Existing Prognostic Model

The primary objective of this study was to evaluate whether machine learning methods improve prediction of depression relapse compared with our previously developed prognostic model using the same PREDICTR dataset and predictors (Moriarty et al., 2024). The existing model was developed using multilevel, multivariable logistic regression with individual participant data from the same seven UK primary care studies (n=1,244). Missing data were handled using multiple imputation with chained equations, and model development accounted for clustering between studies using multilevel modelling. Internal validation was undertaken using bootstrap resampling with uniform shrinkage to adjust for optimism, while model performance across studies was assessed using internal (k-fold) cross-validation, with folds defined at the study level. Predictive performance was evaluated using measures of discrimination and calibration, including the C-statistic (AUROC), calibration slope, calibration-in-the-large, and calibration plots. The final regression model demonstrated modest predictive performance, with an optimism-adjusted C-statistic of approximately 0.60 (95%CI: 0.55–0.65) and evidence of heterogeneous calibration across studies, indicating that the routinely available predictors were insufficient for accurate individualised relapse prediction in primary care.

### Analytic methods

We evaluated the performance of four machine learning algorithms for predicting relapse:

- XGBoost – a boosted ensemble of decision trees, selected due to often strong performance on tabular clinical data. XGBoost can capture non-linear effects and interactions, and uses regularisation to reduce overfitting (Zhou et al., 2025).
- CatBoost – another boosted ensemble of decision trees, but with native handling of categorical features which often increases predictive performance (Hancock & Khoshgoftaar, 2020).
- Support Vector Machine (SVM) – was selected due to the ability to learn flexible (including non-linear) decision boundaries (Ghosh et al., 2019).
- Multilayer Perceptron (MLP) – was selected as a neural-network approach suitable for cross-sectional tabular data, offering a flexible non-linear modelling framework that can learn interactions not explicitly specified in traditional regression models (Ostovar et al., 2025); although a Bi-LSTM was proposed in the protocol, this was revised to an MLP because the available predictors were primarily non-sequential clinical and demographic variables.

### Primary analysis

Our primary analysis evaluated the performance of each of the above machine learning models. To account for clustering in the data, we used seven-fold internal (k-fold) cross-validation, with folds defined at the study level, for model training and evaluation. That is, for each machine learning algorithm, data from six studies in the PREDICTR dataset were used for model development and hyperparameter tuning, and model performance was evaluated in the seventh, held-out test study. This process was repeated until each of the seven studies had served once as the test study.

Model performance across the seven held-out test studies was summarised in two ways. First, the arithmetic mean of each performance metric was calculated across the seven internal (k-fold) cross-validation folds to provide a descriptive summary of performance. Second, study-specific performance estimates were combined using random-effects meta-analysis to provide pooled estimates while allowing model performance to vary between studies. Between-study variance (τ²) was estimated using a restricted maximum likelihood (REML)-style approach, and heterogeneity was assessed using Cochran’s Q and I². Metrics bounded between 0 and 1 were pooled on the logit scale and subsequently back-transformed, whereas calibration-in-the-large (CITL) and calibration slope were analysed on their original scales. Within each held-out study, bootstrap resampling was used to estimate uncertainty around each performance metric, with the bootstrap standard deviation used as the within-study standard error for the meta-analysis. Hyperparameter tuning was performed using a grid search. The optimal hyperparameters were selected based on AUROC. No adjustment was made for class imbalance.

Our primary evaluation metric was the area under the receiver operating characteristic curve (AUROC), which measures discrimination. We also calculated sensitivity, specificity, positive predictive value (PPV), and negative predictive value (NPV) as secondary metrics to aid clinical interpretability (Saito & Rehmsmeier, 2015).

We assessed probability calibration in our primary analysis using the Brier score, calibration-in-the-large (CITL), calibration slope, and calibration plots and curves in each held-out test study. We used the default classification probability threshold of 0.5 to determine caseness.

### Secondary analyses

We also undertook a series of secondary analyses:

1. **Baseline comparator imputation:** We reran the primary analysis using SimpleImputer, with continuous variables imputed using the mean and categorical variables using the mode.
2. **Class-imbalance adjustment:** Synthetic Minority Oversampling Technique (SMOTE) was used to balance each training set by generating synthetic observations, ensuring equal numbers of relapse and non-relapse cases (Chawla et al., 2002). Test sets retained the natural distribution.
3. **Threshold optimisation:** We optimised the classification threshold using Youden’s Index (J = sensitivity + specificity − 1). Within each internal (k-fold) cross-validation fold, the optimal threshold was selected using the training data and applied to the corresponding held-out test study (Youden, 1950). This analysis explored the trade-off between sensitivity and specificity rather than establishing a clinically relevant classification threshold.
4. **Baseline comparator + threshold optimisation:** We combined SimpleImputer with threshold optimisation using Youden’s Index.
5. **Baseline comparator + SMOTE:** We combined SimpleImputer with SMOTE to assess the effect of class-imbalance adjustment under the baseline imputation approach.
6. **Extended predictor set:** We reran the models with age and employment status added to the five primary predictors. SelectKBest based on mutual information was used for variable selection, with *k* treated as a tuning parameter comparing the top five with all seven predictors and selected using three-fold cross-validation based on AUROC (Orozco Morales et al., 2025).
7. **Extended predictors + threshold optimisation:** We combined the seven-predictor specification and SelectKBest with threshold optimisation using Youden’s Index.
8. **Extended predictors + SMOTE:** We combined the seven-predictor specification and SelectKBest with SMOTE to address class imbalance.
9. **GAIN imputation + extended predictors + SMOTE:** We evaluated GAIN imputation with the seven-predictor specification, SelectKBest, and SMOTE using a stratified 70/15/15 train–validation–test split.

#### Sensitivity analysis

We repeated the extended-predictor analysis with SMOTE and SelectKBest after excluding Study 2 (CASPER Plus), which recruited older adults (≥65 years) and had 100% missingness in employment. Internal (k-fold) cross-validation was repeated across the remaining six studies to assess whether findings were influenced by this clinically distinct study and its structural missingness.

### Missing data

Missing data were handled using chained equations implemented with IterativeImputer (scikit-learn), generating a single imputed dataset. Logistic regression was used to impute binary variables, and Bayesian ridge regression was used to impute continuous variables.

In addition, simple imputation was used as a baseline comparator: continuous variables were imputed using the mean and categorical variables using the mode, implemented via SimpleImputer from sklearn.impute.

As an exploratory analysis, generative adversarial imputation networks (GAIN) were explored. GAIN is a deep learning-based imputation method that has shown promising performance for complex missing-data patterns (Yoon et al., 2018). Unlike the other analyses, the GAIN analysis did not use internal (k-fold) cross-validation or a study-level held-out test set. Instead, data from all seven studies were pooled and randomly divided into stratified training (70%), validation (15%), and test (15%) sets. This approach was used because employment was completely missing in Study 2 (CASPER Plus), and the implemented GAIN pipeline could not accommodate this study-level structural missingness within the fold-wise internal (k-fold) cross-validation framework. Consequently, the GAIN results were treated as exploratory and are not directly comparable with the performance estimates obtained using internal (k-fold) cross-validation.

Only missing predictor values were imputed; the relapse outcome was not imputed. For the primary and other analyses using internal cross-validation, imputation was performed separately within each fold. Specifically, in each fold, the imputation model was fitted using only data from the six training studies and then applied to the held-out study, ensuring that no information from the held-out study was used to fit the imputation model. This procedure was repeated independently for each fold to prevent data leakage. In contrast, for the exploratory GAIN analysis, imputation was performed on the pooled dataset before participants were divided into training, validation, and test sets, potentially introducing information leakage.

An overview of the model configurations evaluated across the primary, secondary, and sensitivity analyses, including differences in imputation, predictor sets, class-imbalance adjustment, classification thresholds, calibration assessment, and internal (k-fold) cross-validation strategy, is provided in Table 2.

**Table 2.** Overview of primary and secondary machine-learning analyses.

| Analysis | Models | Imputation | Classification threshold | Model optimisation | Class-imbalance adjustment | Predictors | Calibration assessed | SelectKBest | Internal (k-fold) cross-validation folds | Mean/Meta-analysis |
|---|---|---|---|---|---|---|---|---|---|---|
| Primary analysis | MLP, SVM, CatBoost, XGBoost | IterativeImputer | Fixed 0.50 | AUROC | None | 5 | Yes | No | 7/7 | Both |
| Secondary 1: baseline comparator imputation | MLP, SVM, CatBoost, XGBoost | SimpleImputer | Fixed 0.50 | AUROC | None | 5 | No | No | 7/7 | Mean |
| Secondary 2: Class-imbalance adjustment | MLP, SVM, CatBoost, XGBoost | IterativeImputer | Fixed 0.50 | AUROC | SMOTE | 5 | Yes | No | 7/7 | Mean |
| Secondary 3: Threshold optimisation | MLP, SVM, CatBoost, XGBoost | IterativeImputer | Optimised using Youden’s Index | AUROC | None | 5 | Yes | No | 7/7 | Mean |
| Secondary 4: baseline comparator + threshold optimisation | MLP, SVM, CatBoost, XGBoost | SimpleImputer | Optimised using Youden’s Index | AUROC | None | 5 | No | No | 7/7 | Mean |
| Secondary 5: baseline comparator + SMOTE | MLP, SVM, CatBoost, XGBoost | SimpleImputer | Fixed 0.50 | AUROC | SMOTE | 5 | No | No | 7/7 | Mean |
| Secondary 6: Extended predictor set | MLP, SVM, CatBoost, XGBoost | IterativeImputer | Fixed 0.50 | AUROC | None | 7 | No | Yes | 7/7 | Mean |
| Secondary 7: Extended predictors + threshold optimisation | MLP, SVM, CatBoost, XGBoost | IterativeImputer | Optimised using Youden’s Index | AUROC | None | 7 | No | Yes | 7/7 | Mean |
| Secondary 8: Extended predictors + SMOTE | MLP, SVM, CatBoost, XGBoost | IterativeImputer | Fixed 0.50 | AUROC | SMOTE | 7 | No | Yes | 7/7 | Mean |
| Secondary 9: GAIN imputation + extended predictors + SMOTE | MLP, SVM, CatBoost, XGBoost | GAIN | Fixed 0.50 | AUROC | SMOTE | 7 | No | Yes | stratified 70/15/15 train–validation–test split | - |
| Sensitivity analysis: six-study analysis | MLP, SVM, CatBoost, XGBoost | IterativeImputer | Fixed 0.50 | AUROC | SMOTE | 7 | No | Yes | 6/7 | Mean |

**Note:** MLP, multilayer perceptron; SVM, support vector machine; AUROC, area under the receiver operating characteristic curve; SMOTE, Synthetic Minority Over-sampling Technique; GAIN, Generative Adversarial Imputation Network. The primary analysis used five predictors with IterativeImputer, a fixed classification threshold of 0.50, and no class-imbalance adjustment. Secondary analyses systematically evaluated alternative imputation (SimpleImputer and GAIN), SMOTE, threshold optimisation using Youden’s Index, and an extended seven-predictor set with SelectKBest feature selection. Analyses using internal (k-fold) cross-validation followed a leave-one-study-out approach across seven studies; the sensitivity analysis excluded one study and therefore used six internal (k-fold) cross-validation folds. Secondary Analysis 9 differed from the internal (k-fold) cross-validation framework and instead used a stratified 70/15/15 train–validation–test split. Model optimisation was based on AUROC throughout.

### Explainability, Transparency, Reproducibility, and Links

For the best-discriminating model in the SMOTE group and the best-discriminating model in the non-SMOTE group, identified by the highest AUROC score, were interpreted using SHapley Additive Explanations (SHAP), Local Interpretable Model-agnostic Explanations (LIME), or Integrated Gradients (IG) depending on the model architecture (Ponce-Bobadilla et al., 2024; Ribeiro et al., 2016; Sundararajan et al., 2017). In addition, a Docker container—an environment containing all necessary code components and dependencies—were created for each of these two models to ensure reproducibility (Boettiger, 2015). A detailed Model Cards (Mitchell et al., 2019) were also developed for each of these two models, summarising their purpose, inclusion criteria, evaluation metrics, fairness checks, and guidance for responsible use. These – alongside the code – are available via the GitHub repository.

#### Links

1. Study protocol (OSF): https://osf.io/qhxu6/
2. Full GitHub repository: https://github.com/pwd529/PREDICTR-Relapse-Prediction-ML
3. Model Cards: https://github.com/pwd529/PREDICTR-Relapse-Prediction-ML/tree/main/Model%20Cards
4. Docker image – best-performing SMOTE model: https://hub.docker.com/repository/docker/pwd529/predict-depression-relapse-mlp/general
5. Docker image – best-performing non-SMOTE model: https://hub.docker.com/repository/docker/pwd529/mlp-nosmote/general

#### Ethics

This work is a secondary analysis of anonymised data from ethically approved studies (Moriarty et al., 2024), and thus no additional ethical approval was required.

#### Patient and Public Involvement

A patient advisory group contributed to the selection of predictors, outcome definition, and target patient population during the development of the PREDICTR dataset (Moriarty et al., 2024). Public contributors were not involved in this additional analysis.

### Results

#### Previous prognostic model

The previous model we developed using logistic regression, which forms a comparison for this study, had suboptimal discrimination (C--statistic 0.60 (0.55–0.65)) and calibration (calibration slope 0.81 (0.31–1.31)) (Moriarty et al., 2024).

#### Descriptive Statistics

Sample characteristics are presented in Table 3, including split by study. The relapse rate was 20.98% (total n=261). The sample was predominantly female (64.1%), White (94.1%), and most received an active RCT intervention (63.1%). Two-thirds (66.2%) reported one or more prior depressive episodes, and 86.4% were followed up at eight months. Missingness was low overall but heterogeneous across trials, most notably for employment (8.3%) and prior episodes (10.2%).

**Table 3.**
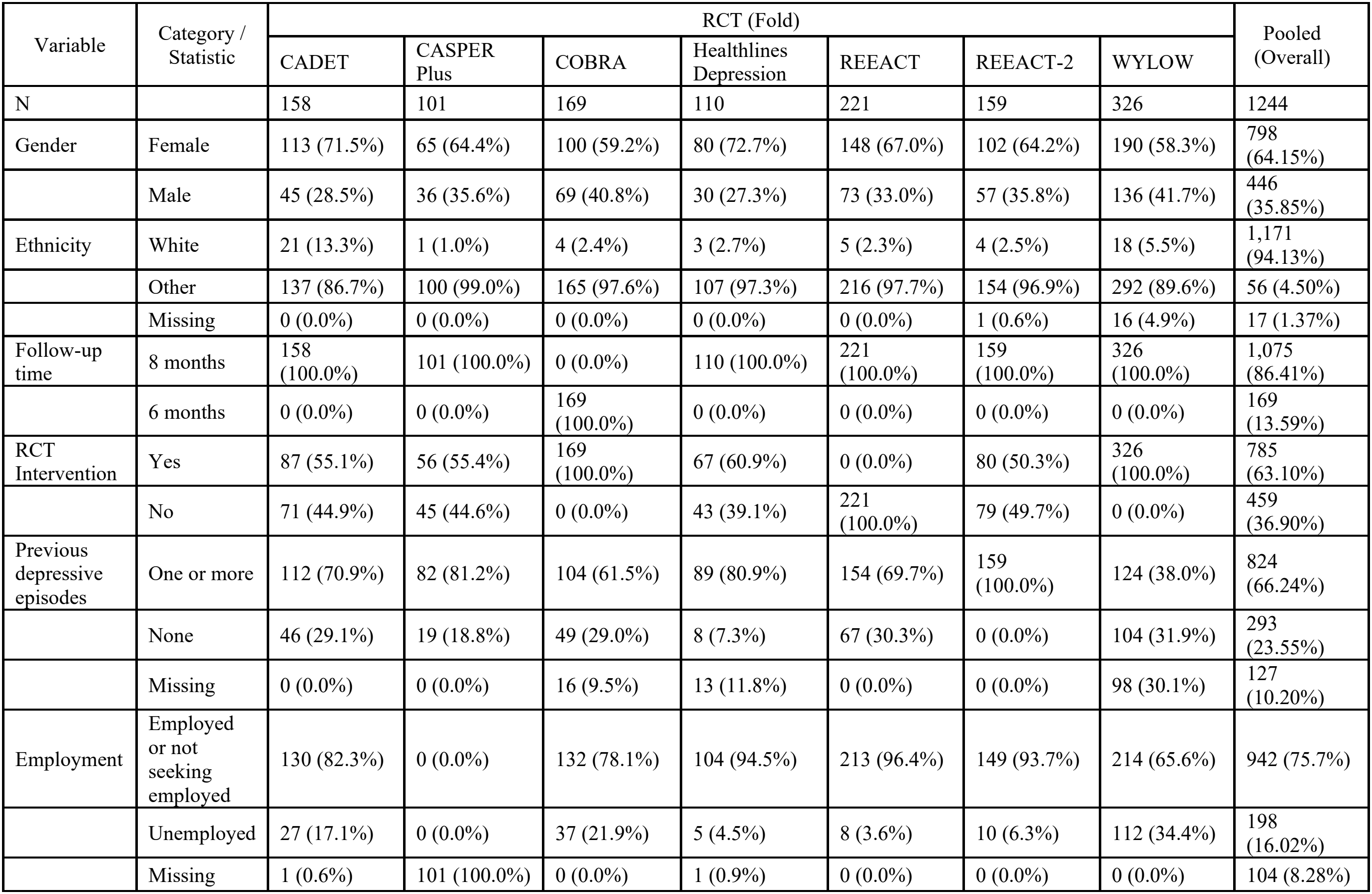
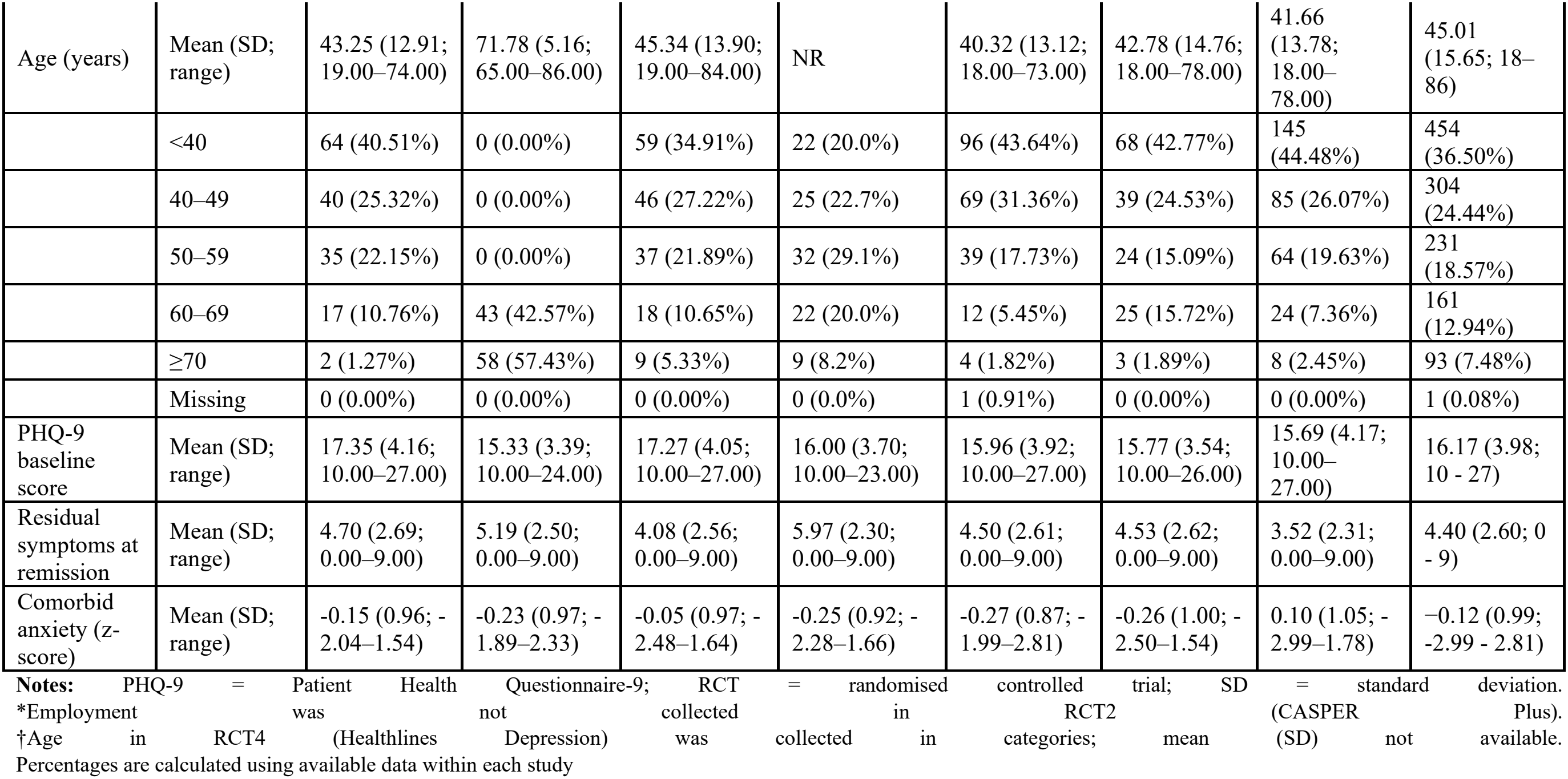
Baseline characteristics of participants by study and pooled PREDICTR dataset.

#### Primary Analysis

Final selected model parameters are provided in the Supplementary Material (Supplementary Table S1). In the primary analysis (five *a priori* selected features, chained equation imputation, decision threshold of 0.5), discrimination was generally modest across all four machine learning models. As can be seen in Table 4, the MLP model achieved the highest mean AUROC of 0.575. Fold-specific AUROCs also varied considerably; for example, the MLP fold-specific AUROCs ranged from 0.453 (95% CI 0.347–0.565) in CADET to 0.659 (95% CI 0.548–0.771) in Healthlines Depression. Brier scores were similar across all models (0.163–0.172).

**Table 4.**
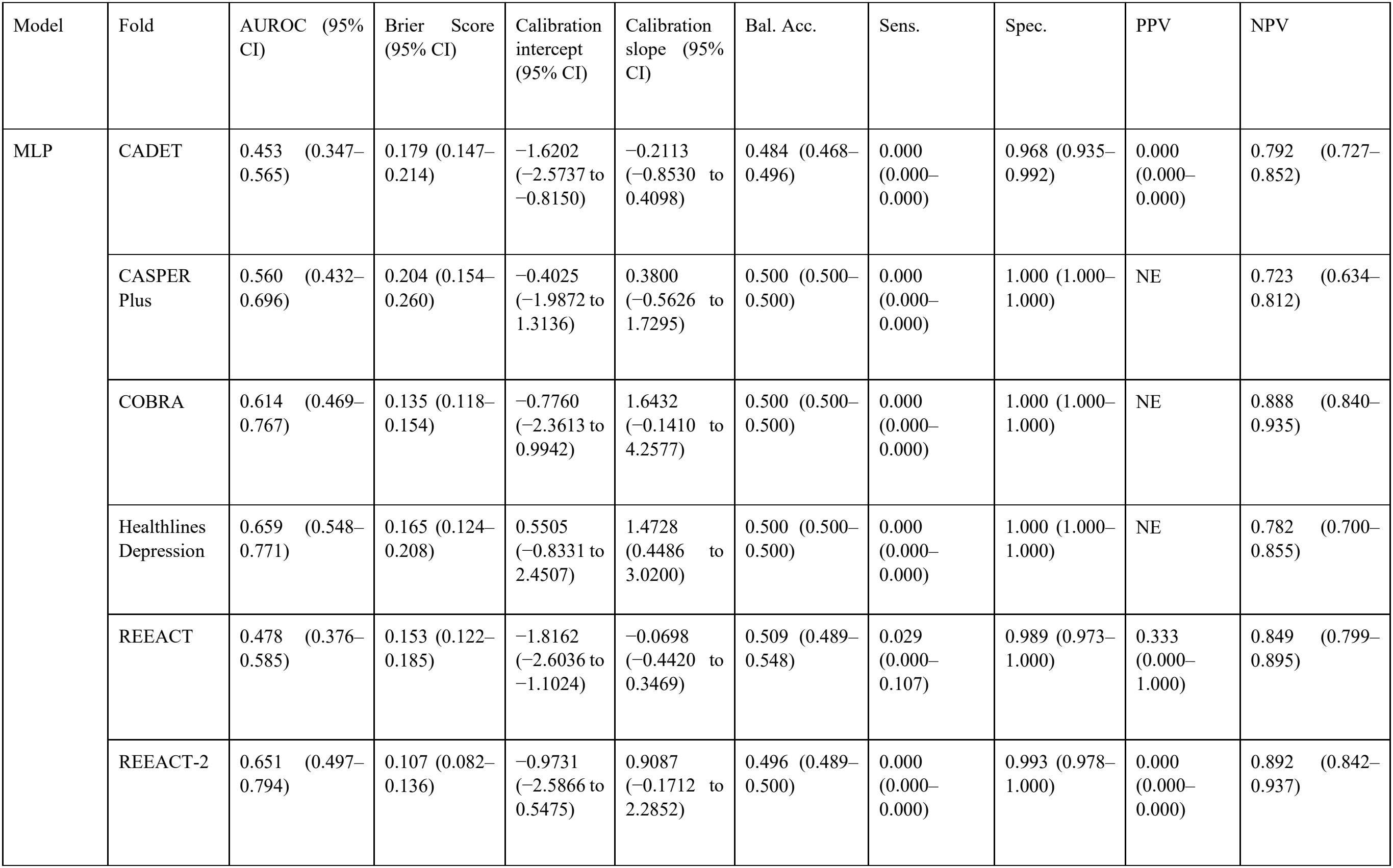
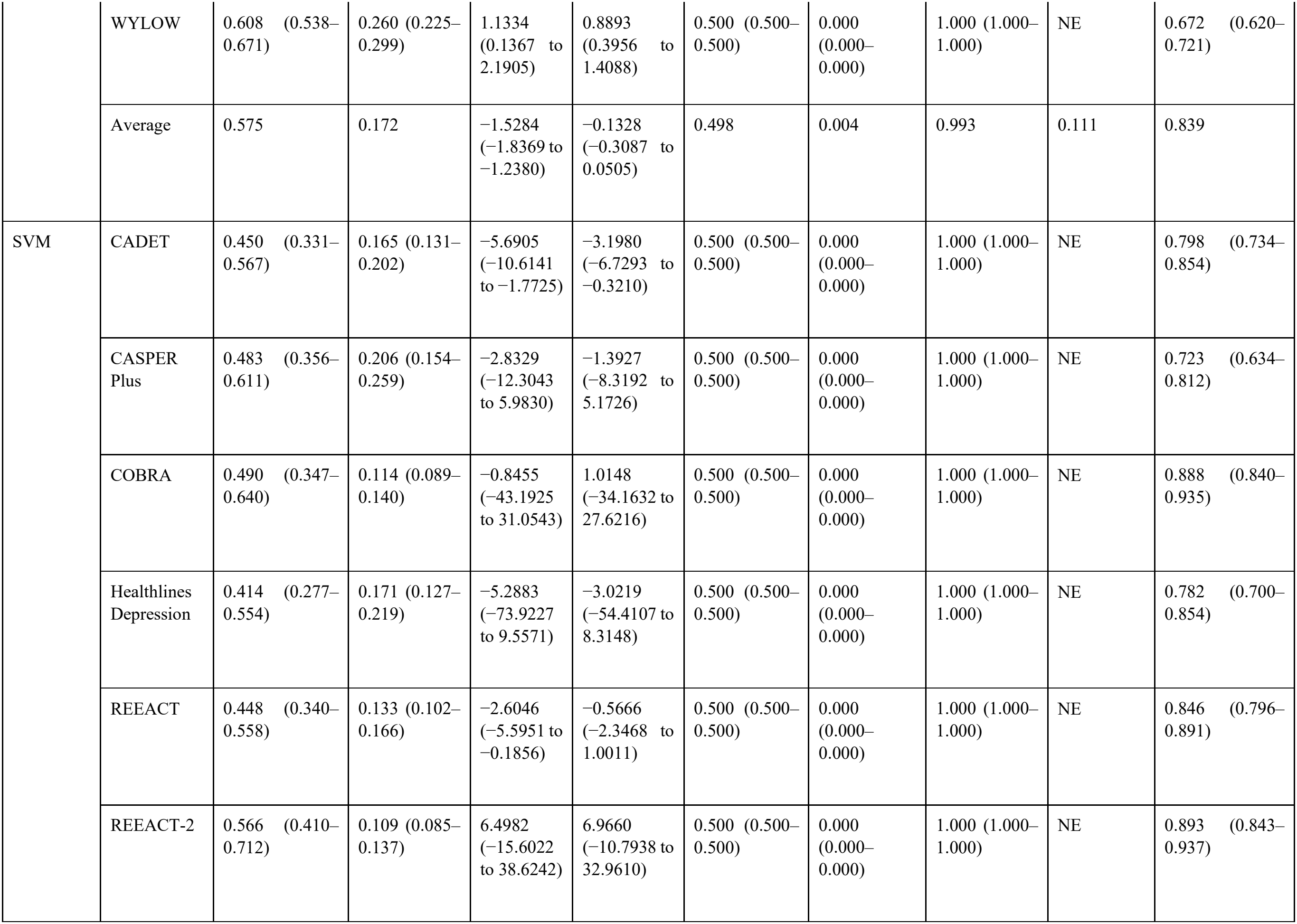
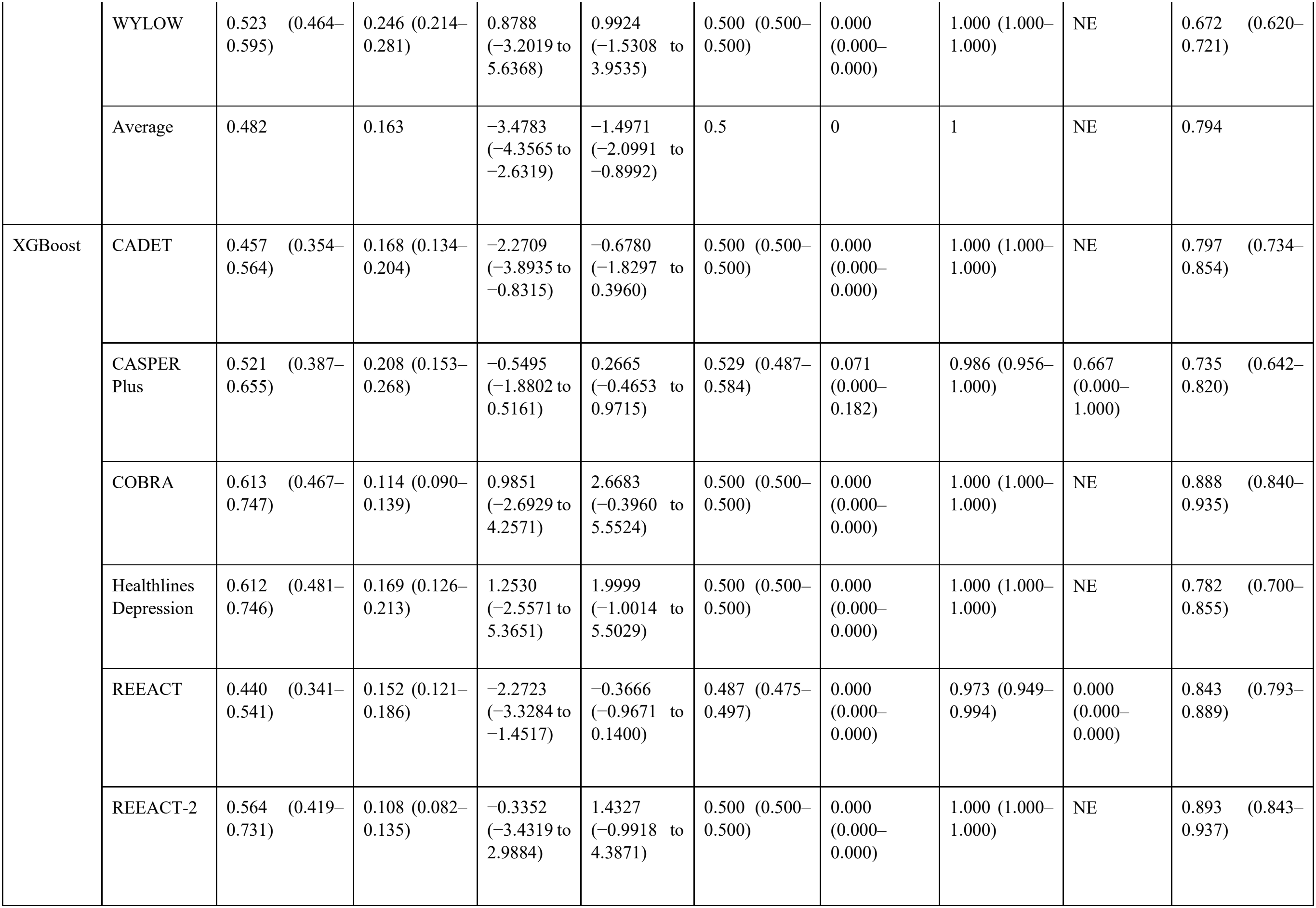
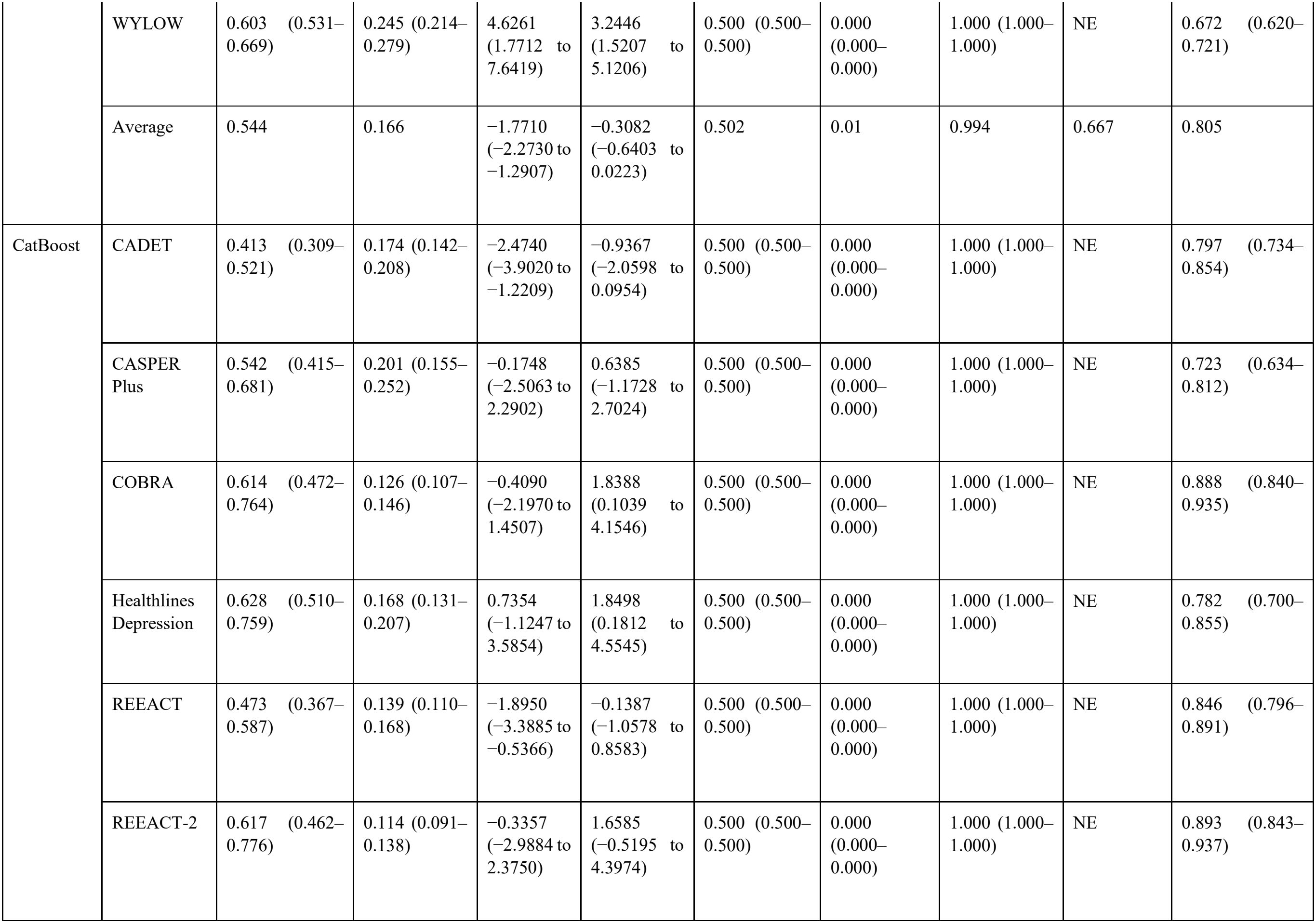
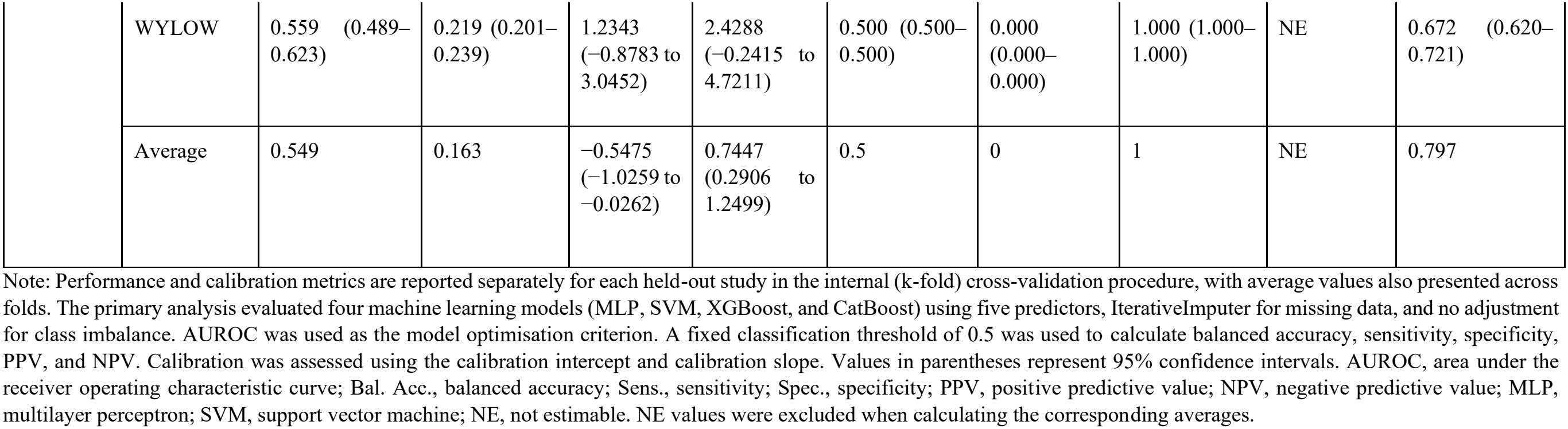
Predictive Performance and Calibration of Machine Learning Models Across Individual Internal (k-fold) cross-validation Folds with Average in the Primary Analysis at the Default Classification Threshold (0.5).

Calibration varied substantially across models (Table 4, Figure 1), with CatBoost demonstrating comparatively better average calibration (intercept −0.548, 95% CI −1.026 to −0.026; slope 0.74, 95% CI 0.291–1.250). At the prespecified 0.5 classification threshold, all models showed very high specificity (0.993–1.000) but extremely low sensitivity (0.000–0.010) (Table 4). Consequently, balanced accuracy remained close to chance across all models (0.498–0.502). PPV was frequently not estimable because no positive classifications were made in several folds, while mean NPV ranged from 0.794 to 0.839.

**Figure 1.**
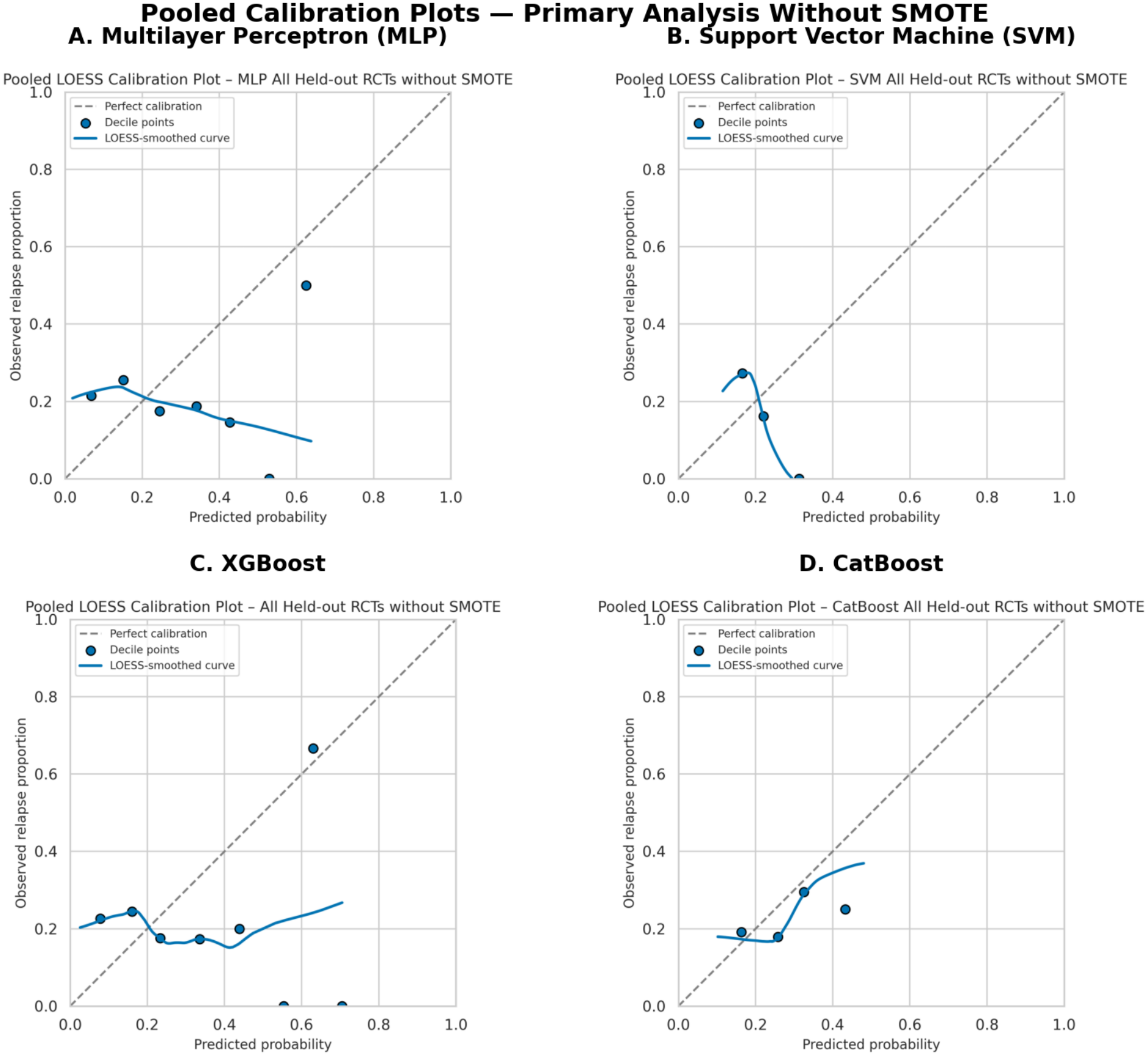
Pooled calibration plots for the four machine-learning models in the primary analysis. Pooled calibration plots for the multilayer perceptron (MLP), support vector machine (SVM), XGBoost, and CatBoost models under the primary analysis configuration (IterativeImputer, five predictors, no class-imbalance adjustment, and a fixed classification threshold of 0.50). Each panel shows observed relapse proportions against predicted probabilities across the held-out studies in the internal (k-fold) cross-validation procedure. Points represent grouped predicted probabilities, the solid line represents the LOESS-smoothed calibration curve, and the dashed 45° line represents perfect calibration. Deviations from the diagonal indicate disagreement between predicted relapse probabilities and observed relapse proportions.

To summarise performance across the seven held-out studies while accounting for between-study heterogeneity, study-specific estimates were additionally combined using random-effects meta-analysis (Table 5). The pooled results were consistent with the fold-level findings. MLP had the highest pooled AUROC (0.568, 95% CI 0.524–0.611), followed by XGBoost (0.543, 95% CI 0.483–0.602) and CatBoost (0.543, 95% CI 0.484–0.601), while SVM performed close to chance (0.492, 95% CI 0.450–0.534). Heterogeneity in AUROC was low for MLP (I² = 18.2%, τ² = 0.006) and absent for SVM (I² = 0%, τ² = 0.000), but greater for XGBoost (I² = 45.6%, τ² = 0.047) and CatBoost (I² = 42.8%, τ² = 0.043). Pooled Brier scores were similar across models (0.159–0.161), although substantial between-study heterogeneity was observed for this metric (I² = 89.2%–90.8%, τ² = 0.075–0.120). At the fixed 0.5 threshold, pooled sensitivity was effectively zero across all models. Calibration estimates were also imprecise and heterogeneous, particularly for XGBoost and CatBoost, further indicating limited consistency in predicted probabilities across studies.

**Table 5.** Random-effects pooled estimates of predictive performance and calibration across held-out studies in the primary internal (k-fold) cross-validation analysis.

|  | **Metric** | **Random_Effects_Pooled_Estimate** | **95%_CI_Lower** | **95%_CI_Upper** | **Studies_Included_k** | **τ<sup>2</sup>** | **I_squared_percent (I<sup>2</sup> (%))** | **Cochran_Q** | **Analysis_scale** |
|---|---|---|---|---|---|---|---|---|---|
| MLP | AUROC | 0.568 | 0.524 | 0.611 | 7.000 | 0.006 | 18.175 | 7.333 | Logit |
|  | Sensitivity | 0.000 | 0.000 | 0.000 | 7.000 | 0.000 | 0.000 | 0.000 | Logit |
|  | NPV | 0.808 | 0.738 | 0.862 | 7.000 | 0.242 | 87.832 | 49.311 | Logit |
|  | Brier Score | 0.161 | 0.128 | 0.201 | 7.000 | 0.114 | 89.821 | 58.947 | Logit |
|  | CITL | -0.725 | -1.397 | -0.054 | 7.000 | 0.370 | 44.519 | 10.815 | Original |
|  | Calibration Slope | 0.482 | 0.053 | 0.910 | 7.000 | 0.114 | 29.429 | 8.502 | Original |
| SVM | AUROC | 0.492 | 0.450 | 0.534 | 7.000 | 0.000 | 0.000 | 3.836 | Logit |
|  | Sensitivity | 0.000 | 0.000 | 0.000 | 7.000 | 0.000 | 0.000 | 0.000 | Logit |
|  | NPV | 0.808 | 0.738 | 0.862 | 7.000 | 0.242 | 87.832 | 49.311 | Logit |
|  | Brier_Score | 0.159 | 0.125 | 0.199 | 7.000 | 0.120 | 89.636 | 57.892 | Logit |
|  | CITL | -2.432 | -5.039 | 0.175 | 7.000 | 2.141 | 0.000 | 4.528 | Original |
|  | Calibration_Slope | -0.674 | -2.194 | 0.846 | 7.000 | 0.417 | 0.000 | 4.134 | Original |
| XGBoost | AUROC | 0.543 | 0.483 | 0.602 | 7.000 | 0.047 | 45.611 | 11.032 | Logit |
|  | Sensitivity | 0.000 | 0.000 | 0.000 | 7.000 | 0.000 | 25.090 | 8.010 | Logit |
|  | NPV | 0.808 | 0.740 | 0.862 | 7.000 | 0.231 | 87.485 | 47.943 | Logit |
|  | Brier | 0.161 | 0.128 | 0.201 | 7.000 | 0.114 | 89.222 | 55.667 | Logit |
|  | CITL | -0.092 | -1.871 | 1.687 | 7.000 | 4.248 | 77.993 | 27.264 | Original |
|  | Calibration_Slope | 0.911 | -0.271 | 2.093 | 7.000 | 1.740 | 73.593 | 22.722 | Original |
| CatBoost | AUROC | 0.543 | 0.484 | 0.601 | 7.000 | 0.043 | 42.826 | 10.494 | Logit |
|  | Sensitivity | 0.000 | 0.000 | 0.000 | 7.000 | 0.000 | 0.000 | 0.000 | Logit |
|  | NPV | 0.808 | 0.738 | 0.862 | 7.000 | 0.242 | 87.832 | 49.311 | Logit |
|  | Brier | 0.160 | 0.132 | 0.192 | 7.000 | 0.075 | 90.757 | 64.912 | Logit |
|  | CITL | -0.639 | -1.712 | 0.434 | 7.000 | 1.188 | 58.737 | 14.541 | Original |
|  | Calibration_Slope | 0.790 | -0.206 | 1.786 | 7.000 | 1.030 | 60.357 | 15.135 | Original |

**Note:** Study-specific performance estimates from the seven held-out studies in the internal (k-fold) cross-validation analysis were combined using random-effects meta-analysis. Between-study variance (τ<sup>2</sup>) was estimated using a restricted maximum likelihood (REML)-style approach, and heterogeneity was quantified using Cochran’s Q and I<sup>2</sup>. Metrics bounded between 0 and 1 (AUROC, sensitivity, NPV, and Brier score) were pooled on the logit scale and subsequently back-transformed to their original scale. Calibration-in-the-large (CITL) and calibration slope were pooled on their original scales. Estimates are presented with 95% confidence intervals. The primary analysis used five *a priori* selected predictors, IterativeImputer for missing data, no class-imbalance adjustment, and a fixed classification threshold of 0.50. AUROC = area under the receiver operating characteristic curve; NPV = negative predictive value; CITL = calibration-in-the-large; τ<sup>2</sup> = estimated between-study variance; I<sup>2</sup> = proportion of total variability attributable to between-study heterogeneity.

Overall, the primary analysis showed no consistently strong-performing model. MLP provided the highest average and random-effects pooled discrimination, while CatBoost showed comparatively better average calibration in the fold-level analysis; however, none of the models demonstrated robust discrimination, classification performance, and calibration across the held-out studies (Tables 4 and 5; Figure 1).

#### Secondary analyses

##### Baseline comparator imputation

When re-running our main analyses, but using SimpleImputer, model performance was slightly higher, with the MLP model achieving an average AUROC of 0.609 across the seven internal (k-fold) cross-validation folds. This represents the highest average AUROC observed across all model configurations evaluated in Table 2.

Given that this configuration demonstrated the highest overall discrimination, Integrated Gradients were used to examine feature attribution across the seven internal (k-fold) cross-validation folds (Figure 2). The fold-specific explanations demonstrated variation in the direction and magnitude of predictor contributions, with baseline PHQ-9, residual symptoms, previous depressive episodes, comorbid anxiety, and RCT intervention contributing differently across held-out studies. Complementary local explanations using LIME and SHAP analyses for the same model configuration are provided in Supplementary Figure S1 and S2, respectively.

**Figure 2.**
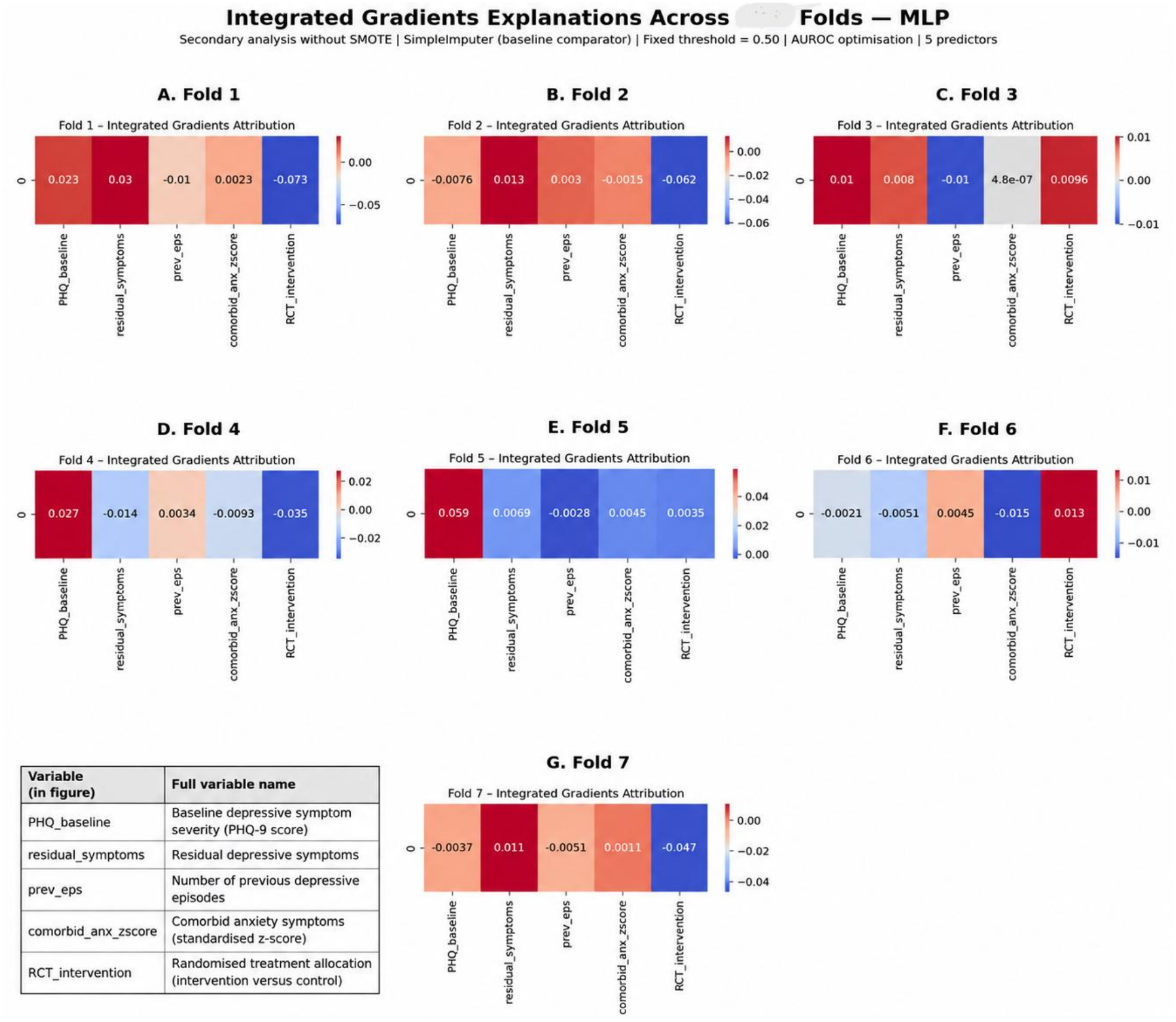
Integrated Gradients feature attribution across internal (k-fold) cross-validation folds for the MLP model with simple imputation. Integrated Gradients heatmaps showing fold-wise feature attributions for the best-performing model configuration (MLP + simple imputation; fixed classification threshold = 0.50; no class-imbalance adjustment; five predictors), which achieved the highest average AUROC (0.609) across the model configurations evaluated. Each panel represents a single individual from the held-out test set within each internal (k-fold) cross-validation fold. Red values indicate features increasing predicted relapse risk, whereas blue values indicate features reducing predicted relapse risk. Baseline PHQ-9 score, residual depressive symptoms, previous depressive episodes, comorbid anxiety, and RCT intervention showed varying contributions across folds, reflecting between-study heterogeneity.

#### Threshold optimisation

Optimising thresholds using Youden’s Index generally produced a more balanced trade-off between sensitivity and specificity. This pattern was apparent with both imputation approaches, although substantial between-study and between-model variability remained. For example, under SimpleImputer, MLP achieved a balanced accuracy of 0.626 (95% CI 0.536–0.709) in Healthlines Depression and 0.640 (95% CI 0.507–0.758) in REEACT-2 following threshold optimisation (Table 6). Overall, these secondary analyses indicate that classification threshold selection had a substantial influence on classification performance, particularly sensitivity, while performance remained heterogeneous across internal (k-fold) cross-validation folds (Table 6). Given the poor overall predictive performance, the findings from threshold optimisation using Youden’s Index should be interpreted as illustrative rather than as evidence of clinical utility.

**Table 6.** Fold-specific performance of machine learning models in secondary analyses (1, 3, and 4) evaluating alternative imputation and threshold optimisation across internal (k-fold) cross-validation folds.

|  |  |  |  |  |  | Default Threshold (0.5) (95% CI) |  |  |  |  | Optimized (Youden) (95% CI) |  |  |  |  |
| Model | Fold | Imputation method | AUROC (95% CI) | Brier Score (95% CI) | Optimal Threshold | Bal. Acc. | Sens. | Spec. | PPV | NPV | Bal. Acc. | Sens. | Spec. | PPV | NPV |
|---|---|---|---|---|---|---|---|---|---|---|---|---|---|---|---|
| MLP | CADET | Simple Imputation | 0.472 (0.361–0.581) | 0.169 (0.136–0.204) | 0.1991 | 0.500 (0.500–0.500) | 0.000 (0.000–0.000) | 1.000 (1.000–1.000) | 0.000 (0.000–0.000) | 0.797 (0.734–0.854) | 0.487 (0.390–0.581) | 0.625 (0.452–0.793) | 0.349 (0.260–0.431) | 0.196 (0.124–0.274) | 0.786 (0.673–0.889) |
|  | CASPER Plus |  | 0.585 (0.463–0.711) | 0.200 (0.152–0.249) | 0.2157 | 0.500 (0.500–0.500) | 0.000 (0.000–0.000) | 1.000 (1.000–1.000) | 0.000 (0.000–0.000) | 0.723 (0.634–0.812) | 0.583 (0.479–0.683) | 0.714 (0.536–0.875) | 0.452 (0.338–0.566) | 0.333 (0.216–0.460) | 0.805 (0.681–0.920) |
|  | COBRA |  | 0.647 (0.505–0.788) | 0.129 (0.112–0.148) | 0.2471 | 0.500 (0.500–0.500) | 0.000 (0.000–0.000) | 1.000 (1.000–1.000) | 0.000 (0.000–0.000) | 0.888 (0.840–0.935) | 0.554 (0.471–0.620) | 0.895 (0.737–1.000) | 0.213 (0.150–0.283) | 0.126 (0.071–0.188) | 0.941 (0.853–1.000) |
|  | Healthlines Depression |  | 0.680 (0.568–0.793) | 0.165 (0.121–0.210) | 0.177 | 0.500 (0.500–0.500) | 0.000 (0.000–0.000) | 1.000 (1.000–1.000) | 0.000 (0.000–0.000) | 0.782 (0.700–0.855) | 0.626 (0.536–0.709) | 0.833 (0.680–0.963) | 0.419 (0.315–0.519) | 0.286 (0.182–0.397) | 0.900 (0.800–0.978) |
|  | REEACT |  | 0.539 (0.422–0.651) | 0.137 (0.111–0.163) | 0.2515 | 0.500 (0.500–0.500) | 0.000 (0.000–0.000) | 1.000 (1.000–1.000) | 0.000 (0.000–0.000) | 0.846 (0.796–0.891) | 0.553 (0.456–0.649) | 0.471 (0.308–0.643) | 0.636 (0.569–0.704) | 0.191 (0.109–0.281) | 0.869 (0.809–0.924) |
|  | REEACT-2 |  | 0.677 (0.563–0.787) | 0.108 (0.086–0.134) | 0.2529 | 0.500 (0.500–0.500) | 0.000 (0.000–0.000) | 1.000 (1.000–1.000) | 0.000 (0.000–0.000) | 0.893 (0.843–0.937) | 0.640 (0.507–0.758) | 0.647 (0.400–0.867) | 0.634 (0.556–0.705) | 0.175 (0.082–0.274) | 0.938 (0.882–0.979) |
|  | WYLOW |  | 0.665 (0.604–0.724) | 0.248 (0.216–0.286) | 0.1775 | 0.500 (0.500–0.500) | 0.000 (0.000–0.000) | 1.000 (1.000–1.000) | 0.000 (0.000–0.000) | 0.672 (0.620–0.721) | 0.564 (0.519–0.610) | 0.234 (0.154–0.313) | 0.895 (0.855–0.930) | 0.521 (0.375–0.660) | 0.705 (0.647–0.754) |
|  | Average |  | 0.609 | 0.165 | 0.217 | 0.5 | 0 | 1 | 0 | 0.8 | 0.572 | 0.631 | 0.514 | 0.261 | 0.849 |
| SVM | CADET |  | 0.476 (0.358–0.582) | 0.167 (0.133–0.205) | 0.2047 | 0.479 (0.424–0.545) | 0.094 (0.000–0.208) | 0.865 (0.800–0.919) | 0.150 (0.000–0.318) | 0.790 (0.721–0.854) | 0.504 (0.402–0.607) | 0.469 (0.286–0.647) | 0.540 (0.453–0.626) | 0.205 (0.115–0.301) | 0.800 (0.713–0.882) |
|  | CASPER Plus |  | 0.545 (0.409–0.673) | 0.205 (0.154–0.260) | 0.2022 | 0.515 (0.468–0.574) | 0.071 (0.000–0.182) | 0.959 (0.905–1.000) | 0.400 (0.000–1.000) | 0.729 (0.634–0.816) | 0.511 (0.403–0.622) | 0.393 (0.208–0.583) | 0.630 (0.521–0.736) | 0.289 (0.149–0.444) | 0.730 (0.614–0.833) |
|  | COBRA |  | 0.637 (0.502–0.771) | 0.111 (0.087–0.137) | 0.2204 | 0.591 (0.476–0.705) | 0.316 (0.091–0.538) | 0.867 (0.807–0.922) | 0.231 (0.069–0.412) | 0.909 (0.859–0.952) | 0.615 (0.498–0.729) | 0.737 (0.529–0.938) | 0.493 (0.414–0.570) | 0.156 (0.086–0.233) | 0.937 (0.875–0.988) |
|  | Healthlines Depression |  | 0.552 (0.429–0.696) | 0.170 (0.127–0.217) | 0.2086 | 0.524 (0.473–0.591) | 0.083 (0.000–0.222) | 0.965 (0.920–1.000) | 0.400 (0.000–1.000) | 0.790 (0.713–0.868) | 0.514 (0.407–0.640) | 0.458 (0.263–0.677) | 0.570 (0.458–0.671) | 0.229 (0.115–0.365) | 0.790 (0.683–0.889) |
|  | REEACT |  | 0.411 (0.314–0.511) | 0.135 (0.110–0.163) | 0.2219 | 0.500 (0.500–0.500) | 0.000 (0.000–0.000) | 1.000 (1.000–1.000) | 0.000 (0.000–0.000) | 0.846 (0.796–0.891) | 0.430 (0.353–0.513) | 0.235 (0.102–0.390) | 0.626 (0.553–0.695) | 0.103 (0.042–0.173) | 0.818 (0.752–0.881) |
|  | REEACT-2 |  | 0.527 (0.364–0.670) | 0.109 (0.085–0.137) | 0.2246 | 0.500 (0.500–0.500) | 0.000 (0.000–0.000) | 1.000 (1.000–1.000) | 0.000 (0.000–0.000) | 0.893 (0.843–0.937) | 0.476 (0.345–0.596) | 0.529 (0.278–0.762) | 0.423 (0.336–0.507) | 0.099 (0.041–0.161) | 0.882 (0.795–0.955) |
|  | WYLOW |  | 0.453 (0.388–0.514) | 0.248 (0.215–0.282) | Not finite | 0.500 (0.500–0.500) | 0.000 (0.000–0.000) | 1.000 (1.000–1.000) | 0.000 (0.000–0.000) | 0.672 (0.620–0.721) | 0.500 (0.500–0.500) | 0.000 (0.000–0.000) | 1.000 (1.000–1.000) | 0.000 (0.000–0.000) | 0.672 (0.620–0.721) |
|  | Average |  | 0.514 | 0.164 | 0.214 | 0.516 | 0.081 | 0.951 | 0.169 | 0.804 | 0.507 | 0.403 | 0.612 | 0.154 | 0.804 |
| XGBoost | CADET |  | 0.443 (0.345–0.549) | 0.168 (0.135–0.205) | 0.2015 | 0.500 (0.500–0.500) | 0.000 (0.000–0.000) | 1.000 (1.000–1.000) | 0.000 (0.000–0.000) | 0.797 (0.734–0.854) | 0.433 (0.339–0.532) | 0.469 (0.294–0.645) | 0.397 (0.305–0.479) | 0.165 (0.092–0.242) | 0.746 (0.639–0.841) |
|  | CASPER Plus |  | 0.524 (0.392–0.662) | 0.204 (0.154–0.260) | 0.2409 | 0.500 (0.500–0.500) | 0.000 (0.000–0.000) | 1.000 (1.000–1.000) | 0.000 (0.000–0.000) | 0.723 (0.634–0.812) | 0.558 (0.457–0.658) | 0.321 (0.154–0.500) | 0.795 (0.697–0.883) | 0.375 (0.174–0.577) | 0.753 (0.652–0.846) |
|  | COBRA |  | 0.609 (0.469–0.738) | 0.115 (0.094–0.139) | 0.2436 | 0.500 (0.500–0.500) | 0.000 (0.000–0.000) | 1.000 (1.000–1.000) | 0.000 (0.000–0.000) | 0.888 (0.840–0.935) | 0.562 (0.439–0.668) | 0.684 (0.444–0.889) | 0.440 (0.359–0.526) | 0.134 (0.067–0.207) | 0.917 (0.850–0.973) |
|  | Healthlines Depression |  | 0.623 (0.494–0.757) | 0.166 (0.124–0.210) | 0.2183 | 0.500 (0.500–0.500) | 0.000 (0.000–0.000) | 1.000 (1.000–1.000) | 0.000 (0.000–0.000) | 0.782 (0.700–0.855) | 0.614 (0.503–0.726) | 0.542 (0.346–0.741) | 0.686 (0.584–0.789) | 0.325 (0.179–0.478) | 0.843 (0.750–0.922) |
|  | REEACT |  | 0.486 (0.378–0.590) | 0.138 (0.110–0.168) | 0.2129 | 0.500 (0.500–0.500) | 0.000 (0.000–0.000) | 1.000 (1.000–1.000) | 0.000 (0.000–0.000) | 0.846 (0.796–0.891) | 0.512 (0.430–0.606) | 0.441 (0.289–0.611) | 0.583 (0.510–0.653) | 0.161 (0.091–0.245) | 0.852 (0.787–0.912) |
|  | REEACT-2 |  | 0.542 (0.411–0.675) | 0.109 (0.083–0.137) | 0.2219 | 0.500 (0.500–0.500) | 0.000 (0.000–0.000) | 1.000 (1.000–1.000) | 0.000 (0.000–0.000) | 0.893 (0.843–0.937) | 0.531 (0.406–0.651) | 0.471 (0.231–0.700) | 0.592 (0.507–0.674) | 0.121 (0.047–0.203) | 0.903 (0.841–0.958) |
|  | WYLOW |  | 0.577 (0.517–0.641) | 0.247 (0.215–0.283) | 0.1809 | 0.505 (0.500–0.515) | 0.009 (0.000–0.031) | 1.000 (1.000–1.000) | 1.000 (0.000–1.000) | 0.674 (0.623–0.721) | 0.562 (0.508–0.616) | 0.402 (0.310–0.490) | 0.721 (0.659–0.782) | 0.413 (0.324–0.505) | 0.712 (0.650–0.768) |
|  | Average |  | 0.543 | 0.164 | 0.217 | 0.501 | 0.001 | 1 | 0.143 | 0.8 | 0.539 | 0.476 | 0.602 | 0.242 | 0.818 |
| CatBoost | CADET |  | 0.391 (0.294–0.495) | 0.207 (0.168–0.251) | 0.2315 | 0.448 (0.420–0.476) | 0.000 (0.000–0.000) | 0.897 (0.840–0.952) | 0.000 (0.000–0.000) | 0.779 (0.711–0.841) | 0.442 (0.357–0.536) | 0.312 (0.167–0.481) | 0.571 (0.481–0.653) | 0.156 (0.074–0.250) | 0.766 (0.674–0.849) |
|  | CASPER Plus |  | 0.487 (0.355–0.624) | 0.219 (0.160–0.283) | 0.2412 | 0.522 (0.477–0.581) | 0.071 (0.000–0.182) | 0.973 (0.929–1.000) | 0.500 (0.000–1.000) | 0.732 (0.638–0.818) | 0.558 (0.459–0.663) | 0.321 (0.167–0.500) | 0.795 (0.699–0.880) | 0.375 (0.179–0.577) | 0.753 (0.653–0.846) |
|  | COBRA |  | 0.513 (0.390–0.638) | 0.135 (0.110–0.162) | 0.2345 | 0.510 (0.471–0.572) | 0.053 (0.000–0.177) | 0.967 (0.934–0.993) | 0.167 (0.000–0.500) | 0.890 (0.840–0.937) | 0.477 (0.350–0.596) | 0.474 (0.231–0.692) | 0.480 (0.404–0.556) | 0.103 (0.042–0.169) | 0.878 (0.805–0.944) |
|  | Healthlines Depression |  | 0.578 (0.441–0.707) | 0.170 (0.121–0.216) | 0.2378 | 0.536 (0.489–0.608) | 0.083 (0.000–0.222) | 0.988 (0.962–1.000) | 0.667 (0.000–1.000) | 0.794 (0.720–0.872) | 0.524 (0.423–0.636) | 0.292 (0.120–0.500) | 0.756 (0.663–0.843) | 0.250 (0.100–0.444) | 0.793 (0.705–0.880) |
|  | REEACT |  | 0.476 (0.362–0.593) | 0.149 (0.117–0.188) | 0.2357 | 0.521 (0.487–0.571) | 0.059 (0.000–0.156) | 0.984 (0.962–1.000) | 0.400 (0.000–1.000) | 0.852 (0.800–0.898) | 0.495 (0.409–0.583) | 0.294 (0.143–0.447) | 0.695 (0.630–0.765) | 0.149 (0.068–0.239) | 0.844 (0.778–0.902) |
|  | REEACT-2 |  | 0.574 (0.444–0.722) | 0.124 (0.094–0.156) | 0.2565 | 0.515 (0.475–0.590) | 0.059 (0.000–0.211) | 0.972 (0.942–0.993) | 0.200 (0.000–0.669) | 0.896 (0.846–0.942) | 0.544 (0.431–0.673) | 0.412 (0.190–0.667) | 0.676 (0.596–0.752) | 0.132 (0.053–0.231) | 0.906 (0.848–0.956) |
|  | WYLOW |  | 0.596 (0.531–0.660) | 0.252 (0.215–0.291) | 0.2027 | 0.512 (0.498–0.530) | 0.028 (0.000–0.062) | 0.995 (0.982–1.000) | 0.750 (0.000–1.000) | 0.677 (0.625–0.724) | 0.534 (0.491–0.576) | 0.178 (0.105–0.250) | 0.890 (0.847–0.931) | 0.442 (0.293–0.585) | 0.689 (0.634–0.740) |
|  | Average |  | 0.516 | 0.179 | 0.234 | 0.509 | 0.05 | 0.968 | 0.383 | 0.803 | 0.511 | 0.326 | 0.695 | 0.23 | 0.804 |
| MLP | CADET | Iterative Imputation | 0.453 (0.347–0.565) | 0.179 (0.147–0.214) | 0.2283 | 0.484 (0.468–0.496) | 0.000 (0.000–0.000) | 0.968 (0.935–0.992) | 0.000 (0.000–0.000) | 0.792 (0.727–0.852) | 0.445 (0.351–0.545) | 0.438 (0.267–0.611) | 0.452 (0.363–0.541) | 0.169 (0.094–0.256) | 0.760 (0.654–0.854) |
|  | CASPER Plus |  | 0.560 (0.432–0.696) | 0.204 (0.154–0.260) | 0.2095 | 0.500 (0.500–0.500) | 0.000 (0.000–0.000) | 1.000 (1.000–1.000) | NE | 0.723 (0.634–0.812) | 0.511 (0.403–0.625) | 0.393 (0.208–0.581) | 0.630 (0.519–0.740) | 0.289 (0.143–0.453) | 0.730 (0.610–0.838) |
|  | COBRA |  | 0.614 (0.469–0.767) | 0.135 (0.118–0.154) | 0.2414 | 0.500 (0.500–0.500) | 0.000 (0.000–0.000) | 1.000 (1.000–1.000) | NE | 0.888 (0.840–0.935) | 0.567 (0.500–0.621) | 0.947 (0.833–1.000) | 0.187 (0.124–0.252) | 0.129 (0.076–0.188) | 0.966 (0.885–1.000) |
|  | Healthlines Depression |  | 0.659 (0.548–0.771) | 0.165 (0.124–0.208) | 0.1978 | 0.500 (0.500–0.500) | 0.000 (0.000–0.000) | 1.000 (1.000–1.000) | NE | 0.782 (0.700–0.855) | 0.632 (0.538–0.717) | 0.833 (0.679–0.962) | 0.430 (0.329–0.532) | 0.290 (0.182–0.400) | 0.902 (0.800–0.977) |
|  | REEACT |  | 0.478 (0.376–0.585) | 0.153 (0.122–0.185) | 0.242 | 0.509 (0.489–0.548) | 0.029 (0.000–0.107) | 0.989 (0.973–1.000) | 0.333 (0.000–1.000) | 0.849 (0.799–0.895) | 0.504 (0.413–0.598) | 0.382 (0.220–0.549) | 0.626 (0.553–0.691) | 0.157 (0.082–0.238) | 0.848 (0.784–0.906) |
|  | REEACT-2 |  | 0.651 (0.497–0.794) | 0.107 (0.082–0.136) | 0.2063 | 0.496 (0.489–0.500) | 0.000 (0.000–0.000) | 0.993 (0.978–1.000) | 0.000 (0.000–0.000) | 0.892 (0.842–0.937) | 0.632 (0.514–0.739) | 0.765 (0.550–0.947) | 0.500 (0.421–0.580) | 0.155 (0.081–0.240) | 0.947 (0.892–0.988) |
|  | WYLOW |  | 0.608 (0.538–0.671) | 0.260 (0.225–0.299) | 0.1343 | 0.500 (0.500–0.500) | 0.000 (0.000–0.000) | 1.000 (1.000–1.000) | NE | 0.672 (0.620–0.721) | 0.576 (0.519–0.631) | 0.439 (0.346–0.531) | 0.712 (0.655–0.767) | 0.427 (0.333–0.516) | 0.722 (0.662–0.778) |
|  | Average |  | 0.575 | 0.172 | 0.209 | 0.498 | 0.004 | 0.993 | 0.111 | 0.839 | 0.552 | 0.6 | 0.505 | 0.231 | 0.839 |
| SVM | CADET |  | 0.450 (0.331–0.567) | 0.165 (0.131–0.202) | 0.207 | 0.500 (0.500–0.500) | 0.000 (0.000–0.000) | 1.000 (1.000–1.000) | NE | 0.798 (0.734–0.854) | 0.472 (0.378–0.572) | 0.500 (0.324–0.679) | 0.444 (0.364–0.523) | 0.186 (0.108–0.277) | 0.778 (0.682–0.875) |
|  | CASPER Plus |  | 0.483 (0.356–0.611) | 0.206 (0.154–0.259) | 0.202 | 0.500 (0.500–0.500) | 0.000 (0.000–0.000) | 1.000 (1.000–1.000) | NE | 0.723 (0.634–0.812) | 0.494 (0.394–0.594) | 0.714 (0.531–0.880) | 0.274 (0.173–0.379) | 0.274 (0.167–0.391) | 0.714 (0.545–0.880) |
|  | COBRA |  | 0.490 (0.347–0.640) | 0.114 (0.089–0.140) | 0.224 | 0.500 (0.500–0.500) | 0.000 (0.000–0.000) | 1.000 (1.000–1.000) | NE | 0.888 (0.840–0.935) | 0.503 (0.500–0.510) | 1.000 (1.000–1.000) | 0.007 (0.000–0.020) | 0.113 (0.066–0.162) | 1.000 (1.000–1.000) |
|  | Healthlines Depression |  | 0.414 (0.277–0.554) | 0.171 (0.127–0.219) | Not finite | 0.500 (0.500–0.500) | 0.000 (0.000–0.000) | 1.000 (1.000–1.000) | NE | 0.782 (0.700–0.854) | 0.500 (0.500–0.500) | 0.000 (0.000–0.000) | 1.000 (1.000–1.000) | NE | 0.782 (0.700–0.854) |
|  | REEACT |  | 0.448 (0.340–0.558) | 0.133 (0.102–0.166) | 0.239 | 0.500 (0.500–0.500) | 0.000 (0.000–0.000) | 1.000 (1.000–1.000) | NE | 0.846 (0.796–0.891) | 0.497 (0.460–0.545) | 0.059 (0.000–0.150) | 0.936 (0.897–0.968) | 0.143 (0.000–0.364) | 0.845 (0.794–0.894) |
|  | REEACT-2 |  | 0.566 (0.410–0.712) | 0.109 (0.085–0.137) | 0.224 | 0.500 (0.500–0.500) | 0.000 (0.000–0.000) | 1.000 (1.000–1.000) | NE | 0.893 (0.843–0.937) | 0.545 (0.421–0.673) | 0.471 (0.214–0.722) | 0.620 (0.540–0.697) | 0.129 (0.052–0.217) | 0.907 (0.848–0.960) |
|  | WYLOW |  | 0.523 (0.464–0.595) | 0.246 (0.214–0.281) | 0.16 | 0.500 (0.500–0.500) | 0.000 (0.000–0.000) | 1.000 (1.000–1.000) | NE | 0.672 (0.620–0.721) | 0.531 (0.483–0.582) | 0.729 (0.650–0.817) | 0.333 (0.276–0.397) | 0.348 (0.290–0.410) | 0.716 (0.629–0.796) |
|  | Average |  | 0.482 | 0.163 | 0.209 | 0.5 | 0 | 1 | NE | 0.794 | 0.506 | 0.496 | 0.516 | 0.199 | 0.82 |
| XGBoost | CADET |  | 0.457 (0.354–0.564) | 0.168 (0.134–0.204) | 0.2192 | 0.500 (0.500–0.500) | 0.000 (0.000–0.000) | 1.000 (1.000–1.000) | NE | 0.797 (0.734–0.854) | 0.450 (0.362–0.544) | 0.344 (0.184–0.500) | 0.556 (0.467–0.641) | 0.164 (0.081–0.261) | 0.769 (0.683–0.851) |
|  | CASPER Plus |  | 0.521 (0.387–0.655) | 0.208 (0.153–0.268) | 0.2413 | 0.529 (0.487–0.584) | 0.071 (0.000–0.182) | 0.986 (0.956–1.000) | 0.667 (0.000–1.000) | 0.735 (0.642–0.820) | 0.540 (0.446–0.637) | 0.286 (0.111–0.455) | 0.795 (0.706–0.883) | 0.348 (0.150–0.560) | 0.744 (0.640–0.836) |
|  | COBRA |  | 0.613 (0.467–0.747) | 0.114 (0.090–0.139) | 0.2387 | 0.500 (0.500–0.500) | 0.000 (0.000–0.000) | 1.000 (1.000–1.000) | NE | 0.888 (0.840–0.935) | 0.542 (0.423–0.649) | 0.684 (0.444–0.889) | 0.400 (0.320–0.477) | 0.126 (0.063–0.196) | 0.909 (0.836–0.971) |
|  | Healthlines Depression |  | 0.612 (0.481–0.746) | 0.169 (0.126–0.213) | 0.2164 | 0.500 (0.500–0.500) | 0.000 (0.000–0.000) | 1.000 (1.000–1.000) | NE | 0.782 (0.700–0.855) | 0.620 (0.510–0.728) | 0.542 (0.346–0.741) | 0.698 (0.600–0.800) | 0.333 (0.184–0.488) | 0.845 (0.754–0.923) |
|  | REEACT |  | 0.440 (0.341–0.541) | 0.152 (0.121–0.186) | 0.2187 | 0.487 (0.475–0.497) | 0.000 (0.000–0.000) | 0.973 (0.949–0.994) | 0.000 (0.000–0.000) | 0.843 (0.793–0.889) | 0.469 (0.383–0.557) | 0.324 (0.167–0.483) | 0.615 (0.541–0.681) | 0.133 (0.062–0.211) | 0.833 (0.767–0.894) |
|  | REEACT-2 |  | 0.564 (0.419–0.731) | 0.108 (0.082–0.135) | 0.2257 | 0.500 (0.500–0.500) | 0.000 (0.000–0.000) | 1.000 (1.000–1.000) | NE | 0.893 (0.843–0.937) | 0.537 (0.412–0.669) | 0.412 (0.187–0.667) | 0.662 (0.582–0.743) | 0.127 (0.048–0.228) | 0.904 (0.848–0.956) |
|  | WYLOW |  | 0.603 (0.531–0.669) | 0.245 (0.214–0.279) | 0.1611 | 0.500 (0.500–0.500) | 0.000 (0.000–0.000) | 1.000 (1.000–1.000) | NE | 0.672 (0.620–0.721) | 0.554 (0.491–0.613) | 0.533 (0.436–0.626) | 0.575 (0.509–0.637) | 0.380 (0.305–0.455) | 0.716 (0.653–0.784) |
|  | Average |  | 0.544 | 0.166 | 0.217 | 0.502 | 0.01 | 0.994 | 0.667 | 0.805 | 0.53 | 0.446 | 0.614 | 0.23 | 0.817 |
| CatBoost | CADET |  | 0.413 (0.309–0.521) | 0.174 (0.142–0.208) | 0.2566 | 0.500 (0.500–0.500) | 0.000 (0.000–0.000) | 1.000 (1.000–1.000) | NE | 0.797 (0.734–0.854) | 0.457 (0.370–0.561) | 0.375 (0.214–0.548) | 0.540 (0.451–0.625) | 0.171 (0.091–0.267) | 0.773 (0.680–0.859) |
|  | CASPER Plus |  | 0.542 (0.415–0.681) | 0.201 (0.155–0.252) | 0.2519 | 0.500 (0.500–0.500) | 0.000 (0.000–0.000) | 1.000 (1.000–1.000) | NE | 0.723 (0.634–0.812) | 0.555 (0.454–0.664) | 0.357 (0.174–0.543) | 0.753 (0.654–0.853) | 0.357 (0.182–0.548) | 0.753 (0.653–0.849) |
|  | COBRA |  | 0.614 (0.472–0.764) | 0.126 (0.107–0.146) | 0.2718 | 0.500 (0.500–0.500) | 0.000 (0.000–0.000) | 1.000 (1.000–1.000) | NE | 0.888 (0.840–0.935) | 0.542 (0.423–0.658) | 0.684 (0.466–0.900) | 0.400 (0.318–0.477) | 0.126 (0.065–0.195) | 0.909 (0.836–0.971) |
|  | Healthlines Depression |  | 0.628 (0.510–0.759) | 0.168 (0.131–0.207) | 0.239 | 0.500 (0.500–0.500) | 0.000 (0.000–0.000) | 1.000 (1.000–1.000) | NE | 0.782 (0.700–0.855) | 0.563 (0.458–0.667) | 0.708 (0.520–0.882) | 0.419 (0.316–0.522) | 0.254 (0.147–0.359) | 0.837 (0.721–0.941) |
|  | REEACT |  | 0.473 (0.367–0.587) | 0.139 (0.110–0.168) | 0.268 | 0.500 (0.500–0.500) | 0.000 (0.000–0.000) | 1.000 (1.000–1.000) | NE | 0.846 (0.796–0.891) | 0.489 (0.415–0.572) | 0.235 (0.102–0.389) | 0.743 (0.679–0.802) | 0.143 (0.055–0.242) | 0.842 (0.786–0.898) |
|  | REEACT-2 |  | 0.617 (0.462–0.776) | 0.114 (0.091–0.138) | 0.2641 | 0.500 (0.500–0.500) | 0.000 (0.000–0.000) | 1.000 (1.000–1.000) | NE | 0.893 (0.843–0.937) | 0.592 (0.465–0.721) | 0.529 (0.292–0.765) | 0.655 (0.586–0.730) | 0.155 (0.067–0.250) | 0.921 (0.863–0.969) |
|  | WYLOW |  | 0.559 (0.489–0.623) | 0.219 (0.201–0.239) | 0.3128 | 0.500 (0.500–0.500) | 0.000 (0.000–0.000) | 1.000 (1.000–1.000) | NE | 0.672 (0.620–0.721) | 0.529 (0.473–0.583) | 0.383 (0.288–0.479) | 0.676 (0.612–0.735) | 0.366 (0.280–0.455) | 0.692 (0.629–0.751) |
|  | Average |  | 0.549 | 0.163 | 0.266 | 0.5 | 0 | 1 | NE | 0.797 | 0.532 | 0.467 | 0.598 | 0.225 | 0.818 |

Note: Performance metrics are reported separately for each held-out study in the internal (k-fold) cross-validation procedure, with average values also presented across folds. The table presents results relevant to Secondary Analysis 1 (alternative imputation), Secondary Analysis 3 (threshold optimisation), and Secondary Analysis 4 (alternative imputation + threshold optimisation). Secondary Analysis 1 evaluated MLP, SVM, XGBoost, and CatBoost using five predictors, SimpleImputer for missing data, no class-imbalance adjustment, and a fixed classification threshold of 0.50. Secondary Analysis 3 evaluated the same four models and five predictors using IterativeImputer, no class-imbalance adjustment, and classification thresholds optimised using Youden’s Index. Secondary Analysis 4 used SimpleImputer with thresholds optimised using Youden’s Index, with no class-imbalance adjustment. AUROC was used as the model optimisation criterion. For comparison, classification performance is presented at the fixed threshold of 0.50 and at the fold-specific threshold selected using Youden’s Index. Values in parentheses represent 95% confidence intervals. AUROC, area under the receiver operating characteristic curve; Bal. Acc., balanced accuracy; Sens., sensitivity; Spec., specificity; PPV, positive predictive value; NPV, negative predictive value; MLP, multilayer perceptron; SVM, support vector machine; NE, not estimable. NE values were excluded when calculating the corresponding averages.

#### Class-imbalance adjustment using SMOTE

Supplementary Table S2 summarises the average performance metrics in the test fold (mean across folds) when using SMOTE to adjust for class imbalance. No significant differences in model performance were observed. Discrimination was modest (AUROC = 0.519–0.598), with MLP + SimpleImputer + SMOTE performing best (AUROC = 0.598; Supplementary Table S3). Calibration and explainability analyses are provided in Supplementary Table S4 and Figures S3–S9.

#### Extended predictor set and threshold optimisation

Secondary Analyses 6 and 7 examined whether extending the predictor set to seven variables, through the addition of age and employment status, and subsequently optimising the classification threshold using Youden’s Index influenced model performance (Supplementary Table S5). Both analyses used IterativeImputer, no class-imbalance adjustment, and all seven internal (k-fold) cross-validation folds.

With the fixed 0.50 threshold (Secondary Analysis 6), classification performance was poor, with most models showing zero sensitivity and specificity approaching 1.00 across internal (k-fold) cross-validation folds (Supplementary Table S5). This resulted in balanced accuracy values generally close to 0.50, indicating that the models predominantly classified participants as non-relapse cases. Discrimination nevertheless varied across models and held-out studies, with fold-specific AUROCs ranging from 0.446 (95% CI 0.376–0.509) for SVM when WYLOW was the held-out study to 0.677 (95% CI 0.534–0.801) for CatBoost when COBRA was held out.

Optimising the classification threshold using Youden’s Index (Secondary Analysis 7) substantially altered the balance between sensitivity and specificity without changing the underlying AUROC (Supplementary Table S5). For example, in Healthlines Depression, MLP balanced accuracy increased from 0.494 to 0.611, with sensitivity increasing from 0.000 to 0.583 and specificity decreasing from 0.988 to 0.640. Similar trade-offs were observed across models and folds. Overall, these findings suggest that the fixed 0.50 threshold provided poor sensitivity, whereas threshold optimisation produced a more balanced trade-off between identifying relapse cases and correctly classifying non-relapse cases (Supplementary Table S5).

#### Secondary analyses: extended predictor set with SMOTE

Secondary Analyses 8 examined the addition of age and employment status to the five-predictor models, resulting in a seven-predictor specification. This analysis additionally applied SMOTE and SelectKBest across all seven internal (k-fold) cross-validation folds, using IterativeImputer.

When adding in employment and age to the models, the MLP again demonstrated the highest overall discrimination (Average AUROC = 0.595 [95% CI: 0.478–0.713]; Average balanced accuracy = 0.562; Supplementary Table S6), achieving the highest average sensitivity (0.367) and reasonable average specificity (0.756). However, again, substantial overlap in the confidence intervals suggested no modelling approach had any substantial advantage over the others. Fold-specific performance results across internal (k-fold) cross-validation iterations are provided in Supplementary Table S7.

Feature selection confirmed PHQ-9 baseline and comorbid anxiety as the most informative predictors, followed by residual symptoms and age. Although employment and RCT intervention showed low mutual information values (MI ≈ 0.00–0.02, where exactly 0 represents independence of two features), they were consistently retained across all folds, suggesting subtle interactions with clinical features. For instance, employment may amplify relapse risk when combined with persistent symptoms or high baseline severity. Detailed fold-level mutual information (MI) scores are reported in Supplementary Table S8. Collectively, these findings indicate that incorporating basic demographic and socioeconomic variables yields modest yet meaningful improvements in discrimination and cross-trial generalisability relative to models based solely on clinical predictors.

#### Sensitivity analysis

A sensitivity analysis was conducted using the same secondary-analysis specification (i.e., adding age and employment to the five core predictors and applying the same SelectKBest approach), but excluding the CASPER Plus trial (which focused on older adults, with complete employment missingness). The results were essentially unchanged. The most consistent predictors remained PHQ-9 baseline, comorbid anxiety, and residual symptoms, while age and employment remained selected in every fold. Full results for the sensitivity analysis are reported in Supplementary Tables S9 and S10, and detailed fold-level mutual information (MI) scores are provided in Supplementary Table S11.

#### GAIN imputation

Using GAIN-imputed data with the expanded predictor set (including age and employment) and including participants from all seven studies (no fold/study excluded), training performance was very high (AUROC: 0.895–1.000), but discrimination in validation and testing was modest. The high training AUROC but modest test AUROC suggests overfitting, meaning the model learned patterns that did not hold in new data. In the test set, CatBoost had the highest AUROC (0.575, 95% CI 0.427–0.684) with balanced accuracy 0.520, alongside sensitivity 0.154 and specificity 0.885. SVM achieved AUROC 0.536 (0.429–0.644) with the highest test sensitivity (0.410). XGBoost had an AUROC of 0.523 (0.416–0.632) with specificity 0.905 and sensitivity 0.128, while MLP was near chance (AUROC 0.510). Full results for the GAIN analyses are provided in Supplementary Table S12.

### Discussion

Relapse after remission from depression remains difficult to predict using routinely available clinical data in primary care. Our previous prognostic model, developed using multilevel logistic regression on the same PREDICTR dataset, achieved modest discrimination (optimism-adjusted C-statistic ≈0.60 (95%CI: 0.55–0.65)) and demonstrated heterogeneous calibration across studies, indicating limited suitability for individualised clinical decision-making.

The present study evaluated whether machine learning algorithms could improve predictive performance while using the same underlying dataset, predictors and internal (k-fold) cross-validation framework. Despite differences in model development, including the use of non-linear learning algorithms, alternative approaches to missing data, class balancing with SMOTE, and model explainability techniques, machine learning models did not demonstrate a meaningful improvement in discrimination compared with the previous regression model. The best-performing machine learning configuration (MLP with simple imputation) achieved a mean AUROC of 0.609 across held-out studies, similar to the optimism-adjusted C-statistic of approximately 0.60 reported for the previous regression model. However, these estimates were obtained using different validation procedures, limiting direct comparability. Furthermore, calibration remained variable across studies, indicating that greater model complexity alone was insufficient to overcome the limitations imposed by the available predictors.

A structured comparison between the present study and our previous regression-based model (Moriarty et al., 2024) is provided in Table 7.

**Table 7.** Structured comparison between Moriarty et al. (2024) and the present machine-learning analysis.

| Domain | Moriarty et al. (2024) | Present machine-learning analysis |
|---|---|---|
| Overall objective | Develop and validate a prognostic model for predicting depression relapse in adults with remitted depression in primary care. | Evaluate whether machine-learning approaches can improve prediction of depression relapse and assess robustness across studies and alternative analytical specifications. |
| Data source | Pooled individual participant data (PREDICTR) from six RCTs and one observational cohort: CADET, CASPER Plus, COBRA, Healthlines Depression, REEACT, REEACT-2 and WYLOW. | Same pooled seven-study individual participant dataset. |
| Sample | 1,244 participants in remission; 261 (21%) experienced relapse. | Same underlying eligible sample, with analysis-specific samples depending on missingness, preprocessing and validation strategy. |
| Outcome | Binary relapse within 6–8 months after remission, defined using PHQ-9 criteria for clinically significant deterioration. | Same binary relapse outcome and prediction period. |
| Primary modelling approach | Multilevel multivariable logistic regression with study-level clustering, followed by shrinkage. | Four machine-learning algorithms: MLP, SVM, CatBoost and XGBoost. |
| Primary predictors | Five predictors: residual depressive symptoms, previous depressive episodes, comorbid anxiety, baseline depression severity and RCT intervention. | Same five predictors in the primary analysis, allowing direct comparison with Moriarty et al. |
| Extended predictors | Exploratory analyses considered age, gender, ethnicity, relationship status, multimorbidity, employment and antidepressant use. Relationship excluded due to missingness; age/employment inconsistently included | Extended seven-predictor analyses added age and employment to the original five predictors, with SelectKBest feature selection. |
| Missing-data approach | Multiple imputation by chained equations, performed separately within each study; 30 imputations were used. | Primary analysis used IterativeImputer; secondary analyses examined SimpleImputer and GAIN as alternative approaches. |
| Class imbalance | No SMOTE-based resampling approach. | Explicitly investigated using SMOTE in several secondary analyses. |
| Feature selection | Predictors were selected a priori based on existing evidence; all primary predictors were forced into the model. | SelectKBest was used for the extended predictor analyses to examine the relative informativeness of predictors. |
| Model optimisation | Logistic-regression model estimation with post-estimation uniform shrinkage to address overfitting. | Models optimised using AUROC, with systematic comparison of preprocessing, thresholding, feature selection and imbalance adjustment. |
| Classification threshold | Focused on predicted relapse probabilities rather than evaluating alternative binary classification thresholds. | Fixed 0.50 threshold in the primary analysis; secondary analyses additionally assessed threshold optimisation using Youden’s Index. |
| Validation | Internal validation using 100 bootstrap samples and assessment of generalisability using internal–external cross-validation (IECV). | Seven-fold leave-one-study-out internal (k-fold) cross-validation for the primary analysis and most secondary analyses; six-study sensitivity analysis; GAIN used a stratified 70/15/15 train–validation–test split. |
| Performance measures | C-statistic, calibration slope and calibration-in-the-large, including study-specific and pooled performance. | AUROC, balanced accuracy, sensitivity, specificity, PPV, NPV, Brier score and calibration where specified. |
| Sensitivity | Not emphasised; focus on overall calibration and<br>discrimination | Sensitivity up to 0.97 in some folds (MLP + SMOTE),<br>highlighting relapse identification potential |
| Discrimination | Pooled C-statistic (AUROC Score) ≈ 0.601 | Mean AUROC 0.501–0.609 across models |
| Interpretability | Coefficients and calibration fully reported | Interpretability via feature selection, IG, LIME and SHAP/MI-based insights |
| Generalisability | Internal–external cross-validation (IECV) showed substantial heterogeneity and inadequate calibration in most studies, although calibration was better in some datasets such as Healthlines Depression. | Similarly demonstrated substantial between-study variation across internal (k-fold) cross-validation folds, indicating limited and heterogeneous cross-study generalisability. |
| Important predictors | Residual symptoms and baseline depression severity were significantly associated with relapse; relationship status emerged in exploratory analysis. | Feature-selection analyses identified baseline PHQ-9 and comorbid anxiety as the most informative predictors, followed by residual symptoms and age; employment and RCT intervention contributed relatively little individually. |
| Conclusion | Regression yielded modest discrimination with limited calibration accuracy | Machine-learning models showed modest discrimination and heterogeneous performance across studies, with no meaningful improvement over the previous regression model. |

N**ote:** *MLP, multilayer perceptron; SVM, support vector machine; AUROC, area under the receiver operating characteristic curve; SMOTE, Synthetic Minority Over-sampling Technique; PHQ-9, Patient Health Questionnaire-9; PPV, positive predictive value; NPV, negative predictive value; GAIN, Generative Adversarial Imputation Networks. The present study extends the prognostic analysis of Moriarty et al. (2024) by applying multiple machine-learning algorithms and systematically evaluating alternative imputation methods, class-imbalance adjustment, threshold optimisation and an extended predictor set.*

Taken together, these findings suggest that the principal limitation is not the statistical modelling technique, but the information contained within the predictor set. Although the machine learning models offered greater flexibility for modelling complex relationships and enabled additional model interpretability analyses, they did not translate into clinically meaningful gains in predictive performance. This finding supports the conclusion that future research should prioritise identifying and collecting additional prognostic factors, rather than relying solely on increasingly sophisticated modelling approaches to improve relapse prediction. Evaluating clinical utility is also key to assess the net benefit of implementing prediction models in practice (Delamain et al., 2026).

#### Findings in the context of previous evidence

Baseline depression severity, residual symptoms at remission, and comorbid anxiety were the most informative predictors in this study, which aligns with our previous findings using an alternative modelling approach (Moriarty et al., 2024). This fits well with the wider literature. Residual symptoms after apparent recovery are repeatedly linked to later relapse, and incomplete remission is a warning sign for poorer course (Buckman et al., 2018; Pintor et al., 2004; Tranter et al., 2002; Wojnarowski et al., 2019). Recent primary care evidence also points to residual depressive symptoms and history of depressive episodes as practical relapse markers in patients who are long term users of antidepressant medications and considering next steps in treatment (Duffy et al., 2024). In clinical terms, this supports careful symptom measurement at baseline and again at remission, rather than relying on a single “recovered” label.

Comorbid anxiety also has consistent evidence as part of relapse risk (Buckman et al., 2018). In older adults with depression, higher anxiety symptoms have been linked to higher recurrence rates and slower recovery, which suggests anxiety can destabilise remission (Andreescu et al., 2007). Even when anxiety does not always appear as an independent predictor, it is often associated with other risks such as sleep disturbance, perceived stress, and ongoing symptoms, which can keep patients closer to a relapse threshold (Duffy et al., 2024).

In our secondary analyses, where we used a data-driven approach to variable selection, age and employment status were retained, despite low standalone mutual information. This finding is plausible in light of evidence that social and economic conditions are related to depression. In a large primary care individual participant meta-analysis, unemployment was strongly associated with poorer depression prognosis after treatment, even after accounting for clinical factors (Buckman et al., 2022). More broadly, unemployment is associated with worse mental health outcomes across many studies, and it can reflect reduced routine, financial strain, and fewer protective social contacts (Paul & Moser, 2009). Age may play a similar contextual role rather than acting as a direct driver; for example, depression in later life can be compounded by physical comorbidity and functional limitation (Comijs et al., 2015). Primary care work on recurrence has also reported age differences in who experiences repeated episodes, although definitions and settings vary across studies (Nuggerud-Galeas et al., 2020). These points support a cautious interpretation: age and employment may play a role in identifying those at risk of relapse, but likely in a complex way which interacts with clinical features. Future data collection and modelling approaches should consider this.

### Strengths and limitations

A key strength of this study is its use of data from six independent UK primary care randomised controlled trials and one observational cohort, enabling internal cross-validation pooling data from different patient populations. We registered an *a priori* protocol, increasing methodological transparency and rigour. Although the sample size was fixed by the available data, comparison with the estimated sample size requirements showed that all training folds met the minimum participant requirements. However, the required number of relapse events was not met in one fold for the primary analysis. Reporting adhered to the TRIPOD+ AI guidelines (see, Supplementary Material), supporting best practices for developing and validating clinical prediction models. A systematic comparison of four ML models and three imputation strategies was undertaken. Our primary predictors were informed by the literature.

However, several limitations must be acknowledged. Despite using multiple trials, the overall dataset was small and demographically homogeneous, limiting the ability to generalise findings. A relatively small number of people included in the dataset had the outcome of interest (relapse), which may also have limited our ability to generate accurate predictions. Most participants were White potentially reducing generalisability. Predictions were limited to a single timepoint (remission), which overlooks dynamic symptom changes that may carry stronger predictive signals (Bzdok & Meyer-Lindenberg, 2018; Lorimer et al., 2021). We used a single imputed dataset for the primary analysis and therefore results are dependent on that imputation. However, overall missingness was at a level that this was unlikely to significantly impact on our conclusions.

High or complete missingness in some variables, such as employment, required imputation and harmonisation across studies, introducing potential bias (Little & Rubin, 2019). We used a single imputation within each fold rather than multiple imputation. As a result, uncertainty in the imputed values was not carried through to the final estimates, and model performance may look more precise than it truly is (Little & Rubin, 2019). The small sample sizes within internal (k-fold) cross-validation folds prevented reliable calibration, restricting the interpretability of predicted probabilities (Van Calster et al., 2019). Although Youden’s Index was used in the secondary analyses to explore the trade-off between sensitivity and specificity, clinically relevant thresholds were not pre-specified. Furthermore, Youden’s Index does not explicitly account for the relative clinical consequences of false-positive and false-negative classifications. Another limitation is that internal (k-fold) cross-validation was applied for model evaluation, which carries a risk of overoptimistic performance due to information leakage. Studies using rigorous external cross-validation designs that evaluate performance in a held-out or prospective (i.e., new study) sample not used for model training typically show lower (and more realistic) performance indices due to model shrinkage (Lees & Delgadillo, 2026). Nevertheless, internal CV was applied in the present study to enable comparisons with our prior pre-registered analysis (Moriarty et al., 2024), and the results in an external cross-validation would likely be even more conservative than the present results.

### Future research

Given our findings, future research should explore the role that alternative data may play in relapse prediction. Incorporating longitudinal data such as repeated PHQ-9 scores or treatment adherence may help capture temporal dynamics and improve predictive accuracy (Cukor et al., 2024). Collecting a wider variety of data would allow for more complex prognostic models to be built, although the feasibility of collecting additional data within primary care settings is questionable. While it seems clear that the lack of predictive performance primarily relates to the information in the available data rather than sample size, having access to larger datasets would open up the possibility of exploring alternative modelling approaches, such as deep learning, which may potentially offer performance advantages (Sun et al., 2017). Prior to implementation, any model that appears promising should first undergo independent external validation in an independent sample not used for model-training, and assessment of clinical utility using decision curve analysis (net benefit), to determine whether its use would improve clinical decision-making compared with alternative strategies (Vickers et al., 2016). If a model with sufficient predictive performance is developed and decision curve analysis demonstrates potential clinical utility, performance metrics should also be evaluated at pre-specified, clinically relevant thresholds, alongside threshold optimisation techniques such as those used in the present study. There is also likely to be a role for more dynamic approaches to prediction and personalisation; for example, feedback-informed therapy (Delgadillo et al., 2018) and symptom trajectory modelling (Prieto-Vila et al., 2024), which have both shown potential.

While individualised risk of relapse remains challenging to ascertain, we should not discount the likely benefit of personalisation in relapse prevention (Breedvelt et al., 2024). Targeting residual symptoms or specific social factors, for example, are likely to be more effective when done on a precision rather than stepped care basis (Bockting et al., 2015). Even in the absence of wholesale intervention re-design, there is evidence that simple approaches such as embedding relapse prevention planning and open access are likely to be feasible and acceptable to stakeholders (Nawaz et al., 2026). New interventions and frameworks to support relapse prevention in primary care are needed, regardless of prognostic model performance. Limited healthcare resources might mean that modifying acute phase depression interventions to optimise longer-term outcomes is a more cost-effective approach to improving longer-term outcomes than novel relapse prevention interventions for delivery during remission (Grey et al., 2025). Novel approaches and interventions should be co-designed in partnership with people with lived experience of depression to guide practice and improve outcomes.

### Conclusion

This study evaluated the ability of a range of machine learning algorithms to predict depression relapse using routinely collected clinical, demographic and socioeconomic data from seven UK primary care studies. Across the analyses conducted, machine learning models showed modest predictive performance and no meaningful improvement over the previous regression-based model developed using the same dataset. Future research should prioritise greater generalisability through the inclusion of more diverse populations, a broader range of predictors with more granular predictor information to improve predictive accuracy and a focus on evaluating clinical utility in practice. In the interim, in the absence of sufficiently accurate prediction, research should focus on developing feasible and scalable personalised relapse prevention strategies for deployment in primary care settings.

### Supporting information

TRIPOD+AI Checklist

Graphical Abstract

## CRediT Author Statement

**KJ:** Conceptualization, Data curation, Formal analysis, Methodology, Software, Visualization, Writing – original draft, Writing – review & editing.

**LWP:** Conceptualization, Data curation, Methodology, Formal analysis, Writing – review & editing.

**LA:** Methodology, Formal analysis, Writing – review & editing.

**RDR:** Methodology, Formal analysis, Writing – review & editing.

**KIES:** Methodology, Formal analysis, Writing – review & editing.

**EM:** Data curation; Writing – review & editing.

**CCG:** Conceptualization, Funding acquisition, Writing – review & editing.

**SG:** Conceptualization, Funding acquisition, Investigation, Resources, Writing – review & editing.

**SA:** Conceptualization, Funding acquisition, Writing – review & editing.

**DM:** Conceptualization, Funding acquisition, Writing – review & editing.

**JEJB:** Methodology, Formal analysis, Writing – review & editing.

**JD:** Investigation, Resources, Writing – review & editing.

**DAR:** Investigation, Resources, Writing – review & editing.

**CS:** Investigation, Resources, Writing – review & editing.

**ASM:** Conceptualization, Funding acquisition, Data curation, Formal analysis, Methodology, Project administration, Supervision, Validation, Writing – original draft, Writing – review & editing.

All authors contributed to the study plan, reviewed and approved the final manuscript, and agreed to be accountable for their contributions. ASM is the guarantor of the study.

## Funding

The PREDICTR dataset was formed as part of an independent research study supported by the National Institute for Health Research (NIHR Doctoral Research Fellowship, Dr Andrew Moriarty, DRF-2018-11-ST2-044). ASM is a current NIHR Clinical Lecturer (CL-2023-03-001). LA, KIES, and RDR are funded by the National Institute for Health and Care Research (NIHR) Biomedical Research Centre: Birmingham. The views expressed in this publication are those of the author(s) and not necessarily those of the NHS, the National Institute for Health Research or the Department of Health and Social Care. Professor Chew-Graham is part-funded by NIHR MHRG at Keele University (**NIHR503483)**

## Declaration of Conflicts of Interest

The authors declare no conflicts of interest.

## Data Availability Statement

The data and analysis code supporting the findings of this study are available through the Open Science Framework (OSF) and GitHub upon reasonable request from the corresponding author. The full grid specification and implementation are available in the code repository (https://github.com/pwd529/PREDICTR-Relapse-Prediction-ML).

## Declaration of Generative AI and AI-Assisted Technologies

During the preparation of this work, the author used *LanguageTool* to check grammar and improve language clarity. After using this tool, the author reviewed and edited the content as needed and took full responsibility for the content of the published article.

## Acknowledgement

We would like to thank the patient advisory group without whose contributions to the original work, this analysis would not have been possible.

## Notes

### Competing Interest Statement

The authors have declared no competing interest.

### Clinical Protocols

https://osf.io/qhxu6/

## References

Andreescu, C., Lenze, E. J., Dew, M. A., Begley, A. E., Mulsant, B. H., Dombrovski, A. Y., Pollock, B. G., Stack, J., Miller, M. D., & Reynolds, C. F. (2007). Effect of comorbid anxiety on treatment response and relapse risk in late-life depression: controlled study. The British Journal of Psychiatry: The Journal of Mental Science, 190, 344–349. 10.1192/bjp.bp.106.027169

Beshai, S., Dobson, K. S., Bockting, C. L. H., & Quigley, L. (2011). Relapse and recurrence prevention in depression: Current research and future prospects. Clinical Psychology Review, 31(8), 1349–1360. 10.1016/j.cpr.2011.09.003

Bockting, C. L., Hollon, S. D., Jarrett, R. B., Kuyken, W., & Dobson, K. (2015). A lifetime approach to major depressive disorder: The contributions of psychological interventions in preventing relapse and recurrence. Clinical Psychology Review, 41, 16–26. 10.1016/j.cpr.2015.02.003

Boettiger, C. (2015). An introduction to Docker for reproducible research. ACM SIGOPS Operating Systems Review, 49(1), 71–79. 10.1145/2723872.2723882

Breedvelt, J. J. F., Karyotaki, E., Warren, F. C., Brouwer, M. E., Jermann, F., Hollandare, F., Klein, N., de Jonge, M., Klein, D. N., Farb, N., Segal, Z., Biesheuvel Leliefeld, K. E. M., Jarrett, R., Vittengl, J., Thase, M., Ma, H., Kuyken, W., Shallcross, A. J., van Heeringen, C.,… Bockting, C. L. (2024). An individual participant data meta-analysis of psychological interventions for preventing depression relapse. Nature Mental Health, 2(2), 154–163. 10.1038/s44220-023-00178-x

Buckman, J. E. J., Saunders, R., Stott, J., Cohen, Z. D., Arundell, L.-L., Eley, T. C., Hollon, S. D., Kendrick, T., Ambler, G., Watkins, E., Gilbody, S., Kessler, D., Wiles, N., Richards, D., Brabyn, S., Littlewood, E., DeRubeis, R. J., Lewis, G., & Pilling, S. (2022). Socioeconomic Indicators of Treatment Prognosis for Adults With Depression: A Systematic Review and Individual Patient Data Meta-analysis. JAMA Psychiatry, 79(5), 406–416. 10.1001/jamapsychiatry.2022.0100

Buckman, J. E. J., Underwood, A., Clarke, K., Saunders, R., Hollon, S. D., Fearon, P., & Pilling, S. (2018). Risk factors for relapse and recurrence of depression in adults and how they operate: A four-phase systematic review and meta-synthesis. Clinical Psychology Review, 64, 13–38. 10.1016/j.cpr.2018.07.005

Bzdok, D., & Meyer-Lindenberg, A. (2018). Machine Learning for Precision Psychiatry: Opportunities and Challenges. Biological Psychiatry: Cognitive Neuroscience and Neuroimaging, 3(3), 223–230. 10.1016/j.bpsc.2017.11.007

Chawla, N. V, Bowyer, K. W., Hall, L. O., & Kegelmeyer, W. P. (2002). SMOTE: synthetic minority over-sampling technique. J. Artif. Int. Res., 16(1), 321–357. https://dl.acm.org/doi/10.5555/1622407.1622416

Christodoulou, E., Ma, J., Collins, G. S., Steyerberg, E. W., Verbakel, J. Y., & Van Calster, B. (2019). A systematic review shows no performance benefit of machine learning over logistic regression for clinical prediction models. Journal of Clinical Epidemiology, 110, 12–22. 10.1016/j.jclinepi.2019.02.004

Collins, G. S., Moons, K. G. M., Dhiman, P., Riley, R. D., Beam, A. L., Van Calster, B., Ghassemi, M., Liu, X., Reitsma, J. B., van Smeden, M., Boulesteix, A.-L., Camaradou, J. C., Celi, L. A., Denaxas, S., Denniston, A. K., Glocker, B., Golub, R. M., Harvey, H., Heinze, G.,… Logullo, P. (2024). TRIPOD+AI statement: updated guidance for reporting clinical prediction models that use regression or machine learning methods. BMJ, 385. 10.1136/bmj-2023-078378

Collins, G. S., Reitsma, J. B., Altman, D. G., & Moons, K. G. M. (2015). Transparent Reporting of a Multivariable Prediction Model for Individual Prognosis Or Diagnosis (TRIPOD): the TRIPOD statement. Journal of Clinical Epidemiology, 68(2), 112–121. 10.1016/j.jclinepi.2014.11.010

Comijs, H. C., Nieuwesteeg, J., Kok, R., van Marwijk, H. W., van der Mast, R. C., Naarding, P., Voshaar, R. C. O., Verhaak, P., de Waal, M. W. M., & Stek, M. L. (2015). The two-year course of late-life depression; results from the Netherlands study of depression in older persons. BMC Psychiatry, 15(1), 20. 10.1186/s12888-015-0401-5

Cuijpers, P., Quero, S., Dowrick, C., & Arroll, B. (2019). Psychological Treatment of Depression in Primary Care: Recent Developments. Current Psychiatry Reports, 21(12), 129. 10.1007/s11920-019-1117-x

Cukor, J., Xu, Z., Vekaria, V., Wang, F., Olfson, M., Banerjee, S., Simon, G., Alexopoulos, G., & Pathak, J. (2024). Longitudinal trajectories of symptom change during antidepressant treatment among managed care patients with depression and anxiety. Npj Mental Health Research, 3(1), 58. 10.1038/s44184-024-00104-8

Dash, C. S. K., Behera, A. K., Dehuri, S., & Ghosh, A. (2023). An outliers detection and elimination framework in classification task of data mining. Decision Analytics Journal, 6, 100164. 10.1016/j.dajour.2023.100164

Delamain, H., Dolby, L., Partington, H., Chu, C. K., Suh, J. W., Leibowitz, J., Pilling, S., Saunders, R., & Buckman, J. E. J. (2026). Prediction in routine care: a naturalistic comparison of clinicians and a machine learning model for patients receiving treatment for generalised anxiety disorder. Psychotherapy Research, 1–13. 10.1080/10503307.2026.2715402

Delgadillo, J., de Jong, K., Lucock, M., Lutz, W., Rubel, J., Gilbody, S., Ali, S., Aguirre, E., Appleton, M., Nevin, J., O’Hayon, H., Patel, U., Sainty, A., Spencer, P., & McMillan, D. (2018). Feedback-informed treatment versus usual psychological treatment for depression and anxiety: a multisite, open-label, cluster randomised controlled trial. The Lancet. Psychiatry, 5(7), 564–572. 10.1016/S2215-0366(18)30162-7

Dhiman, P., Ma, J., Andaur Navarro, C. L., Speich, B., Bullock, G., Damen, J. A. A., Hooft, L., Kirtley, S., Riley, R. D., Van Calster, B., Moons, K. G. M., & Collins, G. S. (2022). Methodological conduct of prognostic prediction models developed using machine learning in oncology: a systematic review. BMC Medical Research Methodology, 22(1), 101. 10.1186/s12874-022-01577-x

Di Florio, A., Gordon-Smith, K., Forty, L., Kosorok, M. R., Fraser, C., Perry, A., Bethell, A., Craddock, N., Jones, L., & Jones, I. (2018). Stratification of the risk of bipolar disorder recurrences in pregnancy and postpartum. The British Journal of Psychiatry, 213(3), 542–547. 10.1192/bjp.2018.92

Dionisie, V., Puiu, M. G., Manea, M., & Pacearcă, I. A. (2023). Predictors of Changes in Quality of Life of Patients with Major Depressive Disorder-A Prospective Naturalistic 3-Month Follow-Up Study. Journal of Clinical Medicine, 12(14). 10.3390/jcm12144628

Dong, W., Fong, D. Y. T., Yoon, J., Wan, E. Y. F., Bedford, L. E., Tang, E. H. M., & Lam, C. L. K. (2021). Generative adversarial networks for imputing missing data for big data clinical research. BMC Medical Research Methodology, 21(1), 78. 10.1186/s12874-021-01272-3

Duffy, L., Lewis, G., Marston, L., Kendrick, T., Kessler, D., Moore, M., Wiles, N., & Lewis, G. (2024). Clinical factors associated with relapse in depression in a sample of UK primary care patients who have been on long-term antidepressant treatment. Psychological Medicine, 54(5), 951–961. 10.1017/S0033291723002659

Gauthier, G., Mucha, L., Shi, S., & Guerin, A. (2019). Economic burden of relapse/recurrence in patients with major depressive disorder. Journal of Drug Assessment, 8, 97–103. https://api.semanticscholar.org/CorpusID:155932032

Ghosh, S., Dasgupta, A., & Swetapadma, A. (2019). A Study on Support Vector Machine based Linear and Non-Linear Pattern Classification. 2019 International Conference on Intelligent Sustainable Systems (ICISS), 24–28. 10.1109/ISS1.2019.8908018

Grey, G., de Andrade, J. E., Barnett, P., Saunders, R., Krebs, G., Lewis, G., Pilling, S., Lloyd-Briscoe, S., Li, S., Pugh, D., Hollon, S. D., Shafran, R., & Buckman, J. E. J. (2025). The efficacy of acute-phase psychological therapies for depression in preventing depressive relapse posttreatment: A systematic review and meta-analysis. Clinical Psychology: Science and Practice. Advance online publication. 10.1037/cps0000307

Hancock, J. T., & Khoshgoftaar, T. M. (2020). CatBoost for big data: an interdisciplinary review. Journal of Big Data, 7(1), 94. 10.1186/s40537-020-00369-8

Hochreiter, S., & Schmidhuber, J. (1997). Long Short-Term Memory. Neural Computation, 9(8), 1735–1780. 10.1162/neco.1997.9.8.1735

Kessler, R. C., McGonagle, K. A., Zhao, S., Nelson, C. B., Hughes, M., Eshleman, S., Wittchen, H.-U., & Kendler, K. S. (1994). Lifetime and 12-Month Prevalence of DSM-III-R Psychiatric Disorders in the United States: Results From the National Comorbidity Survey. Archives of General Psychiatry, 51(1), 8–19. 10.1001/archpsyc.1994.03950010008002

Kour, H., & Gupta, M. K. (2022). An hybrid deep learning approach for depression prediction from user tweets using feature-rich CNN and bi-directional LSTM. Multimedia Tools and Applications, 81(17), 23649–23685. 10.1007/s11042-022-12648-y

Kroenke, K., Spitzer, R. L., & Williams, J. B. (2001). The PHQ-9: validity of a brief depression severity measure. Journal of General Internal Medicine, 16(9), 606–613. 10.1046/j.1525-1497.2001.016009606.x

Lees, J., & Delgadillo, J. (2026). Predicting depression treatment outcomes for cognitive behavioural therapy using machine learning: A systematic review and meta-analysis. Behaviour Research and Therapy, 201, 105024. 10.1016/j.brat.2026.105024

Little, R., & Rubin, D. (2019). Statistical Analysis with Missing Data, Third Edition. 10.1002/9781119482260

Liu, M., Li, S., Yuan, H., Ong, M. E. H., Ning, Y., Xie, F., Saffari, S. E., Shang, Y., Volovici, V., Chakraborty, B., & Liu, N. (2023). Handling missing values in healthcare data: A systematic review of deep learning-based imputation techniques. Artificial Intelligence in Medicine, 142, 102587. 10.1016/j.artmed.2023.102587

Lorimer, B., Delgadillo, J., Kellett, S., & Lawrence, J. (2021). Dynamic prediction and identification of cases at risk of relapse following completion of low-intensity cognitive behavioural therapy. Psychotherapy Research: Journal of the Society for Psychotherapy Research, 31(1), 19–32. 10.1080/10503307.2020.1733127

Miotto, R., Wang, F., Wang, S., Jiang, X., & Dudley, J. T. (2018). Deep learning for healthcare: review, opportunities and challenges. Briefings in Bioinformatics, 19(6), 1236–1246. 10.1093/bib/bbx044

Mitchell, M., Wu, S., Zaldivar, A., Barnes, P., Vasserman, L., Hutchinson, B., Spitzer, E., Raji, I. D., & Gebru, T. (2019). Model Cards for Model Reporting (pp. 220–229). ACM. 10.1145/3287560.3287596

Moriarty, A. S., Meader, N., Snell, K. I. E., Riley, R. D., Paton, L. W., Dawson, S., Hendon, J., Chew-Graham, C. A., Gilbody, S., Churchill, R., Phillips, R. S., Ali, S., & McMillan, D. (2022). Predicting relapse or recurrence of depression: systematic review of prognostic models. The British Journal of Psychiatry, 221(2), 448–458. 10.1192/bjp.2021.218

Moriarty, A. S., Paton, L. W., Snell, K. I. E., Archer, L., Riley, R. D., Buckman, J. E. J., Chew Graham, C. A., Gilbody, S., Ali, S., Pilling, S., Meader, N., Phillips, B., Coventry, P. A., Delgadillo, J., Richards, D. A., Salisbury, C., & McMillan, D. (2024). Development and validation of a prognostic model to predict relapse in adults with remitted depression in primary care: secondary analysis of pooled individual participant data from multiple studies. BMJ Mental Health, 27(1). 10.1136/bmjment-2024-301226

Nawaz, S., Bee, P., & Faija, C. (2026). Sustaining Recovery After Low-Intensity Treatment for Anxiety and Depression in NHS Talking Therapies: A Multiphase Participatory and Consensus-Building Study of Stakeholder Priorities and Recommendations. Depression and Anxiety, 2026, 9916526. 10.1155/da/9916526

Nuggerud-Galeas, S., Oliván Blázquez, B., Perez Yus, M. C., Valle-Salazar, B., Aguilar-Latorre, A., & Magallón Botaya, R. (2020). Factors Associated With Depressive Episode Recurrences in Primary Care: A Retrospective, Descriptive Study. Frontiers in Psychology, 11, 1230. 10.3389/fpsyg.2020.01230

Orozco Morales, N., Valderrama García, L., Martínez, J. S., & Rincón Guío, C. (2025). Mutual information-driven feature selection for Saber Pro test analysis: identifying key socioeconomic and academic predictors of student performance. Encuentro Internacional de Educación En Ingeniería, SE-Educación en ingeniería. 10.26507/paper.4775

Ostovar, A., Davari, D. D., & Dzikuć, M. (2025). Determinants of Design with Multilayer Perceptron Neural Networks: A Comparison with Logistic Regression. In Sustainability (Vol. 17, Issue 6, p. 2611). 10.3390/su17062611

Paul, K. I., & Moser, K. (2009). Unemployment impairs mental health: Meta-analyses. Journal of Vocational Behavior, 74(3), 264–282. 10.1016/j.jvb.2009.01.001

Pintor, L., Torres, X., Navarro, V., Matrai, S., & Gastó, C. (2004). Is the type of remission after a major depressive episode an important risk factor to relapses in a 4-year follow up? Journal of Affective Disorders, 82(2), 291–296. 10.1016/j.jad.2003.11.008

Ponce-Bobadilla, A. V., Schmitt, V., Maier, C. S., Mensing, S., & Stodtmann, S. (2024). Practical guide to SHAP analysis: Explaining supervised machine learning model predictions in drug development. Clinical and Translational Science, 17(11), e70056. 10.1111/cts.70056

Prieto-Vila, M., González-Blanch, C., Saunders, R., Buckman, J. E. J., Muñoz-Navarro, R., Esteller Collado, G., Barrio-Martínez, S., Moriana, J. A., Ruiz-Rodríguez, P., Carpallo-González, M., & Cano-Vindel, A. (2024). Long-term depressive symptoms trajectories following CBT delivered in primary care compared to usual treatment. Psychological Medicine, 54(16), 4918–4927. 10.1017/S0033291724002976

Python Software Foundation. (2024). Python (Version 3.13.0) [Computer software]. https://www.python.org/downloads/release/python-3130/

Ribeiro, M. T., Singh, S., & Guestrin, C. (2016). “Why Should I Trust You?”: Explaining the Predictions of Any Classifier. https://arxiv.org/abs/1602.04938

Riley, R. D., Ensor, J., Snell, K. I. E., Harrell, F. E., Martin, G. P., Reitsma, J. B., Moons, K. G. M., Collins, G., & van Smeden, M. (2020). Calculating the sample size required for developing a clinical prediction model. BMJ, 368. 10.1136/bmj.m441

Riley, R. D., Snell, K. I. E., Ensor, J., Burke, D. L., Harrell Jr, F. E., Moons, K. G. M., & Collins, G. S. (2019). Minimum sample size for developing a multivariable prediction model: PART II - binary and time-to-event outcomes. Statistics in Medicine, 38(7), 1276–1296. 10.1002/sim.7992

Saito, T., & Rehmsmeier, M. (2015). The Precision-Recall Plot Is More Informative than the ROC Plot When Evaluating Binary Classifiers on Imbalanced Datasets. PLOS ONE, 10(3), e0118432. 10.1371/journal.pone.0118432

Salvini, R., da Silva Dias, R., Lafer, B., & Dutra, I. (2015). A Multi-Relational Model for Depression Relapse in Patients with Bipolar Disorder. Studies in Health Technology and Informatics, 216, 741–745. https://ebooks.iospress.nl/publication/40308

Shatte, A. B. R., Hutchinson, D. M., & Teague, S. J. (2019). Machine learning in mental health: a scoping review of methods and applications. Psychological Medicine, 49(9), 1426–1448. 10.1017/S0033291719000151

Sun, C., Shrivastava, A., Singh, S., & Gupta, A. (2017). Revisiting unreasonable effectiveness of data in deep learning era. Proceedings of the IEEE International Conference on Computer Vision, 843–852. https://ieeexplore.ieee.org/document/8237359

Sundararajan, M., Taly, A., & Yan, Q. (2017). Axiomatic Attribution for Deep Networks. https://arxiv.org/abs/1703.01365

Tranter, R., O’Donovan, C., Chandarana, P., & Kennedy, S. (2002). Prevalence and outcome of partial remission in depression. Journal of Psychiatry & Neuroscience: JPN, 27(4), 241–247. https://pubmed.ncbi.nlm.nih.gov/12174733/

Vairavan, S., Rashidisabet, H., Li, Q. S., Ness, S., Morrison, R. L., Soares, C. N., Uher, R., Frey, B. N., Lam, R. W., Kennedy, S. H., Trivedi, M., Drevets, W. C., & Narayan, V. A. (2023). Personalized relapse prediction in patients with major depressive disorder using digital biomarkers. Scientific Reports, 13(1), 18596. 10.1038/s41598-023-44592-8

Van Calster, B., McLernon, D. J., van Smeden, M., Wynants, L., & Steyerberg, E. W. (2019). Calibration: The Achilles heel of predictive analytics. BMC Medicine, 17, 230. 10.1186/s12916-019-1466-7

Vickers, A. J., Van Calster, B., & Steyerberg, E. W. (2016). Net benefit approaches to the evaluation of prediction models, molecular markers, and diagnostic tests. BMJ, 352, i6. 10.1136/bmj.i6

Vinutha, H. P., Poornima, B., & Sagar, B. M. (2018). Detection of Outliers Using Interquartile Range Technique from Intrusion Dataset BT - Information and Decision Sciences (S. C. Satapathy, J. M. R. S. Tavares, V. Bhateja, & J. R. Mohanty (eds.); pp. 511–518). Springer Singapore. 10.1007/978-981-10-7563-6_53

Vittengl, J. R., Clark, L. A., Dunn, T. W., & Jarrett, R. B. (2007). Reducing relapse and recurrence in unipolar depression: a comparative meta-analysis of cognitive-behavioral therapy’s effects. Journal of Consulting and Clinical Psychology, 75(3), 475–488. 10.1037/0022-006X.75.3.475

Wojnarowski, C., Firth, N., Finegan, M., & Delgadillo, J. (2019). Predictors of depression relapse and recurrence after cognitive behavioural therapy: a systematic review and meta-analysis. Behavioural and Cognitive Psychotherapy, 47(5), 514–529. 10.1017/S1352465819000080

World Health Organization. (2019). Depression. https://www.who.int/health-topics/depression#tab=tab_2

Yasin, S., Othmani, A., Raza, I., & Hussain, S. A. (2023). Machine learning based approaches for clinical and non-clinical depression recognition and depression relapse prediction using audiovisual and EEG modalities: A comprehensive review. Computers in Biology and Medicine, 159, 106741. 10.1016/j.compbiomed.2023.106741

Yoon, J., Jordon, J., & van der Schaar, M. (2018). GAIN: Missing Data Imputation using Generative Adversarial Nets. In J. Dy & A. Krause (Eds.), Proceedings of the 35th International Conference on Machine Learning (Vol. 80, pp. 5689–5698). PMLR. https://proceedings.mlr.press/v80/yoon18a.html

Youden, W. J. (1950). Index for rating diagnostic tests. Cancer, 3(1), 32–35. 10.1002/1097-0142(1950)3:1<32::AID-CNCR2820030106>3.0.CO;2-3

Zhou, L., Zhu, Q., Chen, Q., Wang, P., & Huang, H. (2025). Predicting hospital outpatient volume using XGBoost: a machine learning approach. Scientific Reports, 15(1), 17028. 10.1038/s41598-025-01265-y

