## Supplementary Online Materials for "Machine learning does not outperform logistic regression in predicting relapse of depression in individual participant data: a comparative prognostic modelling study"

**Note on Cross-Validation Terminology**

Following discussion and agreement among the authors, all instances of internal–external cross-validation (IECV) were replaced with internal (k-fold) cross-validation throughout the manuscript.

This terminology was adopted to ensure consistency and to clarify the validation procedure, in which folds were defined at the study level. In each iteration, six studies were used for model development and the remaining study was held out for testing.

The term IECV was not considered technically incorrect; rather, the terminology was standardised following the authors' agreement. This change is terminological only and does not affect the underlying analytical procedures, model performance estimates, or study conclusions.

Note: The code files, directory names and documentation may retain the original abbreviation IECV. These refer to the same study-held-out cross-validation procedure described in the manuscript ***as internal (k-fold) cross-validation***.

### Table S1. Final selected hyperparameters across internal (k-fold) cross-validation folds

Final hyperparameters selected via nested grid search for each machine learning model in the primary Analysis. Each fold corresponds to one held-out study in the internal (k-fold) cross-validation procedure. Hyperparameters were selected using training data only within each fold.

| Analysis type | Model | RCT (Fold) | Selected Parameter |
| --- | --- | --- | --- |
| Primary Analysis | MLP | CADET | {'Hidden units': 32, 'Dropout rate': 0.2,  'Learning rate': 0.01} |
|  |  | CASPER Plus | {'Hidden units': 32, 'Dropout rate': 0.2,  'Learning rate': 0.01} |
|  |  | COBRA | {'Hidden units': 32, 'Dropout rate': 0.2,  'Learning rate': 0.01} |
|  |  | Healthlines Depression | {'Hidden units': 32, 'Dropout rate': 0.2,  'Learning rate': 0.01} |
|  |  | REEACT | {'Hidden units': 16, 'Dropout rate': 0.2,  'Learning rate': 0.01} |
|  |  | REEACT-2 | {'Hidden units': 32, 'Dropout rate': 0.2,  'Learning rate': 0.01} |
|  |  | WYLOW | {'Hidden units': 32, 'Dropout rate': 0.2,  'Learning rate': 0.01} |
|  | SVM | CADET | {'Regularization (C)': 10, 'Kernel coefficient  (gamma)': 'scale'} |
|  |  | CASPER Plus | {'Regularization (C)': 10, 'Kernel coefficient  (gamma)': 'scale'} |
|  |  | COBRA | {'Regularization (C)': 10, 'Kernel coefficient  (gamma)': 'scale'} |
|  |  | Healthlines Depression | {'Regularization (C)': 10, 'Kernel coefficient  (gamma)': 'scale'} |
|  |  | REEACT | {'Regularization (C)': 10, 'Kernel coefficient  (gamma)': 'scale'} |
|  |  | REEACT-2 | {'Regularization (C)': 10, 'Kernel coefficient  (gamma)': 'scale'} |
|  |  | WYLOW | {'Regularization (C)': 10, 'Kernel coefficient  (gamma)': 'scale'} |
|  | CatBoost | CADET | {'Learning rate': 0.1, 'Maximum tree depth': 5,  'Number of trees (estimators)': 100} |
|  |  | CASPER Plus | {'Learning rate': 0.1, 'Maximum tree depth': 5,  'Number of trees (estimators)': 100} |
|  |  | COBRA | {'Learning rate': 0.1, 'Maximum tree depth': 5,  'Number of trees (estimators)': 100} |
|  |  | Healthlines Depression | {'Learning rate': 0.1, 'Maximum tree depth': 5,  'Number of trees (estimators)': 100} |
|  |  | REEACT | {'Learning rate': 0.1, 'Maximum tree depth': 5,  'Number of trees (estimators)': 100} |
|  |  | REEACT-2 | {'Learning rate': 0.1, 'Maximum tree depth': 5,  'Number of trees (estimators)': 100} |
|  |  | WYLOW | {'Learning rate': 0.1, 'Maximum tree depth': 5,  'Number of trees (estimators)': 100} |
|  | XGBoost | CADET | {'Tree depth': 6, 'Number of iterations': 200,  'Learning rate': 0.1} |
|  |  | CASPER Plus | {'Tree depth': 6, 'Number of iterations': 200,  'Learning rate': 0.1} |
|  |  | COBRA | {'Tree depth': 6, 'Number of iterations': 200,  'Learning rate': 0.1} |
|  |  | Healthlines Depression | {'Tree depth': 6, 'Number of iterations': 200,  'Learning rate': 0.1} |
|  |  | REEACT | {'Tree depth': 6, 'Number of iterations': 200,  'Learning rate': 0.1} |
|  |  | REEACT-2 | {'Tree depth': 6, 'Number of iterations': 200,  'Learning rate': 0.1} |
|  |  | WYLOW | {'Tree depth': 6, 'Number of iterations': 200,  'Learning rate': 0.1} |

### Figure S1. LIME explanations across internal (k-fold) cross-validation folds for the MLP model with SimpleImputer (Secondary Analyses 1).

Local Interpretable Model-agnostic Explanations (LIME) for the best-performing overall model configuration (MLP + SimpleImputer; fixed classification threshold = 0.50; no class-imbalance adjustment; five predictors) across the seven internal (k-fold) cross-validation folds. Each panel presents a local explanation for a single individual from the corresponding held-out test study, showing the direction and magnitude of each predictor’s contribution to the model prediction. Positive contributions are shown in green and negative contributions in red. Predictor effects varied across folds, reflecting heterogeneity in how the model combined baseline PHQ-9 score, residual depressive symptoms, previous depressive episodes, comorbid anxiety, and RCT intervention across study populations.

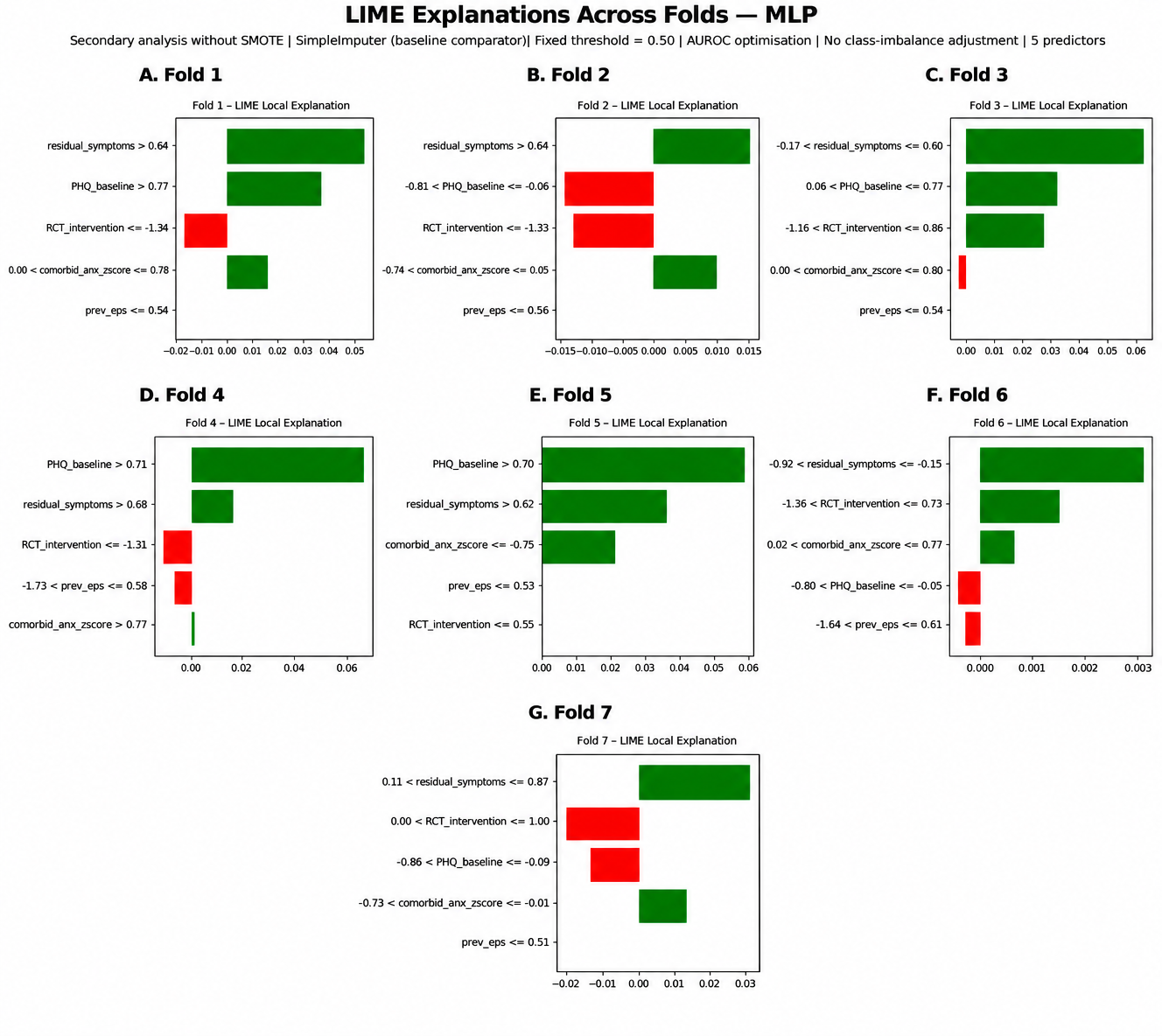

### Figure S2. SHAP explanations across internal (k-fold) cross-validation folds for the MLP model with SimpleImputer (Secondary Analyses 1).

SHapley Additive exPlanations (SHAP) showing fold-wise feature effects for the best-performing overall model configuration (MLP + SimpleImputer; fixed classification threshold = 0.50; no class-imbalance adjustment; five predictors) across the seven internal (k-fold) cross-validation folds. Each panel displays the distribution of SHAP values for the most influential features within the corresponding held-out study, illustrating the direction and magnitude of their contributions to model predictions. Points represent individual observations, with colour indicating the relative feature value. Baseline PHQ-9 score and residual depressive symptoms showed prominent contributions across folds, although their direction and magnitude varied between held-out studies, reflecting between-study heterogeneity in predictor effects.

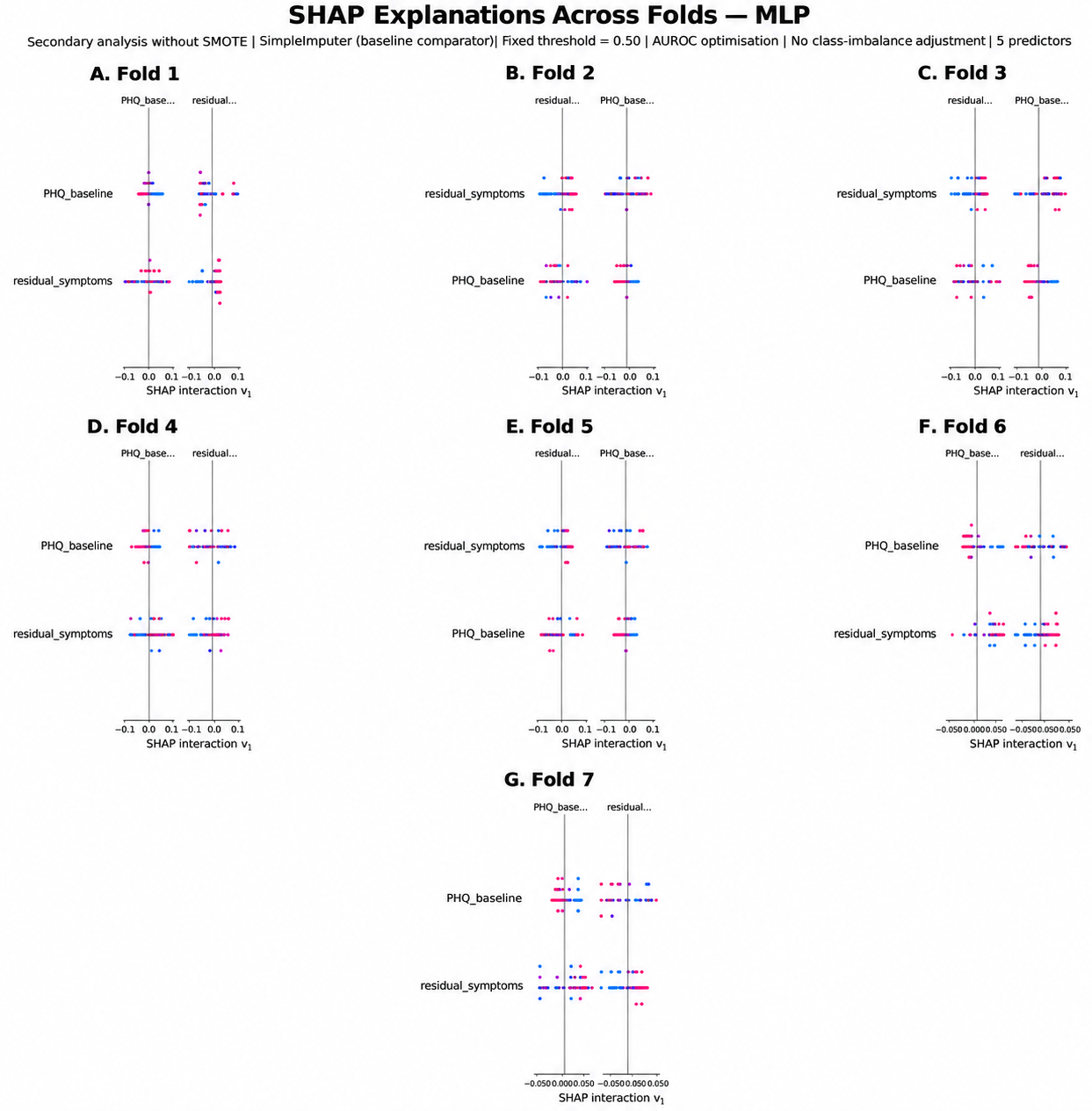

### Table S2. Average internal (k-fold) cross-validation performance in the primary analysis

Values represent mean test performance across seven-fold internal (k-fold) cross-validation. AUROC = area under the receiver operating characteristic curve; CI = 95% confidence interval. Simple imputation: continuous variables were imputed using the mean and categorical variables using the mode (SimpleImputer, scikit-learn). Iterative imputation: multivariable imputation using chained equations implemented with IterativeImputer; Bayesian ridge regression was used for continuous variables and logistic regression for binary variables. Imputation models were fitted within training folds and applied to held-out test data to prevent data leakage.

| Model | Imputation | Test AUROC (95% CI) | Test Balanced Accuracy (95% CI) | Test Sensitivity (95% CI) | Test Specificity (95% CI) |
| --- | --- | --- | --- | --- | --- |
| MLP | Simple Imputer | 0.598 (0.485 – 0.711) | 0.549 (0.459 – 0.639) | 0.470 (0.307 – 0.630) | 0.627 (0.552 – 0.699) |
|  | Iterative imputation | 0.545 (0.424 – 0.663) | 0.517 (0.416 – 0.617) | 0.434 (0.255 – 0.617) | 0.600 (0.517 – 0.681) |
| SVM | Simple Imputer | 0.527 (0.407 – 0.646) | 0.517 (0.419 – 0.615) | 0.373 (0.199 – 0.549) | 0.661 (0.578 – 0.737) |
|  | Iterative imputation | 0.546 (0.424 – 0.664) | 0.522 (0.419 – 0.622) | 0.480 (0.301 – 0.662) | 0.564 (0.481 – 0.647) |
| CatBoost | Simple Imputer | 0.519 (0.405 – 0.633) | 0.505 (0.443 – 0.578) | 0.130 (0.014 – 0.266) | 0.880 (0.827 – 0.926) |
|  | Iterative imputation | 0.530 (0.415 – 0.640) | 0.495 (0.432 – 0.568) | 0.127 (0.022 – 0.261) | 0.864 (0.805 – 0.916) |
| XGBoost | Simple Imputer | 0.532 (0.419 – 0.644) | 0.501 (0.432 – 0.577) | 0.169 (0.049 – 0.309) | 0.832 (0.770 – 0.889) |
|  | Iterative imputation | 0.535 (0.419 – 0.648) | 0.511 (0.437 – 0.592) | 0.186 (0.053 – 0.335) | 0.836 (0.773 – 0.893) |

### Table S3. Performance by study in seven-fold internal (k-fold) cross-validation (Secondary Analyses 2 and 5)

Notes: Each row represents performance when the named study was held out as the test set in internal (k-fold) cross-validation. AUROC = area under the receiver operating characteristic curve. CI = 95% confidence interval. Simple imputation: continuous variables were imputed using the mean and categorical variables using the mode (SimpleImputer, scikit-learn). Iterative imputation: multivariable imputation using chained equations implemented with IterativeImputer; Bayesian ridge regression was used for continuous variables and logistic regression for binary variables. Imputation models were fitted within training folds and applied to held-out test data to prevent data leakage

| RCT (Fold) | Model | Imputation | Train AUROC | Test AUROC (95% CI) | Test Balanced Accuracy (95% CI) | Test Sensitivity (95% CI) | Test Specifity (95% CI) |
| --- | --- | --- | --- | --- | --- | --- | --- |
| CADET | MLP | Simple Imputer | 0.643 | 0.456 (0.348 – 0.563) | 0.485 (0.392 – 0.582) | 0.344 (0.185 – 0.522) | 0.627 (0.540 – 0.711) |
|  |  | Iterative imputer | 0.766 | 0.454 (0.336 – 0.562) | 0.488 (0.391 – 0.585) | 0.500 (0.333 – 0.667) | 0.476 (0.388 – 0.565) |
|  | SVM | Simple Imputer | 0.915 | 0.455 (0.339 – 0.568) | 0.427 (0.345 – 0.517) | 0.219 (0.083 – 0.379) | 0.635 (0.547 – 0.723) |
|  |  | Iterative imputer | 0.771 | 0.435 (0.314 – 0.552) | 0.422 (0.321 – 0.521) | 0.375 (0.208 – 0.559) | 0.468 (0.381 – 0.556) |
|  | CatBoost | Simple Imputer | 0.956 | 0.414 (0.310 – 0.522) | 0.436 (0.373 – 0.507) | 0.125 (0.029 – 0.250) | 0.746 (0.667 – 0.821) |
|  |  | Iterative imputer | 0.99 | 0.439 (0.329 – 0.544) | 0.459 (0.392 – 0.536) | 0.156 (0.045 – 0.292) | 0.762 (0.688 – 0.833) |
|  | XGBoost | Simple Imputer | 0.946 | 0.425 (0.324 – 0.526) | 0.439 (0.372 – 0.515) | 0.156 (0.038 – 0.293) | 0.722 (0.641 – 0.797) |
|  |  | Iterative imputer | 0.97 | 0.453 (0.346 – 0.566) | 0.467 (0.386 – 0.555) | 0.219 (0.080 – 0.371) | 0.714 (0.636 – 0.790) |
| CASPER Plus | MLP | Simple Imputer | 0.688 | 0.576 (0.442 – 0.706) | 0.561 (0.451 – 0.676) | 0.464 (0.273 – 0.654) | 0.658 (0.542 – 0.766) |
|  |  | Iterative imputer | 0.754 | 0.576 (0.445 – 0.701) | 0.535 (0.429 – 0.646) | 0.357 (0.182 – 0.550) | 0.712 (0.610 – 0.813) |
|  | SVM | Simple Imputer | 0.916 | 0.571 (0.439 – 0.699) | 0.544 (0.448 – 0.648) | 0.321 (0.154 – 0.500) | 0.767 (0.657 – 0.848) |
|  |  | Iterative imputer | 0.768 | 0.582 (0.452 – 0.717) | 0.546 (0.434 – 0.660) | 0.393 (0.208 – 0.600) | 0.699 (0.594 – 0.800) |
|  | CatBoost | Simple Imputer | 0.958 | 0.516 (0.369 – 0.651) | 0.533 (0.477 – 0.596) | 0.107 (0.000 – 0.229) | 0.959 (0.908 – 1.000) |
|  |  | Iterative imputer | 0.989 | 0.553 (0.419 – 0.667) | 0.506 (0.443 – 0.573) | 0.107 (0.000 – 0.233) | 0.904 (0.836 – 0.961) |
|  | XGBoost | Simple Imputer | 0.969 | 0.536 (0.399 – 0.667) | 0.548 (0.479 – 0.624) | 0.179 (0.053 – 0.321) | 0.918 (0.851 – 0.974) |
|  |  | Iterative imputer | 0.963 | 0.550 (0.415 – 0.671) | 0.562 (0.497 – 0.635) | 0.179 (0.053 – 0.321) | 0.945 (0.886 – 0.987) |
| COBRA | MLP | Simple Imputer | 0.678 | 0.597 (0.440 – 0.753) | 0.527 (0.463 – 0.574) | 0.947 (0.818 – 1.000) | 0.107 (0.059 – 0.159) |
|  |  | Iterative imputer | 0.711 | 0.602 (0.464 – 0.736) | 0.542 (0.422 – 0.657) | 0.684 (0.466 – 0.882) | 0.400 (0.322 – 0.480) |
|  | SVM | Simple Imputer | 0.907 | 0.554 (0.410 – 0.693) | 0.530 (0.397 – 0.649) | 0.526 (0.273 – 0.739) | 0.533 (0.459 – 0.607) |
|  |  | Iterative imputer | 0.764 | 0.560 (0.412 – 0.711) | 0.532 (0.414 – 0.641) | 0.684 (0.467 – 0.885) | 0.380 (0.309 – 0.464) |
|  | CatBoost | Simple Imputer | 0.956 | 0.521 (0.392 – 0.646) | 0.502 (0.401 – 0.607) | 0.263 (0.067 – 0.462) | 0.740 (0.680 – 0.805) |
|  |  | Iterative imputer | 0.99 | 0.465 (0.327 – 0.603) | 0.486 (0.403 – 0.583) | 0.158 (0.000 – 0.350) | 0.813 (0.753 – 0.873) |
|  | XGBoost | Simple Imputer | 0.96 | 0.535 (0.384 – 0.665) | 0.511 (0.395 – 0.625) | 0.368 (0.143 – 0.588) | 0.653 (0.578 – 0.729) |
|  |  | Iterative imputer | 0.966 | 0.519 (0.367 – 0.647) | 0.531 (0.417 – 0.642) | 0.368 (0.143 – 0.588) | 0.693 (0.620 – 0.769) |
| Healthlines Depression | MLP | Simple Imputer | 0.679 | 0.725 (0.615 – 0.826) | 0.640 (0.522 – 0.749) | 0.500 (0.292 – 0.710) | 0.779 (0.686 – 0.867) |
|  |  | Iterative imputer | 0.744 | 0.587 (0.437 – 0.733) | 0.570 (0.444 – 0.686) | 0.500 (0.300 – 0.722) | 0.640 (0.538 – 0.739) |
|  | SVM | Simple Imputer | 0.912 | 0.550 (0.423 – 0.689) | 0.472 (0.358 – 0.594) | 0.375 (0.182 – 0.591) | 0.570 (0.466 – 0.674) |
|  |  | Iterative imputer | 0.764 | 0.635 (0.506 – 0.764) | 0.586 (0.469 – 0.701) | 0.625 (0.435 – 0.833) | 0.546 (0.442 – 0.655) |
|  | CatBoost | Simple Imputer | 0.951 | 0.550 (0.420 – 0.684) | 0.528 (0.460 – 0.607) | 0.125 (0.000 – 0.273) | 0.930 (0.867 – 0.977) |
|  |  | Iterative imputer | 0.983 | 0.555 (0.430 – 0.687) | 0.474 (0.425 – 0.533) | 0.042 (0.000 – 0.136) | 0.907 (0.839 –0.965) |
|  | XGBoost | Simple Imputer | 0.955 | 0.578 (0.459 – 0.713) | 0.469 (0.422 – 0.528) | 0.042 (0.000 – 0.136) | 0.895 (0.826 – 0.954) |
|  |  | Iterative imputer | 0.96 | 0.556 (0.430 – 0.696) | 0.493 (0.419 – 0.585) | 0.125 (0.000 – 0.280) | 0.860 (0.778 – 0.933) |
| REEACT | MLP | Simple Imputer | 0.645 | 0.539 (0.427 – 0.654) | 0.533 (0.456 – 0.621) | 0.265 (0.125 – 0.432) | 0.802 (0.743 – 0.853) |
|  |  | Iterative imputer | 0.759 | 0.440 (0.328 – 0.557) | 0.429 (0.350 – 0.517) | 0.265 (0.118 – 0.415) | 0.594 (0.525 – 0.660) |
|  | SVM | Simple Imputer | 0.899 | 0.429 (0.323 – 0.537) | 0.485 (0.416 – 0.568) | 0.206 (0.083 – 0.357) | 0.765 (0.697 – 0.821) |
|  |  | Iterative imputer | 0.776 | 0.401 (0.293 – 0.518) | 0.456 (0.375 – 0.542) | 0.265 (0.118 – 0.414) | 0.647 (0.577 – 0.711) |
|  | CatBoost | Simple Imputer | 0.959 | 0.445 (0.342 – 0.560) | 0.501 (0.454 – 0.562) | 0.088 (0.000 – 0.200) | 0.914 (0.872 – 0.951) |
|  |  | Iterative imputer | 0.985 | 0.417 (0.309 – 0.536) | 0.503 (0.448 – 0.569) | 0.118 (0.028 – 0.242) | 0.888 (0.840 – 0.929) |
|  | XGBoost | Simple Imputer | 0.949 | 0.432 (0.324 – 0.551) | 0.499 (0.450 – 0.557) | 0.088 (0.000 – 0.194) | 0.909 (0.866 – 0.946) |
|  |  | Iterative imputer | 0.966 | 0.420 (0.314 – 0.539) | 0.495 (0.438 – 0.562) | 0.118 (0.026 – 0.240) | 0.872 (0.818 – 0.917) |
| REEACT-2 | MLP | Simple Imputer | 0.618 | 0.666 (0.559 – 0.784) | 0.546 (0.428 – 0.672) | 0.529 (0.292 – 0.765) | 0.563 (0.486 – 0.640) |
|  |  | Iterative imputer | 0.786 | 0.550 (0.412 – 0.677) | 0.516 (0.391 – 0.638) | 0.412 (0.154 – 0.667) | 0.620 (0.537 – 0.697) |
|  | SVM | Simple Imputer | 0.909 | 0.579 (0.433 – 0.713) | 0.615 (0.479 – 0.732) | 0.588 (0.333 – 0.810) | 0.641 (0.560 – 0.715) |
|  |  | Iterative imputer | 0.77 | 0.633 (0.486 – 0.750) | 0.572 (0.437 – 0.693) | 0.588 (0.333 – 0.813) | 0.556 (0.476 – 0.629) |
|  | CatBoost | Simple Imputer | 0.954 | 0.629 (0.509 – 0.746) | 0.525 (0.437 – 0.639) | 0.176 (0.000 – 0.389) | 0.873 (0.815 – 0.925) |
|  |  | Iterative imputer | 0.989 | 0.675 (0.553 – 0.780) | 0.519 (0.416 – 0.634) | 0.235 (0.050 – 0.445) | 0.803 (0.736 – 0.864) |
|  | XGBoost | Simple Imputer | 0.957 | 0.639 (0.528 – 0.747) | 0.534 (0.424 – 0.659) | 0.294 (0.091 – 0.526) | 0.775 (0.704 – 0.844) |
|  |  | Iterative imputer | 0.967 | 0.678 (0.563 – 0.788) | 0.523 (0.415 – 0.629) | 0.235 (0.050 – 0.438) | 0.810 (0.743 – 0.872) |
| WYLOW | MLP | Simple Imputer | 0.655 | 0.629 (0.565 – 0.692) | 0.548 (0.502 – 0.598) | 0.243 (0.162 – 0.330) | 0.854 (0.805 – 0.894) |
|  |  | Iterative imputer | 0.814 | 0.608 (0.544 – 0.672) | 0.538 (0.486 –0.592) | 0.318 (0.232 – 0.414) | 0.758 (0.699 – 0.811) |
|  | SVM | Simple Imputer | 0.941 | 0.550 (0.479 – 0.619) | 0.545 (0.487 – 0.599) | 0.374 (0.284 – 0.467) | 0.717 (0.659 – 0.772) |
|  |  | Iterative imputer | 0.807 | 0.575 (0.508 – 0.638) | 0.541 (0.483 – 0.597) | 0.430 (0.337 – 0.527) | 0.653 (0.587 – 0.714) |
|  | CatBoost | Simple Imputer | 0.973 | 0.559 (0.491 – 0.624) | 0.512 (0.498 – 0.530) | 0.028 (0.000 – 0.062) | 0.995 (0.982 – 1.000) |
|  |  | Iterative imputer | 0.996 | 0.604 (0.540 – 0.666) | 0.521 (0.497 – 0.549) | 0.075 (0.031 – 0.130) | 0.968 (0.943 – 0.987) |
|  | XGBoost | Simple Imputer | 0.976 | 0.576 (0.512 – 0.638) | 0.505 (0.482 – 0.530) | 0.056 (0.017 – 0.102) | 0.954 (0.925 – 0.978) |
|  |  | Iterative imputer | 0.983 | 0.566 (0.499 – 0.632) | 0.507 (0.484 – 0.533) | 0.056 (0.018 – 0.105) | 0.959 (0.933 – 0.981) |

### Figure S3. Integrated Gradients (IG) feature attributions plots for the best-performing model (MLP + Simple Imputer + SMOTE ) in Secondary Analysis 2 and 5.

Integrated Gradients heatmaps showing fold-wise feature attributions for the best-performing model (MLP + simple imputation + SMOTE). Each panel represents a single individual from the held-out test set within each internal (k-fold) cross-validation fold. Red values indicate features increasing predicted relapse risk, whereas blue values indicate features reducing relapse risk. Baseline PHQ-9 score, residual depressive symptoms, and comorbid anxiety consistently demonstrated the strongest influence, with fold-level variability reflecting between-study heterogeneity (e.g., CASPER Plus).

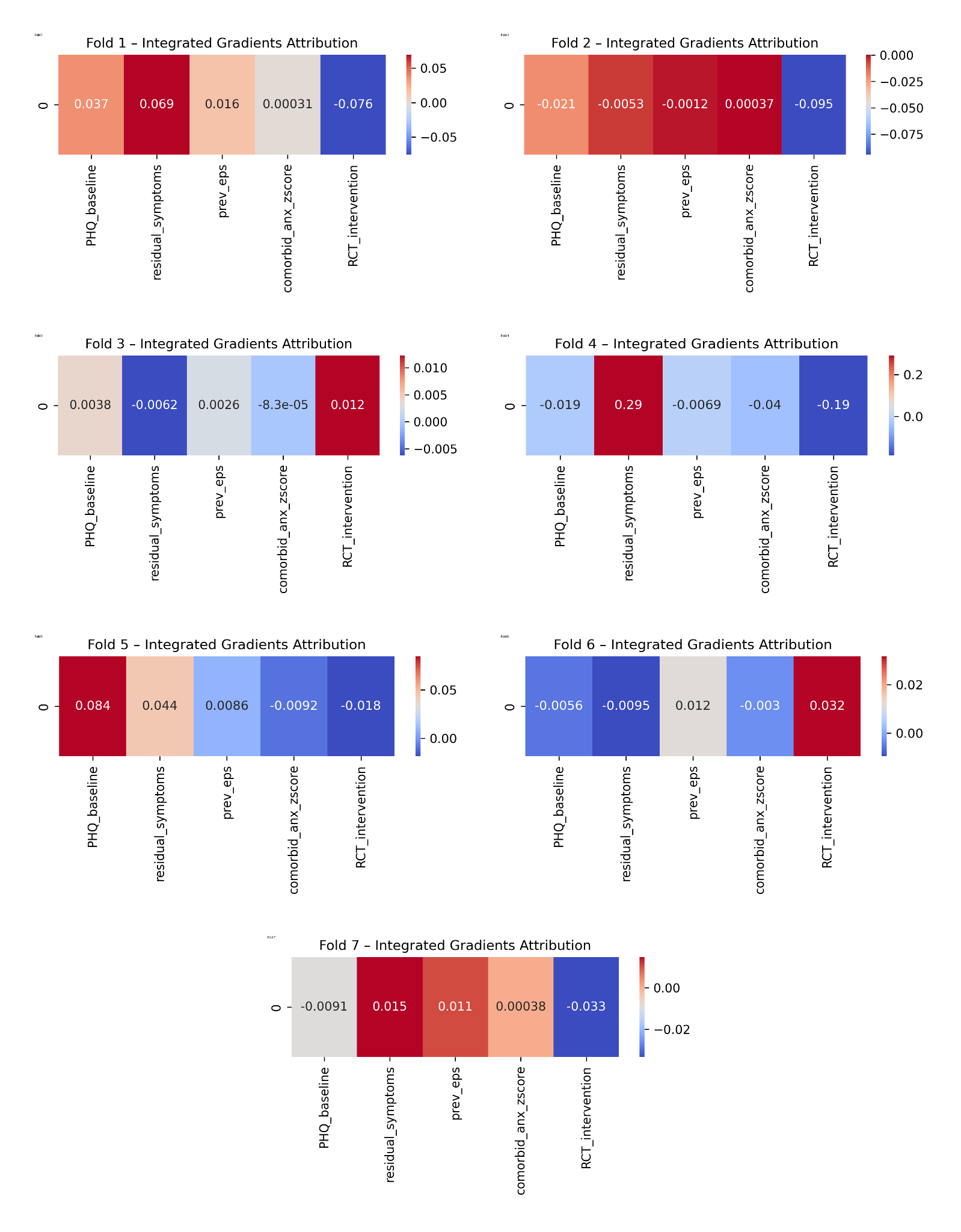

### Table S4. Calibration performance across internal (k-fold) cross-validation folds (Secondary Analysis 2 (IterativeImputer + SMOTE))

Calibration performance of machine learning models evaluated in the primary analysis using internal (k-fold) cross-validation . Brier score, calibration intercept, and calibration slope are reported for each held-out study (test fold) across all folds, together with their 95% confidence intervals (95% CIs). Smaller Brier scores indicate better overall predictive accuracy and calibration. An ideal calibration intercept is 0, indicating no systematic over- or underestimation of risk, while an ideal calibration slope is 1, indicating perfect agreement between predicted and observed risks. For all metrics, narrower 95% confidence intervals indicate greater precision of the estimates.

| Model | Fold | N (test) | Brier score | Brier score 95% CI | Calibration intercept | Calibration intercept 95% CI | Calibration slope | Calibration slope 95% CI |
| --- | --- | --- | --- | --- | --- | --- | --- | --- |
| MLP | CADET | 158 | 0.309 | [0.275 - 0.344] | -1.377 | [-1.810 - -1.034] | -0.170 | [-0.568 - 0.221] |
|  | CASPER Plus | 101 | 0.236 | [0.196 - 0.279] | -0.847 | [-1.378 - -0.396] | 0.269 | [-0.125 - 0.788] |
|  | COBRA | 169 | 0.276 | [0.257 - 0.294] | -2.210 | [-2.942 - -1.770] | 0.808 | [-0.201 - 1.957 ] |
|  | Healthlines Depression | 110 | 0.256 | [0.227 - 0.285] | -1.284 | [-1.862 - -0.873] | 0.343 | [-0.470 - 1.205] |
|  | REEACT | 221 | 0.244 | [0.219 - 0.271] | -1.823 | [-2.301 - -1.431] | -0.173 | [-0.473 - 0.176] |
|  | REEACT-2 | 159 | 0.229 | [0.202 - 0.260] | -2.043 | [-2.677 - -1.598] | 0.254 | [-0.176 - 0.759] |
|  | WYLOW | 326 | 0.232 | [0.208 - 0.258] | -0.417 | [-0.722 - -0.151] | 0.325 | [0.149 - 0.527] |
| SVM | CADET | 158 | 0.270 | [0.242 - 0.298] | -1.449 | [-1.934 - -1.079] | -0.286 | [-0.798 - 0.237] |
|  | CASPER Plus | 101 | 0.239 | [0.204 - 0.277] | -0.883 | [-1.402 - -0.429] | 0.276 | [-0.285 - 0.915] |
|  | COBRA | 169 | 0.276 | [0.252 - 0.297] | -2.086 | [-2.847 - -1.661] | 0.284 | [-0.384 - 1.439] |
|  | Healthlines Depression | 110 | 0.227 | [0.198 - 0.257] | -1.190 | [-1.798 - -0.764] | 0.611 | [-0.087 - 1.586] |
|  | REEACT | 221 | 0.230 | [0.199 - 0.261] | -1.980 | [-2.591 - -1.516] | -0.280 | [-0.613 - 0.066] |
|  | REEACT-2 | 159 | 0.228 | [0.203 - 0.253] | -2.057 | [-2.746 - -1.623] | 0.608 | [-0.005 - 1.297] |
|  | WYLOW | 326 | 0.249 | [0.224 - 0.276] | -0.539 | [-0.807 - -0.292] | 0.229 | [0.066 - 0.411] |
| CatBoost | CADET | 158 | 0.252 | [0.213 - 0.296] | -1.567 | [-2.139 - -1.124] | -0.181 | [-0.452 - 0.079] |
|  | CASPER Plus | 101 | 0.224 | [0.170 - 0.283] | -0.668 | [-1.367 - -0.082] | 0.198 | [-0.133 - 0.523] |
|  | COBRA | 169 | 0.196 | [0.164 - 0.231] | -2.127 | [-2.891 - -1.629] | -0.062 | [-0.437 - 0.272] |
|  | Healthlines Depression | 110 | 0.187 | [0.147 - 0.227] | -0.992 | [-1.737 - -0.364] | 0.273 | [-0.215 - 0.891] |
|  | REEACT | 221 | 0.177 | [0.142 - 0.214] | -2.042 | [-2.851 - -1.396] | -0.186 | [-0.496 - 0.126] |
|  | REEACT-2 | 159 | 0.156 | [0.128 - 0.188] | -1.760 | [-2.438 - -1.242] | 0.410 | [0.120 - 0.805] |
|  | WYLOW | 326 | 0.243 | [0.209 - 0.281] | -0.184 | [-0.561 - 0.200] | 0.265 | [0.111 - 0.442] |
| XGBoost | CADET | 158 | 0.244 | [0.208 - 0.279] | -1.497 | [-2.035 - -1.056] | -0.161 | [-0.510 - 0.176] |
|  | CASPER Plus | 101 | 0.207 | [0.162 - 0.257] | -0.614 | [-1.400 - -0.026] | 0.324 | [-0.177 - 0.845] |
|  | COBRA | 169 | 0.220 | [0.195 - 0.246] | -2.008 | [-2.698 - -1.560] | 0.145 | [-0.371 - 0.612] |
|  | Healthlines Depression | 110 | 0.196 | [0.162 - 0.229] | -1.061 | [-1.784 - -0.429] | 0.306 | [-0.398 - 1.056] |
|  | REEACT | 221 | 0.185 | [0.154 - 0.218] | -2.003 | [-2.703 - -1.453] | -0.218 | [-0.565 - 0.133] |
|  | REEACT-2 | 159 | 0.166 | [0.141 - 0.193] | -1.774 | [-2.450 - -1.258] | 0.631 | [0.236 - 1.213] |
|  | WYLOW | 326 | 0.237 | [0.209 - 0.268] | -0.355 | [-0.754 - 0.030] | 0.262 | [0.015 - 0.522] |

### Figure S4. Pooled calibration plot for the multilayer perceptron (MLP) model (Secondary Analysis 2 (IterativeImputer + SMOTE)).

Pooled LOESS calibration plot for the multilayer perceptron (MLP) model in the primary analysis using single imputation implemented via IterativeImputer. Predicted probabilities and observed relapse proportions from all held-out studies in the internal (k-fold) cross-validation procedure were pooled and grouped into deciles of predicted risk. Blue circles represent the observed relapse proportion within each decile, and the solid blue line represents the LOESS-smoothed calibration curve. The dashed diagonal line indicates perfect agreement between predicted and observed relapse probabilities.

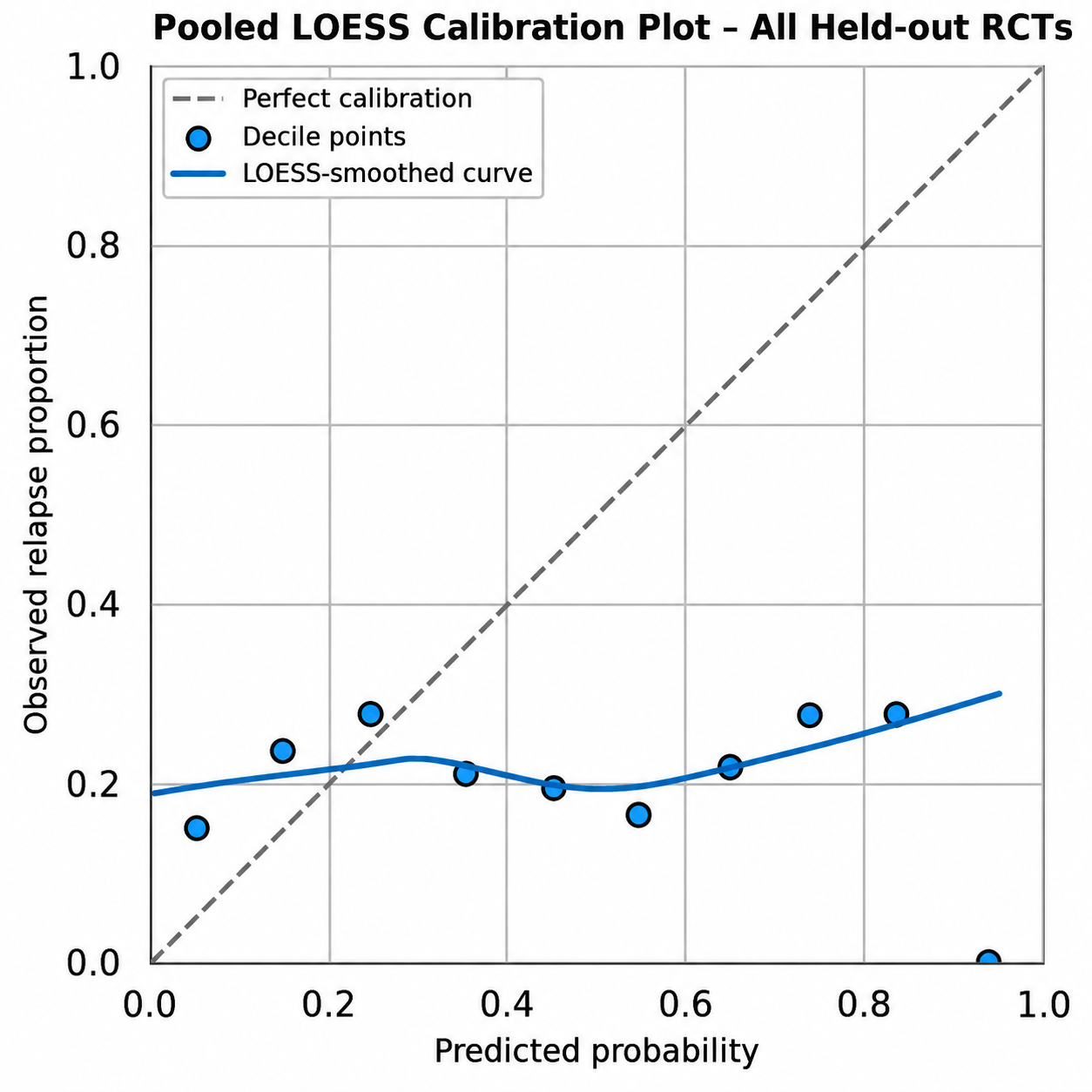

### Figure S5. Pooled calibration plot for the support vector machine (SVM) model (Secondary Analysis 2 (IterativeImputer + SMOTE)).

Pooled LOESS calibration plot for the support vector machine (SVM) model in the primary analysis using single imputation implemented via IterativeImputer. Predicted probabilities and observed relapse proportions from all held-out studies in the internal (k-fold) cross-validation procedure were pooled and grouped into deciles of predicted risk. Blue circles represent the observed relapse proportion within each decile, and the solid blue line represents the LOESS-smoothed calibration curve. The dashed diagonal line indicates perfect agreement between predicted and observed relapse probabilities.

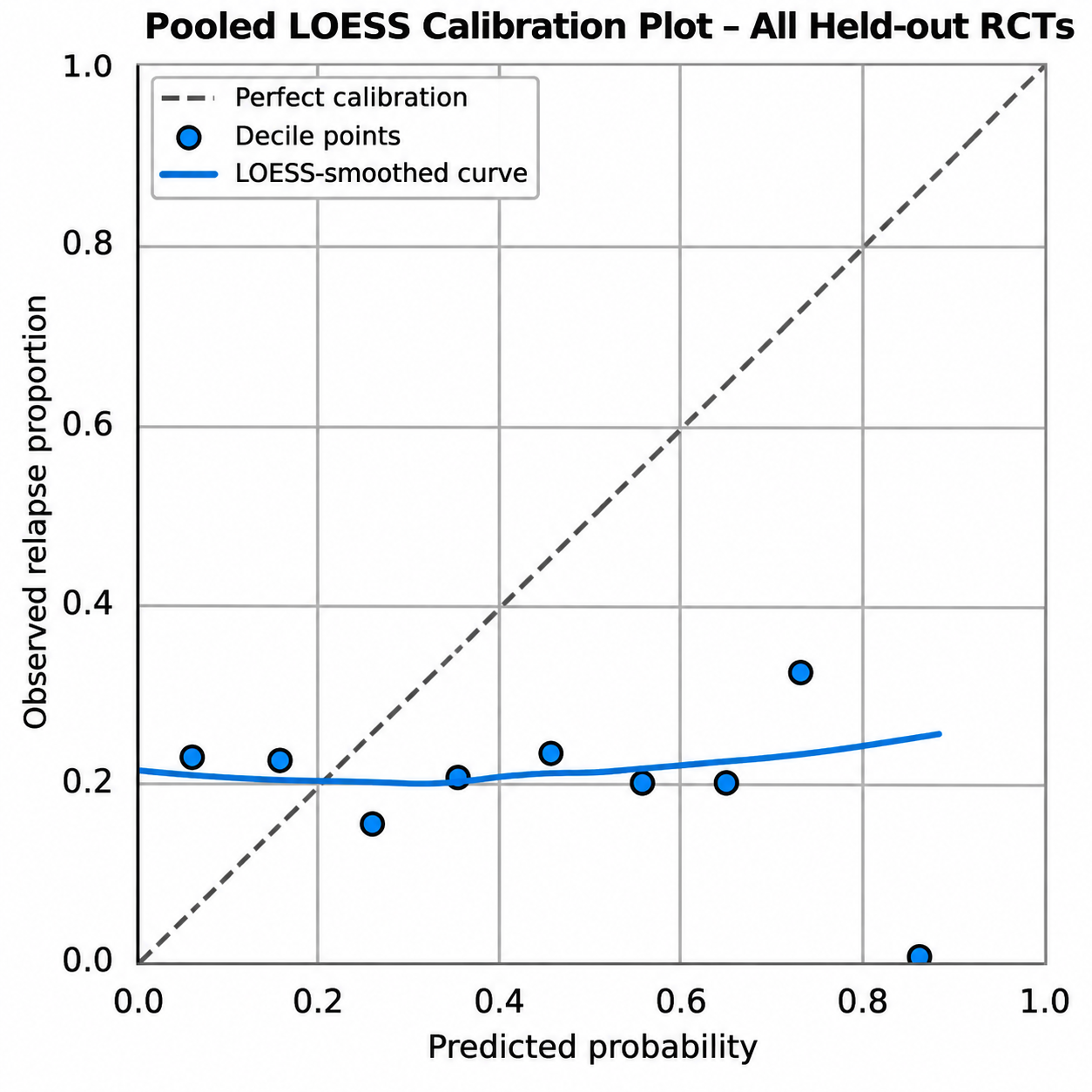

### Figure S6. Pooled calibration plot for the CatBoost model (Secondary Analysis 2 (IterativeImputer + SMOTE)).

Pooled LOESS calibration plot for the CatBoost model in the primary analysis using single imputation implemented via IterativeImputer. Predicted probabilities and observed relapse proportions from all held-out studies in the internal (k-fold) cross-validation procedure were pooled and grouped into deciles of predicted risk. Blue circles represent the observed relapse proportion within each decile, and the solid blue line represents the LOESS-smoothed calibration curve. The dashed diagonal line indicates perfect agreement between predicted and observed relapse probabilities.

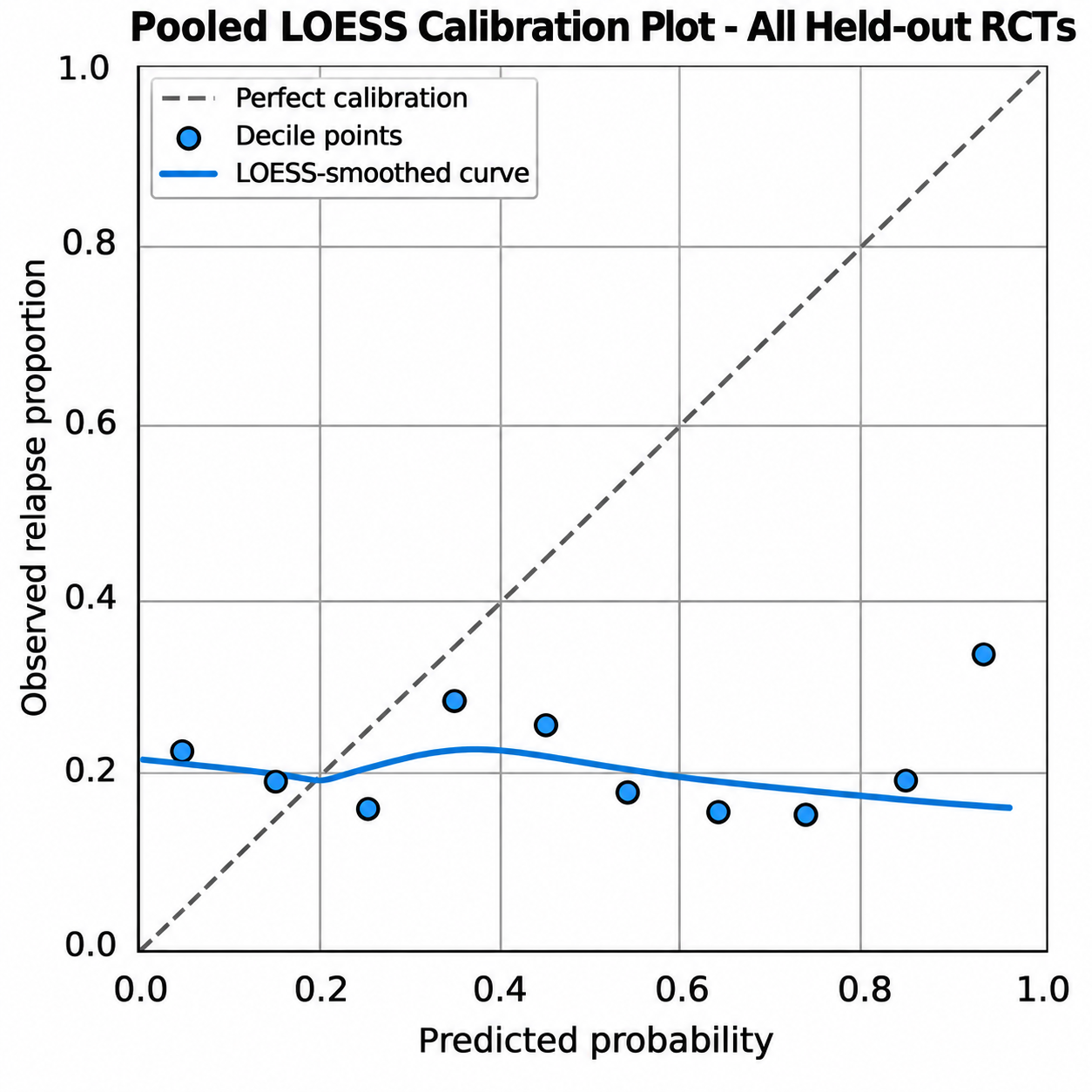

### Figure S7. Pooled calibration plot for the XGBoost model (Secondary Analysis 2 (IterativeImputer + SMOTE)).

Pooled LOESS calibration plot for the XGBoost model in the primary analysis using single imputation implemented via IterativeImputer. Predicted probabilities and observed relapse proportions from all held-out studies in the internal (k-fold) cross-validation procedure were pooled and grouped into deciles of predicted risk. Blue circles represent the observed relapse proportion within each decile, and the solid blue line represents the LOESS-smoothed calibration curve. The dashed diagonal line indicates perfect agreement between predicted and observed relapse probabilities.

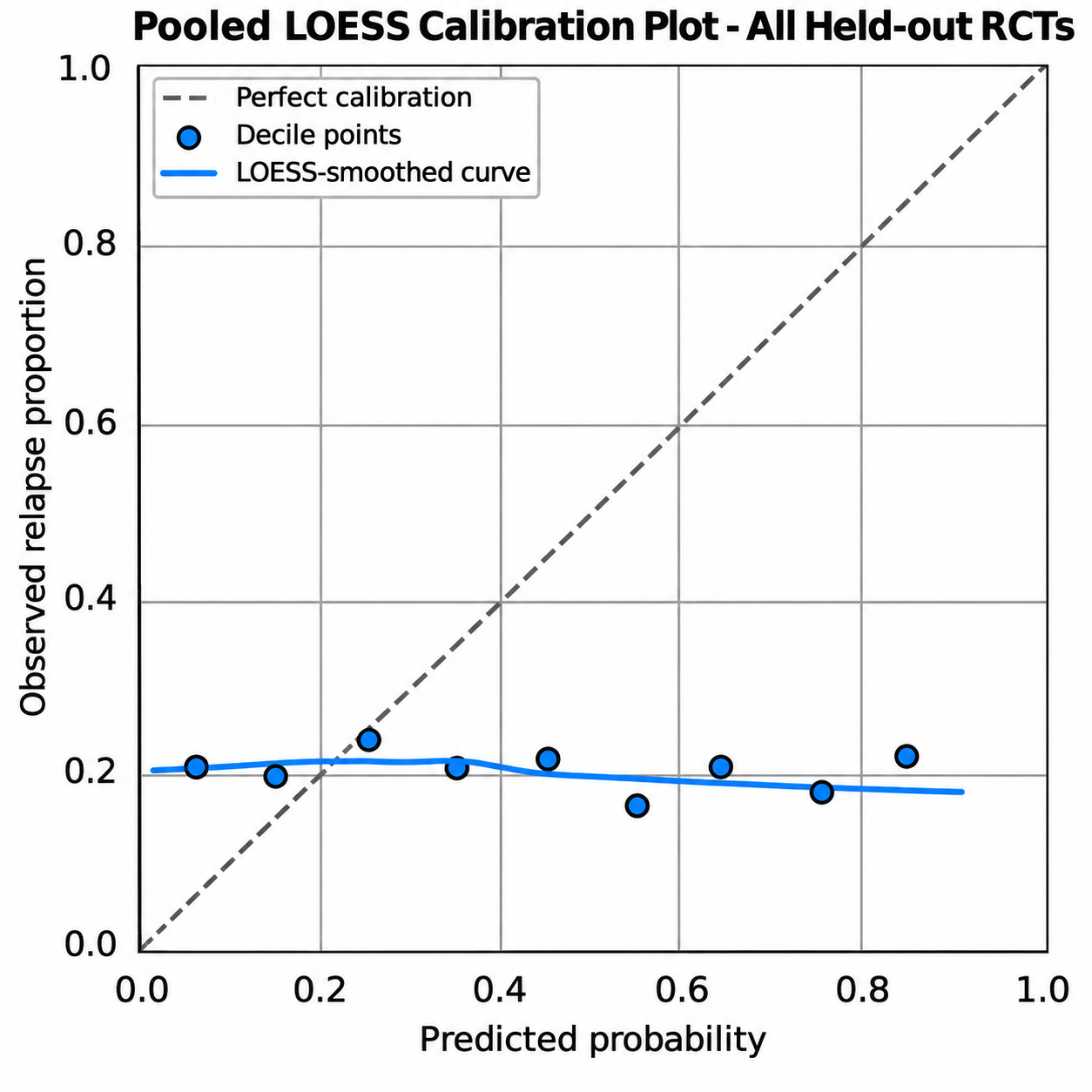

### Figure S8. Local Interpretable Model-agnostic Explanations (LIME) for the top-performing model (Secondary analysis 5).

Local Interpretable Model-agnostic Explanations (LIME) visualisations for the top-performing multilayer perceptron (MLP) model in the primary analysis (Simple Imputer + SMOTE) using the five pre-specified clinical predictors. Each panel represents a single individual from the held-out test set within each internal (k-fold) cross-validation fold, illustrating how feature thresholds contributed to the predicted probability of relapse. Positive contributions to relapse probability are shown in green, whereas red bars indicate features decreasing the predicted likelihood of relapse. Across folds, baseline PHQ-9 score, residual depressive symptoms at remission, and comorbid anxiety (z-score) were consistently among the strongest explanatory features, while the effect of RCT intervention varied across study cohorts.

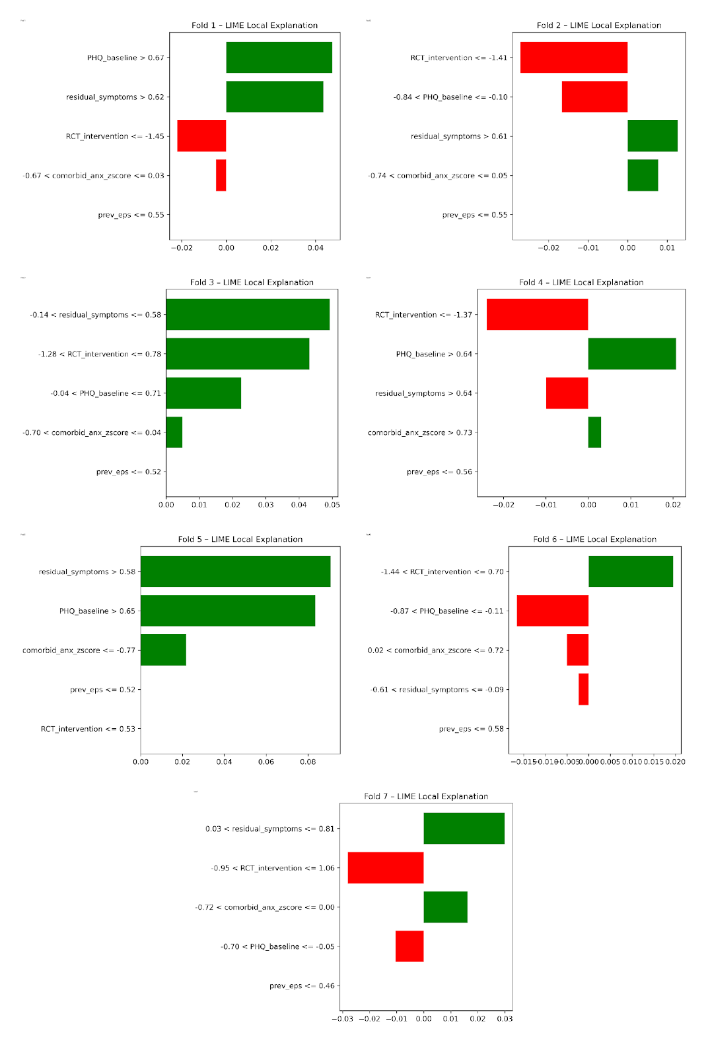

### Figure S9. SHapley Additive exPlanations (SHAP) global feature importance for the top-performing model (Secondary analysis 5).

SHapley Additive exPlanations (SHAP) visualisations for the top-performing multilayer perceptron (MLP) model in the primary analysis (Simple Imputer + SMOTE) using the five pre-specified clinical predictors. Each panel corresponds to one internal (k-fold) cross-validation fold and displays the mean absolute SHAP values, representing the average magnitude of each feature’s contribution to relapse prediction. Across folds, residual depressive symptoms at remission, baseline PHQ-9 score, and comorbid anxiety (z-score) consistently demonstrated the greatest influence on predicted relapse risk. RCT intervention status and previous depressive episodes contributed more modestly. These findings indicate relative stability of the core clinical predictors across heterogeneous study populations.

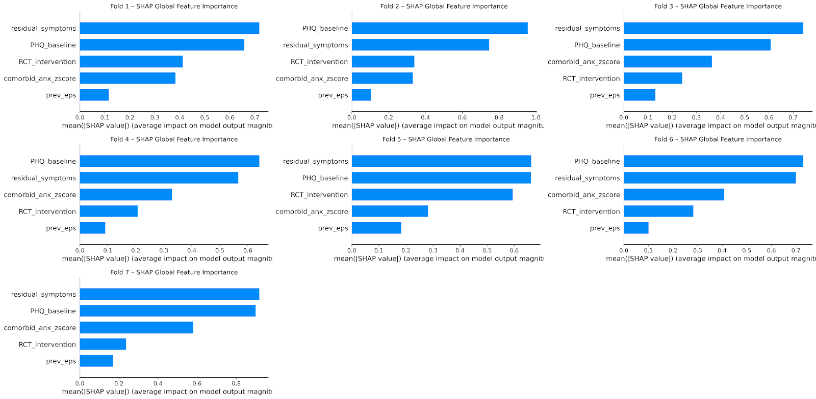

### Table S5. Fold-specific performance of machine learning models using the extended predictor set with fixed and optimised classification thresholds across internal (k-fold) cross-validation folds (Secondary analysis 6 and 7)

Performance metrics are reported separately for each held-out study in the internal (k-fold) cross-validation procedure, with average values also presented across folds. This table presents results for Secondary Analysis 6 (extended predictor set) and Secondary Analysis 7 (extended predictors + threshold optimisation). Both analyses evaluated four machine learning models (MLP, SVM, XGBoost, and CatBoost) using seven predictors, IterativeImputer for missing data, and no adjustment for class imbalance. AUROC was used as the model optimisation criterion. Secondary Analysis 6 used a fixed classification threshold of 0.50, whereas Secondary Analysis 7 used fold-specific classification thresholds optimised using Youden’s Index. For direct comparison, classification performance is reported at both the fixed 0.50 threshold and the optimised threshold. Values in parentheses represent 95% confidence intervals. AUROC, area under the receiver operating characteristic curve; Bal. Acc., balanced accuracy; Sens., sensitivity; Spec., specificity; PPV, positive predictive value; NPV, negative predictive value; MLP, multilayer perceptron; SVM, support vector machine. “Not finite” indicates that a finite optimal threshold could not be estimated.

|  |  |  |  |  | Default Threshold (0.5) (95% CI) | | | | | Optimized (Youden) (95% CI) | | | | |
| --- | --- | --- | --- | --- | --- | --- | --- | --- | --- | --- | --- | --- | --- | --- |
| Model | Fold | AUROC (95% CI) | Brier Score (95% CI) | Optimal Threshold | Bal. Acc. | Sens. | Spec. | PPV | NPV | Bal. Acc. | Sens. | Spec. | PPV | NPV |
| MLP | CADET | 0.524 (0.407–0.637) | 0.171 (0.134–0.211) | 0.2168 | 0.496 (0.488–0.500) | 0.000 (0.000–0.000) | 0.992 (0.975–1.000) | 0.000 (0.000–0.000) | 0.796 (0.734–0.854) | 0.465 (0.373–0.564) | 0.406 (0.240–0.581) | 0.524 (0.438–0.610) | 0.178 (0.095–0.278) | 0.776 (0.679–0.857) |
|  | CASPER Plus | 0.592 (0.460–0.718) | 0.201 (0.157–0.251) | 0.2088 | 0.500 (0.500–0.500) | 0.000 (0.000–0.000) | 1.000 (1.000–1.000) | 0.000 (0.000–0.000) | 0.723 (0.634–0.812) | 0.589 (0.483–0.690) | 0.643 (0.464–0.815) | 0.534 (0.417–0.652) | 0.346 (0.214–0.489) | 0.796 (0.678–0.900) |
|  | COBRA | 0.641 (0.507–0.774) | 0.129 (0.109–0.149) | 0.2184 | 0.500 (0.500–0.500) | 0.000 (0.000–0.000) | 1.000 (1.000–1.000) | 0.000 (0.000–0.000) | 0.888 (0.840–0.935) | 0.591 (0.506–0.663) | 0.895 (0.733–1.000) | 0.287 (0.214–0.357) | 0.137 (0.079–0.198) | 0.956 (0.887–1.000) |
|  | Healthlines Depression | 0.641 (0.523–0.758) | 0.170 (0.125–0.215) | 0.2159 | 0.494 (0.482–0.500) | 0.000 (0.000–0.000) | 0.988 (0.964–1.000) | 0.000 (0.000–0.000) | 0.780 (0.697–0.855) | 0.611 (0.499–0.731) | 0.583 (0.381–0.786) | 0.640 (0.537–0.747) | 0.311 (0.180–0.462) | 0.846 (0.754–0.929) |
|  | REEACT | 0.585 (0.484–0.684) | 0.131 (0.098–0.165) | 0.234 | 0.497 (0.492–0.500) | 0.000 (0.000–0.000) | 0.995 (0.983–1.000) | 0.000 (0.000–0.000) | 0.845 (0.795–0.891) | 0.508 (0.438–0.582) | 0.176 (0.056–0.316) | 0.840 (0.786–0.888) | 0.167 (0.051–0.306) | 0.849 (0.794–0.899) |
|  | REEACT-2 | 0.548 (0.407–0.686) | 0.112 (0.085–0.140) | 0.2103 | 0.500 (0.500–0.500) | 0.000 (0.000–0.000) | 1.000 (1.000–1.000) | 0.000 (0.000–0.000) | 0.893 (0.843–0.937) | 0.559 (0.435–0.682) | 0.647 (0.417–0.875) | 0.472 (0.393–0.552) | 0.128 (0.062–0.198) | 0.918 (0.851–0.974) |
|  | WYLOW | 0.591 (0.523–0.658) | 0.253 (0.219–0.291) | 0.1921 | 0.500 (0.500–0.500) | 0.000 (0.000–0.000) | 1.000 (1.000–1.000) | 0.000 (0.000–0.000) | 0.672 (0.620–0.721) | 0.523 (0.474–0.572) | 0.224 (0.144–0.312) | 0.822 (0.769–0.868) | 0.381 (0.250–0.507) | 0.684 (0.624–0.738) |
|  | Average | 0.589 | 0.167 | 0.214 | 0.498 | 0 | 0.996 | 0 | 0.8 | 0.549 | 0.511 | 0.588 | 0.235 | 0.832 |
| SVM | CADET | 0.495 (0.380–0.609) | 0.162 (0.128–0.198) | 0.2094 | 0.500 (0.500–0.500) | 0.000 (0.000–0.000) | 1.000 (1.000–1.000) | 0.000 (0.000–0.000) | 0.797 (0.734–0.854) | 0.509 (0.413–0.602) | 0.375 (0.214–0.545) | 0.643 (0.555–0.721) | 0.211 (0.113–0.328) | 0.802 (0.723–0.880) |
|  | CASPER Plus | 0.608 (0.496–0.723) | 0.205 (0.153–0.259) | 0.2014 | 0.500 (0.500–0.500) | 0.000 (0.000–0.000) | 1.000 (1.000–1.000) | 0.000 (0.000–0.000) | 0.723 (0.634–0.812) | 0.559 (0.459–0.661) | 0.393 (0.214–0.583) | 0.726 (0.618–0.823) | 0.355 (0.200–0.517) | 0.757 (0.647–0.859) |
|  | COBRA | 0.576 (0.414–0.723) | 0.114 (0.089–0.141) | 0.2222 | 0.500 (0.500–0.500) | 0.000 (0.000–0.000) | 1.000 (1.000–1.000) | 0.000 (0.000–0.000) | 0.888 (0.840–0.935) | 0.550 (0.421–0.673) | 0.526 (0.286–0.750) | 0.573 (0.494–0.654) | 0.135 (0.056–0.221) | 0.905 (0.844–0.961) |
|  | Healthlines Depression | 0.666 (0.545–0.791) | 0.171 (0.128–0.218) | 0.2088 | 0.500 (0.500–0.500) | 0.000 (0.000–0.000) | 1.000 (1.000–1.000) | 0.000 (0.000–0.000) | 0.782 (0.700–0.855) | 0.622 (0.502–0.733) | 0.500 (0.286–0.704) | 0.744 (0.648–0.831) | 0.353 (0.200–0.531) | 0.842 (0.753–0.923) |
|  | REEACT | 0.544 (0.434–0.659) | 0.135 (0.109–0.162) | 0.2214 | 0.500 (0.500–0.500) | 0.000 (0.000–0.000) | 1.000 (1.000–1.000) | 0.000 (0.000–0.000) | 0.846 (0.796–0.891) | 0.544 (0.456–0.637) | 0.500 (0.333–0.667) | 0.588 (0.517–0.661) | 0.181 (0.109–0.269) | 0.866 (0.805–0.922) |
|  | REEACT-2 | 0.531 (0.383–0.687) | 0.109 (0.085–0.137) | 0.2246 | 0.500 (0.500–0.500) | 0.000 (0.000–0.000) | 1.000 (1.000–1.000) | 0.000 (0.000–0.000) | 0.893 (0.843–0.937) | 0.540 (0.413–0.677) | 0.412 (0.167–0.667) | 0.669 (0.587–0.745) | 0.130 (0.044–0.222) | 0.905 (0.845–0.960) |
|  | WYLOW | 0.446 (0.376–0.509) | 0.246 (0.214–0.281) | Not finite | 0.500 (0.500–0.500) | 0.000 (0.000–0.000) | 1.000 (1.000–1.000) | 0.000 (0.000–0.000) | 0.672 (0.620–0.721) | 0.500 (0.500–0.500) | 0.000 (0.000–0.000) | 1.000 (1.000–1.000) | 0.000 (0.000–0.000) | 0.672 (0.620–0.721) |
|  | Average | 0.552 | 0.163 | 0.215 | 0.5 | 0 | 1 | 0 | 0.797 | 0.546 | 0.387 | 0.706 | 0.195 | 0.821 |
| XGBoost | CADET | 0.468 (0.365–0.577) | 0.216 (0.173–0.261) | 0.2678 | 0.440 (0.412–0.467) | 0.000 (0.000–0.000) | 0.881 (0.823–0.933) | 0.000 (0.000–0.000) | 0.776 (0.708–0.839) | 0.454 (0.364–0.546) | 0.281 (0.135–0.441) | 0.627 (0.542–0.704) | 0.161 (0.070–0.263) | 0.775 (0.695–0.858) |
|  | CASPER Plus | 0.504 (0.387–0.635) | 0.206 (0.155–0.259) | 0.2319 | 0.500 (0.500–0.500) | 0.000 (0.000–0.000) | 1.000 (1.000–1.000) | 0.000 (0.000–0.000) | 0.723 (0.634–0.812) | 0.498 (0.410–0.591) | 0.214 (0.067–0.367) | 0.781 (0.683–0.871) | 0.273 (0.091–0.467) | 0.722 (0.614–0.817) |
|  | COBRA | 0.603 (0.457–0.738) | 0.132 (0.108–0.155) | 0.2619 | 0.549 (0.467–0.640) | 0.158 (0.000–0.333) | 0.940 (0.899–0.979) | 0.250 (0.000–0.545) | 0.898 (0.848–0.942) | 0.609 (0.485–0.725) | 0.632 (0.400–0.850) | 0.587 (0.507–0.662) | 0.162 (0.081–0.253) | 0.926 (0.871–0.976) |
|  | Healthlines Depression | 0.625 (0.502–0.756) | 0.169 (0.127–0.213) | 0.2108 | 0.500 (0.500–0.500) | 0.000 (0.000–0.000) | 1.000 (1.000–1.000) | 0.000 (0.000–0.000) | 0.782 (0.700–0.855) | 0.609 (0.500–0.725) | 0.625 (0.433–0.818) | 0.593 (0.494–0.699) | 0.300 (0.176–0.442) | 0.850 (0.755–0.939) |
|  | REEACT | 0.504 (0.402–0.612) | 0.137 (0.110–0.166) | 0.2117 | 0.500 (0.500–0.500) | 0.000 (0.000–0.000) | 1.000 (1.000–1.000) | 0.000 (0.000–0.000) | 0.846 (0.796–0.891) | 0.485 (0.398–0.575) | 0.441 (0.278–0.616) | 0.529 (0.461–0.602) | 0.146 (0.082–0.223) | 0.839 (0.772–0.904) |
|  | REEACT-2 | 0.531 (0.374–0.686) | 0.110 (0.083–0.139) | 0.2166 | 0.500 (0.500–0.500) | 0.000 (0.000–0.000) | 1.000 (1.000–1.000) | 0.000 (0.000–0.000) | 0.893 (0.843–0.937) | 0.509 (0.378–0.640) | 0.412 (0.167–0.667) | 0.606 (0.524–0.683) | 0.111 (0.037–0.190) | 0.896 (0.830–0.951) |
|  | WYLOW | 0.526 (0.454–0.594) | 0.246 (0.215–0.281) | 0.1625 | 0.500 (0.500–0.500) | 0.000 (0.000–0.000) | 1.000 (1.000–1.000) | 0.000 (0.000–0.000) | 0.672 (0.620–0.721) | 0.509 (0.450–0.568) | 0.561 (0.458–0.654) | 0.457 (0.396–0.520) | 0.335 (0.270–0.410) | 0.680 (0.606–0.754) |
|  | Average | 0.537 | 0.174 | 0.223 | 0.498 | 0.023 | 0.974 | 0.036 | 0.8 | 0.525 | 0.452 | 0.597 | 0.213 | 0.813 |
| CatBoost | CADET | 0.525 (0.411–0.643) | 0.176 (0.155–0.200) | 0.3295 | 0.500 (0.500–0.500) | 0.000 (0.000–0.000) | 1.000 (1.000–1.000) | 0.000 (0.000–0.000) | 0.797 (0.734–0.854) | 0.508 (0.408–0.613) | 0.500 (0.333–0.686) | 0.516 (0.425–0.605) | 0.208 (0.120–0.308) | 0.802 (0.706–0.887) |
|  | CASPER Plus | 0.584 (0.447–0.719) | 0.202 (0.172–0.233) | 0.3189 | 0.500 (0.500–0.500) | 0.000 (0.000–0.000) | 1.000 (1.000–1.000) | 0.000 (0.000–0.000) | 0.723 (0.634–0.812) | 0.483 (0.377–0.586) | 0.679 (0.484–0.842) | 0.288 (0.182–0.403) | 0.268 (0.160–0.385) | 0.700 (0.522–0.853) |
|  | COBRA | 0.677 (0.534–0.801) | 0.154 (0.141–0.168) | 0.3394 | 0.500 (0.500–0.500) | 0.000 (0.000–0.000) | 1.000 (1.000–1.000) | 0.000 (0.000–0.000) | 0.888 (0.840–0.935) | 0.621 (0.528–0.709) | 0.842 (0.667–1.000) | 0.400 (0.320–0.476) | 0.151 (0.087–0.224) | 0.952 (0.897–1.000) |
|  | Healthlines Depression | 0.629 (0.519–0.757) | 0.180 (0.153–0.207) | 0.3217 | 0.500 (0.500–0.500) | 0.000 (0.000–0.000) | 1.000 (1.000–1.000) | 0.000 (0.000–0.000) | 0.782 (0.700–0.855) | 0.637 (0.538–0.741) | 0.750 (0.571–0.909) | 0.523 (0.422–0.640) | 0.305 (0.187–0.436) | 0.882 (0.796–0.963) |
|  | REEACT | 0.558 (0.446–0.662) | 0.133 (0.107–0.160) | 0.2467 | 0.500 (0.500–0.500) | 0.000 (0.000–0.000) | 1.000 (1.000–1.000) | 0.000 (0.000–0.000) | 0.846 (0.796–0.891) | 0.541 (0.460–0.630) | 0.324 (0.167–0.500) | 0.759 (0.694–0.820) | 0.196 (0.098–0.313) | 0.861 (0.807–0.910) |
|  | REEACT-2 | 0.596 (0.443–0.752) | 0.144 (0.128–0.161) | 0.3253 | 0.500 (0.500–0.500) | 0.000 (0.000–0.000) | 1.000 (1.000–1.000) | 0.000 (0.000–0.000) | 0.893 (0.843–0.937) | 0.572 (0.460–0.682) | 0.765 (0.556–0.947) | 0.380 (0.305–0.463) | 0.129 (0.065–0.196) | 0.931 (0.862–0.985) |
|  | WYLOW | 0.566 (0.498–0.633) | 0.220 (0.200–0.241) | 0.2993 | 0.500 (0.500–0.500) | 0.000 (0.000–0.000) | 1.000 (1.000–1.000) | 0.000 (0.000–0.000) | 0.672 (0.620–0.721) | 0.533 (0.470–0.591) | 0.467 (0.368–0.562) | 0.598 (0.528–0.662) | 0.362 (0.279–0.444) | 0.697 (0.628–0.758) |
|  | Average | 0.591 | 0.173 | 0.312 | 0.5 | 0 | 1 | 0 | 0.8 | 0.556 | 0.618 | 0.495 | 0.231 | 0.832 |

### Supplementary Table S6. Average internal (k-fold) cross-validation performance in the Secondary Analyses 8 (including age and employment) using single (iterative) imputation.

Values represent mean test performance across seven-fold internal (k-fold) cross-validation. AUROC = area under the receiver operating characteristic curve. CI = 95% confidence interval.

| Model | Test AUROC (95% CI) | Test Balanced Accuracy (95% CI) | Test Sensitivity (95% CI) | Test Specificity (95% CI) |
| --- | --- | --- | --- | --- |
| MLP | 0.595 (0.478 – 0.713) | 0.562 (0.466 – 0.662) | 0.367 (0.189 – 0.553) | 0.756 (0.679 – 0.827) |
| SVM | 0.556 (0.434 – 0.673) | 0.534 (0.436 – 0.634) | 0.434 (0.254 – 0.613) | 0.634 (0.552 – 0.713) |
| CatBoost | 0.567 (0.445 – 0.687) | 0.535 (0.462 – 0.616) | 0.186 (0.052 – 0.339) | 0.884 (0.829 – 0.933) |
| XGBoost | 0.553 (0.437 – 0.670) | 0.513 (0.443 – 0.593) | 0.173 (0.051 – 0.324) | 0.854 (0.795 – 0.909) |

### Table S7. Fold-specific model performance in the secondary analysis 8 (internal (k-fold) cross-validation)

Performance metrics for machine learning models in the secondary analysis 8 including age and employment with SelectKBest feature selection (k = 7). Results are reported for each held-out study (fold) in the internal (k-fold) cross-validation procedure. AUROC = area under the receiver operating characteristic curve. Confidence intervals (CI) correspond to the test AUROC. Balanced accuracy, sensitivity, and specificity are calculated on the held-out test fold.

| RCT (Fold) | Model | Train AUROC | Test AUROC (95% CI) | Test Balanced Accuracy (95% CI) | Test Sensitivity (95% CI) | Test Specificity (95% CI) |
| --- | --- | --- | --- | --- | --- | --- |
| CADET | MLP | 0.993 | 0.556 (0.439 – 0.678) | 0.545 (0.448 – 0.642) | 0.375 (0.212 – 0.546) | 0.714 (0.629 – 0.792) |
|  | SVM | 0.869 | 0.495 (0.376 – 0.607) | 0.500 (0.408 – 0.597) | 0.438 (0.269 – 0.607) | 0.563 (0.474 – 0.643) |
|  | CatBoost | 0.999 | 0.498 (0.381 – 0.611) | 0.463 (0.390 – 0.537) | 0.156 (0.034 – 0.286) | 0.770 (0.687 – 0.841) |
|  | XGBoost | 0.997 | 0.466 (0.363 – 0.571) | 0.432 (0.363 – 0.505) | 0.125 (0.026 – 0.250) | 0.738 (0.664 – 0.815) |
| CASPER Plus | MLP | 0.985 | 0.678 (0.560 – 0.797) | 0.640 (0.534 – 0.749) | 0.500 (0.310 – 0.690) | 0.781 (0.681 – 0.866) |
|  | SVM | 0.862 | 0.594 (0.465 – 0.716) | 0.597 (0.494 – 0.702) | 0.536 (0.348 – 0.724) | 0.658 (0.556 – 0.763) |
|  | CatBoost | 0.995 | 0.588 (0.451 – 0.716) | 0.577 (0.489 – 0.666) | 0.250 (0.083 – 0.400) | 0.904 (0.836 – 0.968) |
|  | XGBoost | 0.996 | 0.577 (0.445 – 0.712) | 0.545 (0.463 – 0.634) | 0.214 (0.065 – 0.379) | 0.877 (0.800 – 0.947) |
| COBRA | MLP | 0.988 | 0.579 (0.448 – 0.707) | 0.521 (0.405 – 0.646) | 0.368 (0.133 – 0.600) | 0.673 (0.596 – 0.745) |
|  | SVM | 0.859 | 0.521 (0.378 – 0.653) | 0.480 (0.355 – 0.600) | 0.526 (0.278 – 0.750) | 0.433 (0.353 – 0.510) |
|  | CatBoost | 0.998 | 0.592 (0.458 – 0.727) | 0.548 (0.442 – 0.660) | 0.316 (0.111 – 0.533) | 0.780 (0.715 – 0.842) |
|  | XGBoost | 0.997 | 0.597 (0.468 – 0.716) | 0.544 (0.431 – 0.656) | 0.368 (0.154 – 0.588) | 0.720 (0.651 – 0.787) |
| Healthlines Depression | MLP | 0.997 | 0.619 (0.486 – 0.742) | 0.569 (0.457 – 0.685) | 0.417 (0.211 – 0.625) | 0.721 (0.625 – 0.815) |
|  | SVM | 0.86 | 0.662 (0.538 – 0.791) | 0.629 (0.517 – 0.741) | 0.583 (0.389 – 0.783) | 0.674 (0.568 – 0.773) |
|  | CatBoost | 0.998 | 0.561 (0.426 – 0.689) | 0.513 (0.459 – 0.585) | 0.083 (0.000 – 0.218) | 0.942 (0.889 – 0.988) |
|  | XGBoost | 0.995 | 0.594 (0.468 – 0.724) | 0.537 (0.462 – 0.631) | 0.167 (0.038 – 0.344) | 0.907 (0.843 – 0.964) |
| REEACT | MLP | 0.994 | 0.534 (0.428 – 0.649) | 0.525 (0.444 – 0.610) | 0.265 (0.114 – 0.424) | 0.786 (0.720 – 0.846) |
|  | SVM | 0.864 | 0.511 (0.399 – 0.618) | 0.491 (0.414 – 0.571) | 0.206 (0.059 – 0.361) | 0.775 (0.709 – 0.833) |
|  | CatBoost | 0.998 | 0.553 (0.442 – 0.662) | 0.539 (0.476 – 0.608) | 0.147 (0.029 – 0.286) | 0.930 (0.890 – 0.965) |
|  | XGBoost | 0.996 | 0.505 (0.399 – 0.611) | 0.499 (0.448 – 0.557) | 0.088 (0.000 – 0.200) | 0.909 (0.862 – 0.946) |
| REEACT-2 | MLP | 0.983 | 0.566 (0.408 – 0.720) | 0.576 (0.461 – 0.701) | 0.412 (0.182 – 0.667) | 0.739 (0.671 – 0.806) |
|  | SVM | 0.861 | 0.506 (0.351 – 0.657) | 0.469 (0.347 – 0.599) | 0.353 (0.143 – 0.583) | 0.585 (0.503 – 0.658) |
|  | CatBoost | 0.998 | 0.561 (0.404 – 0.724) | 0.561 (0.466 – 0.685) | 0.235 (0.053 – 0.474) | 0.887 (0.836 – 0.936) |
|  | XGBoost | 0.993 | 0.515 (0.366 – 0.671) | 0.488 (0.415 – 0.582) | 0.118 (0.000 – 0.308) | 0.859 (0.799 – 0.916) |
| WYLOW | MLP | 0.998 | 0.635 (0.576 – 0.696) | 0.555 (0.515 – 0.601) | 0.234 (0.163 – 0.316) | 0.877 (0.832 – 0.916) |
|  | SVM | 0.875 | 0.601 (0.533 – 0.666) | 0.573 (0.515 – 0.629) | 0.393 (0.294 – 0.486) | 0.753 (0.699 – 0.809) |
|  | CatBoost | 0.998 | 0.615 (0.551 – 0.678) | 0.542 (0.511 – 0.574) | 0.112 (0.055 – 0.174) | 0.973 (0.950 – 0.991) |
|  | XGBoost | 0.999 | 0.616 (0.551 – 0.683) | 0.549 (0.518 – 0.583) | 0.131 (0.071 – 0.196) | 0.968 (0.944 – 0.991) |

### Table S8. Selected features and mutual information scores across internal (k-fold) cross-validation folds (Secondary analysis 8 – Iterative Imputer).

Features selected using SelectKBest (mutual information criterion; k = 7) in the secondary analysis 8 including age and employment. Mutual information (MI) values are reported in parentheses. Feature selection was performed within each training fold of the internal (k-fold) cross-validation procedure. Identical feature rankings were obtained across machine learning algorithms within each fold.

| Model | RCT (Fold) | Selected Features |
| --- | --- | --- |
| MLP | CADET | PHQ_baseline (0.252), comorbid_anx_zscore (0.248), residual_symptoms (0.244), age (0.228), prev_eps (0.000), RCT_intervention (0.000), employment (0.000) |
|  | CASPER Plus | PHQ_baseline (0.264), comorbid_anx_zscore (0.245), age (0.241), residual_symptoms (0.216), employment (0.018), prev_eps (0.004), RCT_intervention (0.004) |
|  | COBRA | PHQ_baseline (0.234), comorbid_anx_zscore (0.215), residual_symptoms (0.214), age (0.203), RCT_intervention (0.001), employment (0.000), prev_eps (0.000) |
|  | Healthlines Depression | PHQ_baseline (0.268), age (0.247), comorbid_anx_zscore (0.234), residual_symptoms (0.231), prev_eps (0.014), employment (0.012), RCT_intervention (0.000) |
|  | REEACT | comorbid_anx_zscore (0.246), PHQ_baseline (0.238), residual_symptoms (0.224), age (0.204), prev_eps (0.000), RCT_intervention (0.000), employment (0.000) |
|  | REEACT-2 | PHQ_baseline (0.250), residual_symptoms (0.236), age (0.211), comorbid_anx_zscore (0.197), employment (0.002), prev_eps (0.000), RCT_intervention (0.000) |
|  | WYLOW | PHQ_baseline (0.283), comorbid_anx_zscore (0.263), residual_symptoms (0.254), age (0.247), RCT_intervention (0.002), prev_eps (0.000), employment (0.000) |
| SVM | CADET | PHQ_baseline (0.252), comorbid_anx_zscore (0.248), residual_symptoms (0.244), age (0.228), prev_eps (0.000), RCT_intervention (0.000), employment (0.000) |
|  | CASPER Plus | PHQ_baseline (0.264), comorbid_anx_zscore (0.245), age (0.241), residual_symptoms (0.216), employment (0.018), prev_eps (0.004), RCT_intervention (0.004) |
|  | COBRA | PHQ_baseline (0.234), comorbid_anx_zscore (0.215), residual_symptoms (0.214), age (0.203), RCT_intervention (0.001), employment (0.000), prev_eps (0.000) |
|  | Healthlines Depression | PHQ_baseline (0.268), age (0.247), comorbid_anx_zscore (0.234), residual_symptoms (0.231), prev_eps (0.014), employment (0.012), RCT_intervention (0.000) |
|  | REEACT | comorbid_anx_zscore (0.246), PHQ_baseline (0.238), residual_symptoms (0.224), age (0.204), prev_eps (0.000), RCT_intervention (0.000), employment (0.000) |
|  | REEACT-2 | PHQ_baseline (0.250), residual_symptoms (0.236), age (0.211), comorbid_anx_zscore (0.197), employment (0.002), prev_eps (0.000), RCT_intervention (0.000) |
|  | WYLOW | PHQ_baseline (0.283), comorbid_anx_zscore (0.263), residual_symptoms (0.254), age (0.247), RCT_intervention (0.002), prev_eps (0.000), employment (0.000) |
| CatBoost | CADET | PHQ_baseline (0.252), comorbid_anx_zscore (0.248), residual_symptoms (0.244), age (0.228), prev_eps (0.000), RCT_intervention (0.000), employment (0.000) |
|  | CASPER Plus | PHQ_baseline (0.264), comorbid_anx_zscore (0.245), age (0.241), residual_symptoms (0.216), employment (0.018), prev_eps (0.004), RCT_intervention (0.004) |
|  | COBRA | PHQ_baseline (0.234), comorbid_anx_zscore (0.215), residual_symptoms (0.214), age (0.203), RCT_intervention (0.001), employment (0.000), prev_eps (0.000) |
|  | Healthlines Depression | PHQ_baseline (0.268), age (0.247), comorbid_anx_zscore (0.234), residual_symptoms (0.231), prev_eps (0.014), employment (0.012), RCT_intervention (0.000) |
|  | REEACT | comorbid_anx_zscore (0.246), PHQ_baseline (0.238), residual_symptoms (0.224), age (0.204), prev_eps (0.000), RCT_intervention (0.000), employment (0.000) |
|  | REEACT-2 | PHQ_baseline (0.250), residual_symptoms (0.236), age (0.211), comorbid_anx_zscore (0.197), employment (0.002), prev_eps (0.000), RCT_intervention (0.000) |
|  | WYLOW | PHQ_baseline (0.283), comorbid_anx_zscore (0.263), residual_symptoms (0.254), age (0.247), RCT_intervention (0.001), prev_eps (0.000), employment (0.000) |
| XGBoost | CADET | PHQ_baseline (0.252), comorbid_anx_zscore (0.248), residual_symptoms (0.244), age (0.228), prev_eps (0.000), RCT_intervention (0.000), employment (0.000) |
|  | CASPER Plus | PHQ_baseline (0.264), comorbid_anx_zscore (0.245), age (0.241), residual_symptoms (0.216), employment (0.018), prev_eps (0.004), RCT_intervention (0.004) |
|  | COBRA | PHQ_baseline (0.234), comorbid_anx_zscore (0.215), residual_symptoms (0.214), age (0.203), RCT_intervention (0.001), employment (0.000), prev_eps (0.000) |
|  | Healthlines Depression | PHQ_baseline (0.268), age (0.247), comorbid_anx_zscore (0.234), residual_symptoms (0.231), prev_eps (0.014), employment (0.012), RCT_intervention (0.000) |
|  | REEACT | comorbid_anx_zscore (0.246), PHQ_baseline (0.238), residual_symptoms (0.224), age (0.204), prev_eps (0.000), RCT_intervention (0.000), employment (0.000) |
|  | REEACT-2 | PHQ_baseline (0.250), residual_symptoms (0.236), age (0.211), comorbid_anx_zscore (0.197), employment (0.002), prev_eps (0.000), RCT_intervention (0.000) |
|  | WYLOW | PHQ_baseline (0.283), comorbid_anx_zscore (0.263), residual_symptoms (0.254), age (0.247), RCT_intervention (0.001), prev_eps (0.000), employment (0.000) |

### Table S9. Average model performance in the sensitivity analysis (internal (k-fold) cross-validation).

Average performance metrics across internal (k-fold) cross-validation folds in the sensitivity analysis excluding the CASPER Plus trial. Models include age and employment with SelectKBest feature selection (k = 7) and Iterative imputation. AUROC = area under the receiver operating characteristic curve. Confidence intervals (CI) correspond to the pooled test AUROC across folds.

| Model | Test AUROC | Test Balanced Accuracy | Test Sensitivity | Test Specificity | Test AUROC CI |
| --- | --- | --- | --- | --- | --- |
| MLP | 0.581 | 0.548 | 0.345 | 0.752 | [0.465 – 0.695] |
| SVM | 0.549 | 0.524 | 0.416 | 0.631 | [0.429 – 0.665] |
| CatBoost | 0.559 | 0.536 | 0.189 | 0.883 | [0.405 – 0.654] |
| XGBoost | 0.549 | 0.508 | 0.166 | 0.85 | [0.436 – 0.670] |

### Table S10. Fold-specific model performance in the sensitivity analysis (internal (k-fold) cross-validation)

Performance metrics for machine learning models in the sensitivity analysis excluding the CASPER Plus trial. Models include age and employment with SelectKBest feature selection (k = 7) and Iterative imputation. Results are reported for each held-out study (fold) in the internal (k-fold) cross-validation procedure. AUROC = area under the receiver operating characteristic curve. Confidence intervals (CI) correspond to the test AUROC for each fold.

| RCT (Fold) | Model | Train AUROC | Test AUROC | Test AUROC CI | Test Balanced Accuracy | Test Sensitivity | Test Specificity |
| --- | --- | --- | --- | --- | --- | --- | --- |
| CADET | MLP | 0.993 | 0.556 | [0.443 - 0.677] | 0.545 | 0.375 | 0.714 |
|  | SVM | 0.869 | 0.495 | [0.376 - 0.607] | 0.501 | 0.438 | 0.564 |
|  | CatBoost | 0.98 | 0.459 | [0.361 - 0.562] | 0.416 | 0.031 | 0.802 |
|  | XGBoost | 0.997 | 0.466 | [0.363 - 0.571] | 0.432 | 0.125 | 0.738 |
| COBRA | MLP | 0.988 | 0.579 | [0.439 - 0.698] | 0.521 | 0.368 | 0.673 |
|  | SVM | 0.859 | 0.521 | [0.378 - 0.653] | 0.48 | 0.526 | 0.433 |
|  | CatBoost | 0.977 | 0.631 | [0.411 - 0.712] | 0.67 | 0.526 | 0.813 |
|  | XGBoost | 0.997 | 0.597 | [0.468 - 0.761] | 0.544 | 0.368 | 0.72 |
| Healthlines Depression | MLP | 0.997 | 0.619 | [0.494 - 0.740] | 0.569 | 0.417 | 0.721 |
|  | SVM | 0.86 | 0.662 | [0.538 - 0.791] | 0.629 | 0.583 | 0.674 |
|  | CatBoost | 0.977 | 0.638 | [0.466 - 0.711] | 0.54 | 0.208 | 0.872 |
|  | XGBoost | 0.996 | 0.595 | [0.468 - 0.724] | 0.537 | 0.167 | 0.907 |
| REEACT | MLP | 0.994 | 0.534 | [0.420 - 0.639] | 0.525 | 0.265 | 0.786 |
|  | SVM | 0.864 | 0.511 | [0.399 - 0.618] | 0.491 | 0.206 | 0.775 |
|  | CatBoost | 0.978 | 0.578 | [0.344 - 0.601] | 0.531 | 0.088 | 0.973 |
|  | XGBoost | 0.996 | 0.505 | [0.399 - 0.611] | 0.499 | 0.088 | 0.909 |
| REEACT-2 | MLP | 0.983 | 0.566 | [0.424 - 0.726] | 0.576 | 0.412 | 0.739 |
|  | SVM | 0.861 | 0.506 | [0.351 - 0.657] | 0.469 | 0.353 | 0.585 |
|  | CatBoost | 0.975 | 0.464 | [0.324 - 0.661] | 0.521 | 0.176 | 0.866 |
|  | XGBoost | 0.993 | 0.515 | [0.366 - 0.671] | 0.488 | 0.118 | 0.859 |
| WYLOW | MLP | 0.998 | 0.635 | [0.570 - 0.689] | 0.555 | 0.234 | 0.877 |
|  | SVM | 0.875 | 0.601 | [0.533 - 0.666] | 0.573 | 0.393 | 0.753 |
|  | CatBoost | 0.986 | 0.585 | [0.521 - 0.677] | 0.538 | 0.103 | 0.973 |
|  | XGBoost | 0.999 | 0.616 | [0.551 - 0.683] | 0.549 | 0.131 | 0.968 |

### Table S11. Selected features and mutual information scores across internal (k-fold) cross-validation folds (Sensitivity analysis – Iterative Imputer).

Features selected using SelectKBest (mutual information criterion; k = 7) in the sensitivity analysis excluding the CASPER Plus trial. Mutual information (MI) values are reported in parentheses. Feature selection was performed within each training fold of the internal (k-fold) cross-validation procedure. Identical feature rankings were obtained across machine learning algorithms within each fold.

| Model | RCT (Fold) | Selected Features |
| --- | --- | --- |
| MLP | CADET | PHQ_baseline (0.252), comorbid_anx_zscore (0.248), residual_symptoms (0.244), age (0.228), prev_eps (0.000), RCT_intervention (0.000), employment (0.000) |
|  | COBRA | PHQ_baseline (0.234), comorbid_anx_zscore (0.215), residual_symptoms (0.214), age (0.203), RCT_intervention (0.001), employment (0.000), prev_eps (0.000) |
|  | Healthlines Depression | PHQ_baseline (0.268), age (0.247), comorbid_anx_zscore (0.234), residual_symptoms (0.231), prev_eps (0.014), employment (0.012), RCT_intervention (0.000) |
|  | REEACT | comorbid_anx_zscore (0.246), PHQ_baseline (0.238), residual_symptoms (0.224), age (0.204), prev_eps (0.000), RCT_intervention (0.000), employment (0.000) |
|  | REEACT-2 | PHQ_baseline (0.250), residual_symptoms (0.236), age (0.211), comorbid_anx_zscore (0.197), employment (0.002), prev_eps (0.000), RCT_intervention (0.000) |
|  | WYLOW | PHQ_baseline (0.283), comorbid_anx_zscore (0.263), residual_symptoms (0.254), age (0.247), RCT_intervention (0.002), prev_eps (0.000), employment (0.000) |
| SVM | CADET | PHQ_baseline (0.252), comorbid_anx_zscore (0.248), residual_symptoms (0.244), age (0.228), prev_eps (0.000), RCT_intervention (0.000), employment (0.000) |
|  | COBRA | PHQ_baseline (0.234), comorbid_anx_zscore (0.215), residual_symptoms (0.214), age (0.203), RCT_intervention (0.001), employment (0.000), prev_eps (0.000) |
|  | Healthlines Depression | PHQ_baseline (0.268), age (0.247), comorbid_anx_zscore (0.234), residual_symptoms (0.231), prev_eps (0.014), employment (0.012), RCT_intervention (0.000) |
|  | REEACT | comorbid_anx_zscore (0.246), PHQ_baseline (0.238), residual_symptoms (0.224), age (0.204), prev_eps (0.000), RCT_intervention (0.000), employment (0.000) |
|  | REEACT-2 | PHQ_baseline (0.250), residual_symptoms (0.236), age (0.211), comorbid_anx_zscore (0.197), employment (0.002), prev_eps (0.000), RCT_intervention (0.000) |
|  | WYLOW | PHQ_baseline (0.283), comorbid_anx_zscore (0.263), residual_symptoms (0.254), age (0.247), RCT_intervention (0.002), prev_eps (0.000), employment (0.000) |
| CatBoost | CADET | PHQ_baseline (0.252), comorbid_anx_zscore (0.248), residual_symptoms (0.244), age (0.228), prev_eps (0.000), RCT_intervention (0.000), employment (0.000) |
|  | COBRA | PHQ_baseline (0.234), comorbid_anx_zscore (0.215), residual_symptoms (0.214), age (0.203), RCT_intervention (0.001), employment (0.000), prev_eps (0.000) |
|  | Healthlines Depression | PHQ_baseline (0.268), age (0.247), comorbid_anx_zscore (0.234), residual_symptoms (0.231), prev_eps (0.014), employment (0.012), RCT_intervention (0.000) |
|  | REEACT | comorbid_anx_zscore (0.246), PHQ_baseline (0.238), residual_symptoms (0.224), age (0.204), prev_eps (0.000), RCT_intervention (0.000), employment (0.000) |
|  | REEACT-2 | PHQ_baseline (0.250), residual_symptoms (0.236), age (0.211), comorbid_anx_zscore (0.197), employment (0.002), prev_eps (0.000), RCT_intervention (0.000) |
|  | WYLOW | PHQ_baseline (0.283), comorbid_anx_zscore (0.263), residual_symptoms (0.254), age (0.247), RCT_intervention (0.001), prev_eps (0.000), employment (0.000) |
| XGBoost | CADET | PHQ_baseline (0.252), comorbid_anx_zscore (0.248), residual_symptoms (0.244), age (0.228), prev_eps (0.000), RCT_intervention (0.000), employment (0.000) |
|  | COBRA | PHQ_baseline (0.234), comorbid_anx_zscore (0.215), residual_symptoms (0.214), age (0.203), RCT_intervention (0.001), employment (0.000), prev_eps (0.000) |
|  | Healthlines Depression | PHQ_baseline (0.268), age (0.247), comorbid_anx_zscore (0.234), residual_symptoms (0.231), prev_eps (0.014), employment (0.012), RCT_intervention (0.000) |
|  | REEACT | comorbid_anx_zscore (0.246), PHQ_baseline (0.238), residual_symptoms (0.224), age (0.204), prev_eps (0.000), RCT_intervention (0.000), employment (0.000) |
|  | REEACT-2 | PHQ_baseline (0.250), residual_symptoms (0.236), age (0.211), comorbid_anx_zscore (0.197), employment (0.002), prev_eps (0.000), RCT_intervention (0.000) |
|  | WYLOW | PHQ_baseline (0.283), comorbid_anx_zscore (0.263), residual_symptoms (0.254), age (0.247), RCT_intervention (0.001), prev_eps (0.000), employment (0.000) |

### Table S12. Model performance using GAIN imputation with stratified train–validation–test split.

Performance metrics for machine learning models trained on GAIN-imputed data using a stratified 70/15/15 train–validation–test split. AUROC = area under the receiver operating characteristic curve. Confidence intervals (CI) correspond to AUROC estimates within each dataset split. Balanced accuracy, sensitivity, and specificity are reported for each split.

| Model | Dataset | AUROC | AUROC CI | Balanced Accuracy | Sensitivity | Specifity |
| --- | --- | --- | --- | --- | --- | --- |
| MLP | Training | 0.999 | [0.998 - 1.000] | 0.986 | 0.993 | 0.980 |
|  | Validation | 0.505 | [0.399 - 0.612] | 0.507 | 0.256 | 0.757 |
|  | Testing | 0.51 | [0.401 - 0.615] | 0.551 | 0.359 | 0.743 |
| SVM | Training | 0.895 | [0.877 - 0.912] | 0.82 | 0.892 | 0.748 |
|  | Validation | 0.541 | [0.431 - 0.65] | 0.521 | 0.359 | 0.682 |
|  | Testing | 0.536 | [0.429 - 0.644] | 0.516 | 0.41 | 0.622 |
| CatBoost | Training | 1 | [0.999 - 1.000] | 0.988 | 0.977 | 0.999 |
|  | Validation | 0.563 | [0.488 - 0.664] | 0.584 | 0.256 | 0.912 |
|  | Testing | 0.575 | [0.427 - 0.684] | 0.52 | 0.154 | 0.885 |
| XGBoost | Training | 0.999 | [0.998 - 1.000] | 0.977 | 0.962 | 0.993 |
|  | Validation | 0.594 | [0.48 - 0.699] | 0.599 | 0.333 | 0.865 |
|  | Testing | 0.523 | [0.416 - 0.632] | 0.517 | 0.128 | 0.905 |
