## Supplementary material for "Machine learning does not outperform logistic regression in predicting relapse of depression in individual participant data: a comparative prognostic modelling study": Graphical Abstract

### Background:

- Relapse is common, but individual risk is hard to predict.
- Better prediction would enable targeted relapse prevention.
- Regression models underperform; ML may help, but it’s uncertain.

### Objective:

Compare ML vs multilevel logistic regression for relapse prediction.

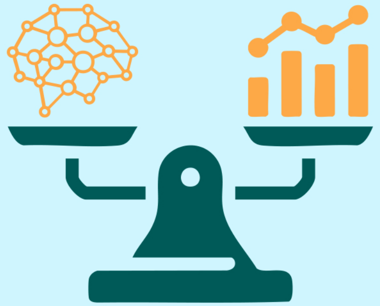

### Methods:

- Setup: Protocol on OSF; analysis in Python 3.10; reported with TRIPOD+AI
- Models: XGBoost, CatBoost, SVM, MLP
- reproducibility (Docker + Model Card)

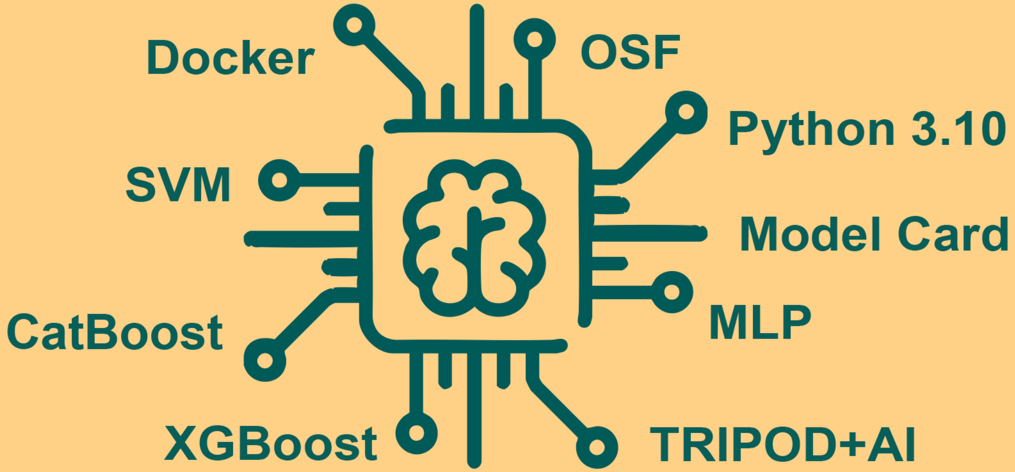


### Data PREDICTR:

7 UK primary care studies; n=1244

### Predictors:

Residual depressive symptoms

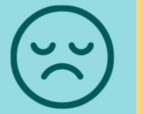

Previous episodes

Comorbid anxiety

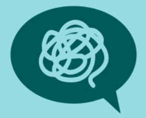

Baseline depression symptoms

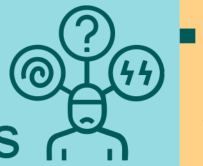

RCT intervention

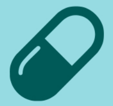

- (+ age and employment in secondary; sensitivity excluding CASPER Plus study)

### Results

- **Overall performance was low across models (mean AUROC 0.501–0.609).**

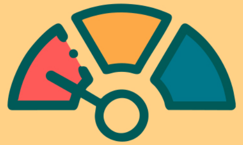

- **Key predictors: baseline depression severity, residual symptoms, and comorbid anxiety.**

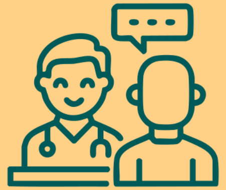

### Clinical implication

1- Relapse prediction is still Challenging.
2- Focus onsymptom monitoring or targeted prevention for patients with risk factors.

### Conclusion

1. ML didn’t beat multilevel logistic regression.
2. With these data and predictors, clinical-level performance is unlikely.
